# Joint fine-mapping of single-cell eQTLs resolves disease-relevant regulatory sharing

**DOI:** 10.64898/2026.12.18.26370917

**Authors:** Xinyue Rui, Zixuan Eleanor Zhang, Zeyun Lu, Yifei Dai, Nicholas Mancuso, Steven Gazal

## Abstract

Regulatory effects are often shared across cell types, but identifying disease-relevant regulatory variants and the cellular contexts in which they act remains challenging. Here, we present single-cell Fine-Mapping (scFM), which jointly fine-maps expression quantitative trait loci (eQTLs) across cell types while learning effect-specific covariance structures and inferring active cell types. In simulations, scFM achieved comparable or improved fine-mapping resolution and power to identify active cell types relative to existing methods. Across nine OneK1K immune cell types, scFM identified 49% and 7% more regulatory effects across individual cell types than SuSiE and mvSuSiE, respectively, with 33% more associations replicating in FinnGen than SuSiE and comparable numbers to mvSuSiE. scFM also achieved 4.3-fold and 1.7-fold greater heritability enrichment for blood-related traits and immune-mediated diseases relative to these methods. Partially shared and cell-type-specific effects exhibited substantially greater heritability enrichment (31.7-fold and 34.8-fold, respectively) than fully shared effects (*P* ≤ 6.4 x 10^-5^), with scFM’s partially shared effects providing additional heritability information beyond mvSuSiE (*P* = 1.3 x 10^-5^). At a psoriasis susceptibility locus, we illustrate the benefits of joint fine-mapping for interpreting a regulatory variant targeting *PTPN2*. Overall, scFM provides a framework for resolving the cellular architecture of disease-associated regulatory variation.

## Introduction

Population-scale single-cell RNA sequencing (scRNA-seq) studies increasingly enable the mapping of expression quantitative trait loci (eQTLs) across multiple cell types within the same individuals ^1–12^. These studies provide unprecedented opportunities to characterize the cellular contexts in which genetic variants regulate gene expression and contribute to human traits and diseases. However, interpreting these associations requires identifying not only the causal regulatory variants and their target genes, but also the cell types in which individual regulatory effects act. Statistical fine-mapping aims to distinguish candidate causal variants from correlated variants in linkage disequilibrium, but evaluating cell types independently often suffers from limited power, particularly in less abundant cell populations.

Jointly fine-mapping eQTLs across cell types can overcome this limitation by leveraging shared regulatory effects ^13^. Recent studies have demonstrated extensive sharing of regulatory effects across related cell types ^6,7,14,15^ and highlighted the importance of cell-type-dependent genetic regulation for complex-trait heritability (*h*^2^) ^14^. In particular, Chen et al. ^14^ demonstrated *h*^2^ enrichment in genomic regions surrounding genes exhibiting cell-type-dependent genetic regulation. However, independent regulatory variants targeting the same gene may exhibit distinct sharing patterns. Characterizing regulatory sharing at the level of individual causal effects is therefore important both for improving fine-mapping power and for identifying the molecular and cellular contexts through which genetic variants contribute to complex traits.

Existing fine-mapping methods address different aspects of this problem. SuSiE ^16^ fine-maps each cell type independently and therefore cannot borrow information across cell types. Multivariate approaches such as CAFEH ^17^ and mvSuSiE ^18^ leverage shared genetic effects across phenotypes to improve causal-variant localization, while CASE ^13^ extends this approach specifically to single-cell eQTLs using summary statistics. Although these approaches leverage information across cellular contexts, identifying the cell types in which individual regulatory effects are active remains challenging. For example, mvSuSiE identifies active cell types using the local false sign rate of estimated effects ^19^, a measure of statistical confidence in effect direction rather than the relative contribution of each cell type to a shared regulatory effect. Consequently, causal-variant localization and active-cell-type inference represent distinct statistical objectives. Addressing both objectives efficiently is increasingly important as population-scale single-cell studies expand in sample size, cellular resolution, and molecular modalities^6,8,9^.

Here, we present single-cell Fine-Mapping (scFM), a computationally efficient framework that jointly fine-maps molecular QTLs across cell types while learning effect-specific covariance structures and inferring active cell types. Across simulations encompassing fully shared, partially shared, and cell-type-specific regulatory effects, scFM achieved high causal-variant fine-mapping resolution and consistently high power to identify active cell types. Applying scFM to nine immune cell types from the OneK1K cohort ^4^, we characterized the cellular architecture of individual regulatory effects and found that most effects were partially shared across related cell types. Compared with existing fine-mapping methods, scFM concentrated posterior probability on variants with greater enrichment in functional genomic annotations and complex-trait *h*^2^. Replication analyses in FinnGen supported the benefits of joint fine-mapping, while conditional heritability analyses demonstrated the additional disease-relevant information provided by scFM’s characterization of partially shared regulatory effects. Finally, we illustrate how joint fine-mapping improves the prioritization and cellular interpretation of a psoriasis-associated regulatory variant. Together, these results demonstrate the importance of modeling effect-specific regulatory sharing for interpreting the molecular and cellular mechanisms underlying complex traits.

## Results

### Overview of scFM

Understanding the cellular mechanisms of genetic regulation requires addressing three complementary questions: which regulatory variants are causal, in which cell types do they act, and how their effects vary across cellular contexts. To address these questions, we developed scFM, a statistical framework that jointly fine-maps eQTLs across cell types while inferring the cellular architecture of each causal effect.

For each gene, scFM jointly models pseudobulk gene expression across cell types using individual-level genotype data (**Fig. 1A**). Building on the multivariate Sum of Single Effects framework (mvSuSiE ^18^), the genetic component of gene expression is represented as the sum of multiple single effects, each corresponding to one candidate causal variant with a vector of effect sizes across cell types. The relationships among these cell-type-specific effects are modeled through an effect covariance matrix, allowing information to be shared across related cell types to increase power in less abundant cell populations while accommodating differences in effect magnitude and direction. scFM additionally models residual covariance across cell types to account for correlated non-genetic variation within individuals.

**Fig. 1.**
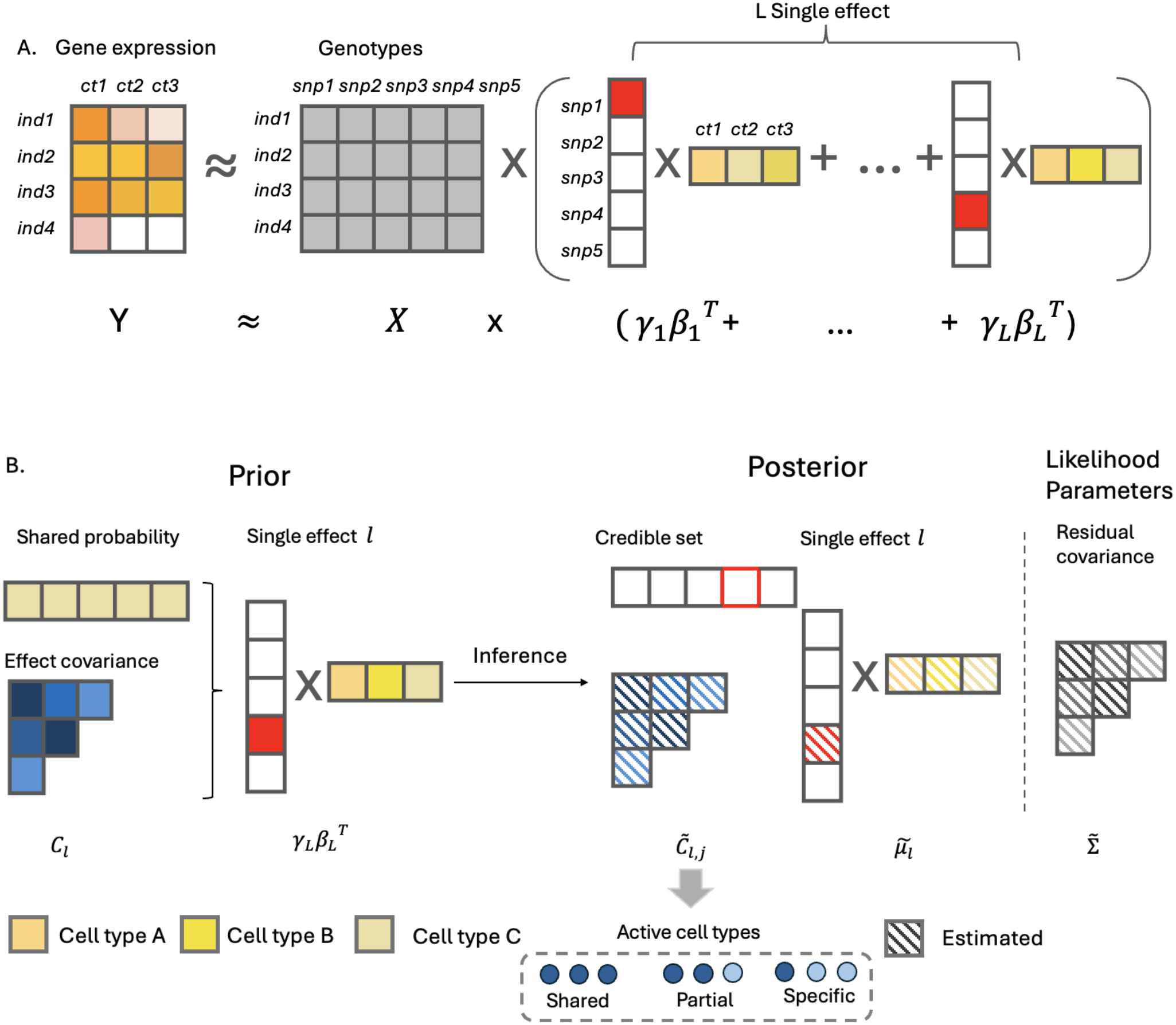
Overview of the scFM model and inference procedure. **(A)** scFM jointly models gene expression across cell types using individual-level genotype data. Genetic effects are modeled as a sum of single effects, with an effect covariance matrix capturing sharing across cell types while allowing effect sizes and directions to differ. **(B)** scFM uses variational inference to jointly fine-map causal variants and estimate their effects across cell types. For each effect, scFM learns an effect-specific covariance structure and uses it to identify active cell types. Outputs include posterior inclusion probabilities (PIPs), credible sets (CSs), cell-type-specific effect sizes, effect-specific covariance, and active cell types.

scFM uses variational inference to jointly estimate model parameters, causal-effect posterior distributions, and the cell types in which each causal effect is active (**Fig. 1B**). Here, an active cell type is one that contributes substantially to the regulatory effect, without implying that the effect is exactly zero in other cell types. Like mvSuSiE, scFM models cross-cell-type sharing through a prior covariance of effect sizes, but differs in two ways. First, scFM learns an effect-specific covariance matrix during fine-mapping, allowing causal effects within the same gene to exhibit distinct sharing architectures. Second, scFM differs in how it identifies active cell types: whereas mvSuSiE uses the local false sign rate (lfsr) ^19^ of the estimated effect in each cell type, scFM infers active cell types from the learned effect-specific covariance structure by quantifying the relative contribution of each cell type. This enables effects to be classified as broadly shared (i.e., active in all cell types where the gene is expressed), cell-type-specific (i.e., active in a single cell type), or partially shared. For each gene, scFM outputs posterior inclusion probabilities (PIPs) and credible sets (CSs) for candidate causal variants, cell-type-specific effect sizes, cross-cell-type sharing patterns, and active cell types. scFM also estimates the residual covariance across cell types. scFM is implemented in JAX and supports GPU and TPU acceleration for large-scale analyses.

A detailed description of the model and inference procedure is provided in **Methods** and **Supplementary Note 1**. We have released scFM as open-source software and make all fine-mapping results from the OneK1K analysis publicly available (see **Code** and **Data Availability**).

### scFM achieves high fine-mapping resolution and power to identify active cell types in simulations

We evaluated scFM across regulatory architectures ranging from the null model to fully shared, partially shared, and cell-type-specific effects, and benchmarked its performance against SuSiE ^16^ (run independently in each cell type), CAFEH ^17^, mvSuSiE ^18^, and CASE ^13^. Because scFM, mvSuSiE, and CAFEH provide joint PIPs and CSs across cell types, whereas SuSiE and CASE provide cell-type-specific PIPs and CSs, we used the maximum PIP across cell types for the latter and retained distinct CSs across cell types for CS-based metrics. Further details on methods are provided in **Methods** and **Table S1**.

We first evaluated false-positive discovery under the null using the genotype and expression structure of the OneK1K data across 2,479 genes and nine cell types (see **Methods**). We permuted genotypes across individuals to remove genotype-expression associations while preserving the cross-cell-type expression structure. scFM, SuSiE, CAFEH, and mvSuSiE showed low false-positive rates (0.8%, 1.0%, 4.0%, and 1.7%, respectively), defined as the proportion of genes with at least one CS (**Fig. S1**). In contrast, CASE identified at least one CS for 27.5% of genes and inferred an average of 0.87 CSs per gene, indicating elevated false-positive discovery under the null.

We next evaluated performance in simulations containing causal effects. As a baseline, we simulated *L* = 2 causal eQTLs across *K* = 9 cell types, with a sample size of *N* = 600, per-cell-type *h*^2^ = 0.05, cross-cell-type effect correlation of ρ_g_ = 0.8, and residual correlation of ρ_e_ = 0.4. We considered different patterns of causal-effect sharing across cell types and independently varied *K*, *L*, *N*, *h*^2^, ρ_g_, and ρ_e_ around this baseline configuration. Causal-variant fine-mapping was assessed using mean PIP at causal variants, CS size, CS coverage (the proportion of causal variants contained within a CS), and CS false discovery rate (FDR) (the proportion of CSs not containing a simulated causal SNP). Cellular-context inference was assessed using active-cell-type power and FDR, defined as the proportion of truly active cell types identified and the proportion of inferred active cell types that were incorrect, respectively. We also compared runtime per gene. To separate fine-mapping performance from estimation of the number of causal signals, we fixed the maximum number of CSs to the simulated *L* for all methods except CASE, which does not allow *L* to be specified and instead estimates the number of signals. Further details on simulations are provided in **Methods** and **Table S2**.

We first considered a fully shared architecture in which both causal eQTLs were active in all cell types and varied *K* from 5 to 13 (**Fig. 2A**). For causal-variant fine-mapping, scFM achieved the highest PIP at causal variants and CS coverage, while maintaining small CSs (2.1-2.5 variants for *K* ≥ 7) and well-controlled CS FDR (0.04-0.07); fine-mapping performance generally improved as more cell types were jointly modeled (**Fig. 2B** and **Table S3**). scFM PIPs were also well calibrated, such that variants with a given PIP were causal at approximately the corresponding frequency (**Fig. S2**). mvSuSiE showed similar fine-mapping performance and PIP calibration, consistent with the closely related multivariate fine-mapping models underlying the two methods. In contrast, CAFEH showed consistently elevated CS FDR (0.13-0.23) and poorly calibrated PIPs, while CASE CS FDR increased with the number of cell types, reaching 0.13 at *K* = 13. SuSiE had substantially lower PIP at causal variants and CS coverage, highlighting the benefit of jointly modeling effects across cell types. For active-cell-type inference, scFM maintained near-complete power across the number of cell types considered (≥0.96), substantially higher than mvSuSiE (0.83-0.90); this contrast is consistent with the different approaches used by the two methods to infer active cell types, despite their similar causal-variant fine-mapping performance. Active-cell-type FDR was not evaluated because all cell types were active by design. Computationally, CASE was the most intensive method, requiring 20-37 times the runtime of the other methods and increasing with the number of cell types, reflecting its MCMC-based inference (**Fig. S3**). scFM had runtime comparable to mvSuSiE, although higher than SuSiE and CAFEH. All conclusions were robust when fixing *K* = 9 and varying the other model parameters (i.e., *L*, *N*, per-cell-type *h*^2^, ρ_g_, and ρ_e_) (**Fig. S4-S8**). The advantages of joint modeling were most pronounced in information-limited settings; for example, at per-cell-type *h^2^* = 0.01, scFM achieved CS coverage of 0.23 compared with 0.18 for mvSuSiE and 0.02 for SuSiE. Fine-mapping performance was also largely insensitive to the maximum number of causal effects specified for scFM, mvSuSiE, CAFEH, and SuSiE (**Fig. S9**).

**Fig. 2:**
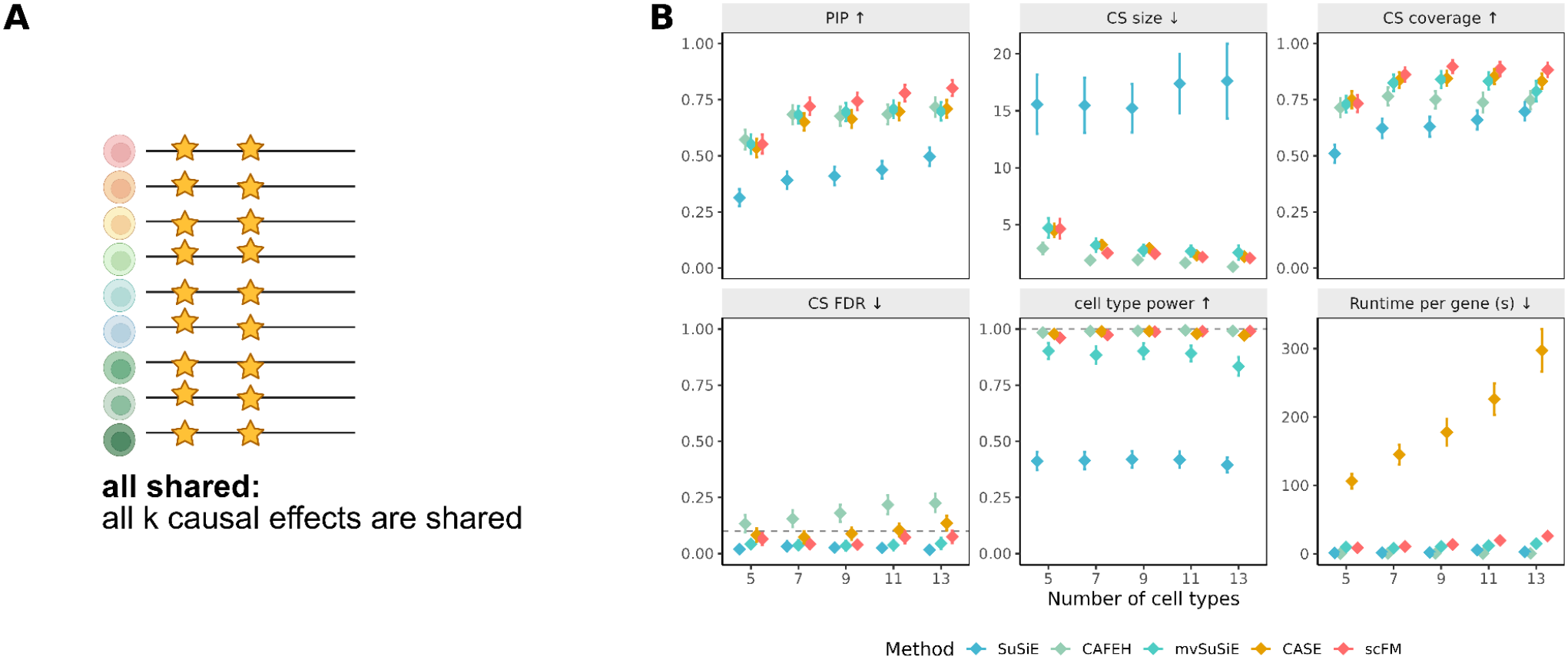
scFM improves fine-mapping of regulatory effects shared across cell types in simulations. **(A)** Baseline simulation with *L* = 2 causal eQTLs shared across all *K* = 9 cell types. **(B)** Performance of SuSiE, CAFEH, mvSuSiE, CASE, and scFM across increasing numbers of cell types, assessed by causal-variant PIP, CS size, CS coverage, CS FDR, active-cell-type power, and runtime. Error bars indicate 95% confidence intervals. Upward and downward arrows indicate the direction of better performance. Numerical results are reported in **Table S3**.

We next considered a scenario in which *L* = 2 causal eQTL effects were partially shared across cell types, varying the number of active cell types *c* from three to seven out of *K* = 9 cell types, allowing us to evaluate active-cell-type FDR (**Fig. 3A**). scFM and mvSuSiE again outperformed the other methods for causal-variant fine-mapping, while scFM additionally achieved near-complete active-cell-type power across degrees of partial sharing (≥0.99 vs. 0.96-0.98 for mvSuSiE; **Fig. 3B**, **Fig. S10** and **Table S9**). scFM active-cell-type FDR was modest (0.10) when effects were restricted to three cell types and decreased to near zero as sharing increased. Thus, scFM preserved the causal-variant fine-mapping performance of mvSuSiE while achieving greater power to identify the cellular contexts in which partially shared effects act.

**Fig. 3:**
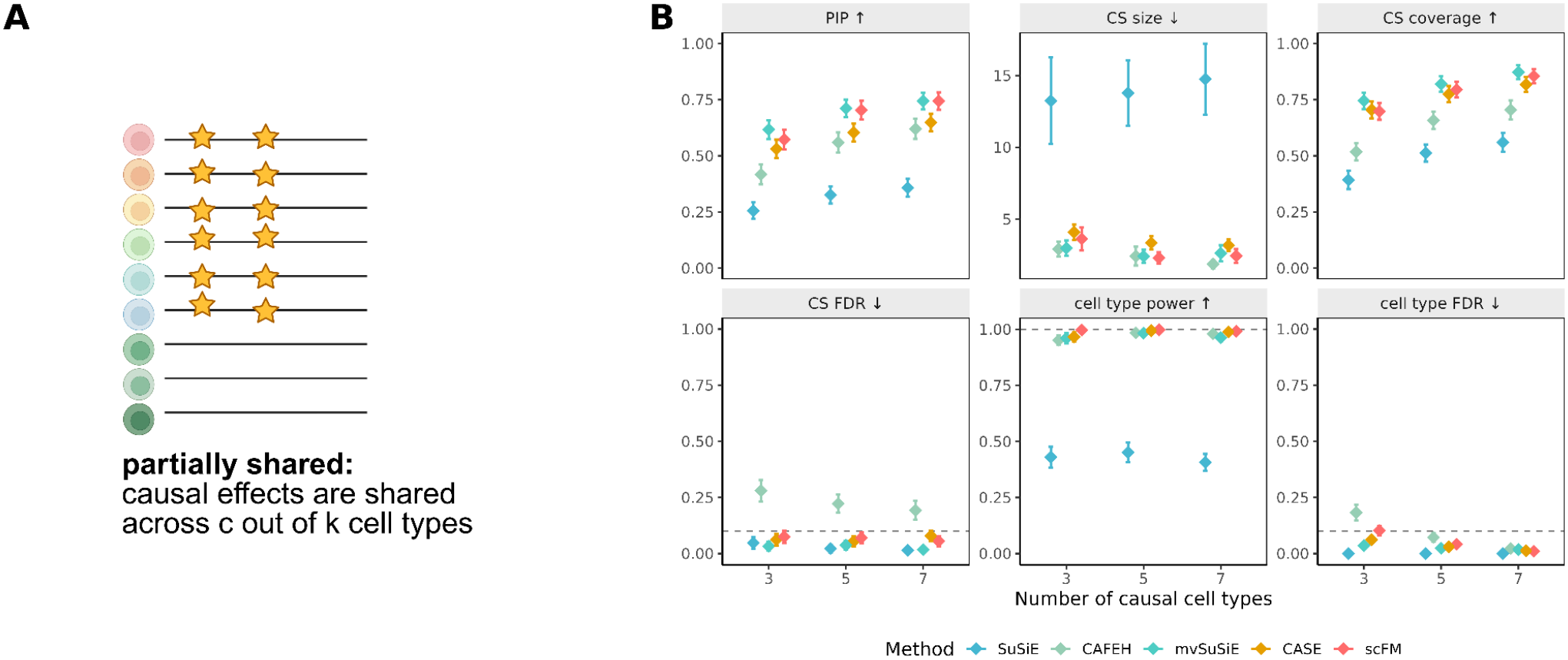
scFM achieves high power to identify causal variants and active cell types under partial sharing in simulations. **(A)** Simulation with *L* = 2 causal eQTLs shared across *c* cell types out of *K* = 9 cell types. **(B)** Performance of SuSiE, CAFEH, mvSuSiE, CASE, and scFM across increasing numbers of active cell types, assessed by causal-variant PIP, CS size, CS coverage, CS FDR, and active-cell-type power and FDR. Error bars indicate 95% confidence intervals. Upward and downward arrows indicate the direction of better performance. Numerical results are reported in **Table S9**.

We further evaluated architectures in which different causal effects within the same locus followed distinct sharing patterns (**Fig. S11-S12**). We considered combinations of shared and cell-type-specific effects, varying both the number and magnitude of cell-type-specific effects. Across these scenarios, scFM maintained high PIPs and CS coverage for shared effects while recovering cell-type-specific effects, with low CS FDR and small CSs. As expected, fine-mapping of cell-type-specific effects improved with increasing effect size, while performance for shared effects remained largely unchanged. These results demonstrate that scFM remains robust when causal effects with distinct sharing architectures coexist within the same locus.

Together, these simulations show that scFM combines well-calibrated causal-variant fine-mapping with high power to identify active cell types, enabling both localization of candidate causal regulatory variants and interpretation of their cellular contexts.

### scFM improves cell-type resolution and functional prioritization of eQTLs

We applied scFM to fine-map cis-eQTLs across nine cell types and 9,644 genes expressed in at least two cell types in the OneK1K cohort ^4^ (**Fig. 4**; see **Methods**). We defined an eGene as a gene with at least one CS passing purity and likelihood-ratio filters. For comparison, we applied SuSiE to quantify the benefits of jointly fine-mapping across cell types and mvSuSiE to assess the additional benefits of scFM’s effect-specific covariance learning and active-cell-type inference beyond multivariate fine-mapping. Based on their elevated CS FDR and false-positive rates in simulations, CAFEH and CASE results were excluded from the main analyses but are presented in supplementary analyses. We have made all OneK1K fine-mapping results from scFM, SuSiE, and mvSuSiE publicly available (see **Data Availability**).

**Fig. 4:**
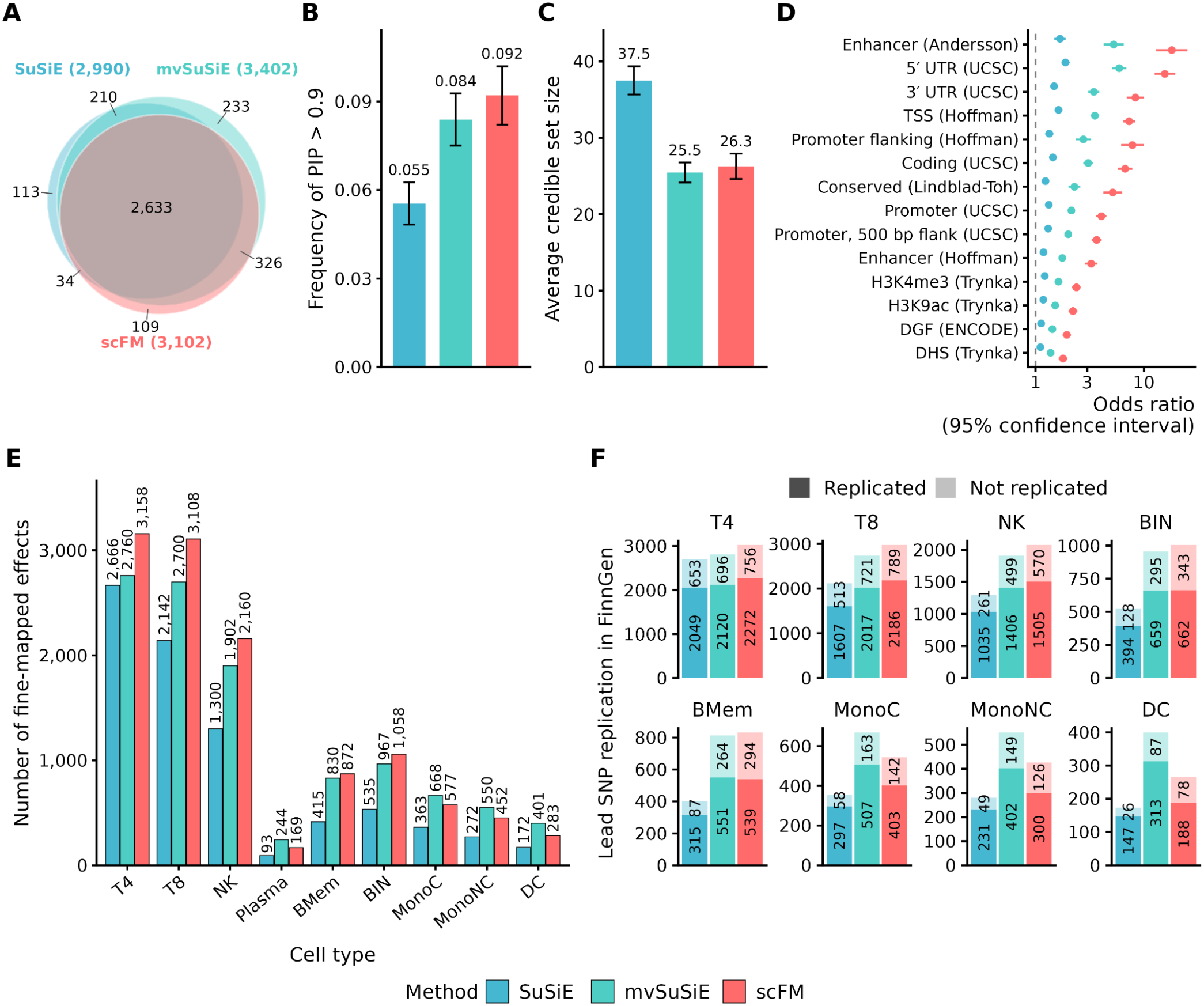
scFM improves cell-type resolution and functional prioritization of eQTLs in OneK1K. **(A)** Overlap of eGenes identified by SuSiE, mvSuSiE, and scFM across nine immune cell types. **(B)** Proportion of variants with high PIP (> 0.9) for each method. **(C)** Average CS size for each method. **(D)** Functional enrichment of fine-mapped variants across genomic annotations, quantified by odds ratios (ORs) comparing PIPs of variants within versus outside each annotation. Numerical results are reported in **Table S15**. Error bars indicate 95% confidence intervals. **(E)** Number of CS-cell-type pairs identified by each method across the nine cell types. **(F)** Number of CS-cell-type pairs tested for replication in FinnGen across eight immune cell types. Dark and light shades indicate pairs for which the lead variant replicated and did not replicate, respectively, in the corresponding cell type. T4, CD4^+^ T cells; T8, CD8⁺ T cells; NK, natural killer cells; Plasma, plasma cells; BMem, memory B cells; BIN, naive B cells; MonoC, classical monocytes; MonoNC, non-classical monocytes; DC, dendritic cells.

scFM identified 3,102 eGenes (32.2% of genes tested), comparable to mvSuSiE (3,402) and more than SuSiE (2,990; **Fig. 4A**). Most eGenes were shared across methods, with 2,633 identified by all three approaches. scFM and mvSuSiE showed similar fine-mapping characteristics: the proportion of high-confidence variants (PIP > 0.9) was 0.092 and 0.084, respectively, compared with 0.055 for SuSiE (**Fig. 4B**), while average CS sizes were 26.3 and 25.5 variants compared with 37.5 for SuSiE (**Fig. 4C**). scFM inferred fewer independent signals per eGene than mvSuSiE, with 83.4% versus 73.4% of eGenes containing a single CS and 3.0% versus 7.1% containing ≥3 CSs (**Fig. S13**). Thus, joint fine-mapping largely recovered the same eGenes as independent fine-mapping, suggesting that its benefits extend beyond additional eGene discovery to improved identification of cellular contexts and functional prioritization of causal variants.

To evaluate the functional relevance of variants prioritized by each method, we examined PIPs for variants within versus outside functional genomic annotations among the 2,633 eGenes identified by all three methods. Although scFM and mvSuSiE showed similar overall fine-mapping characteristics, scFM assigned relatively greater PIP to functionally annotated variants, as reflected by consistently higher odds ratios for functional genomic annotations (**Fig. 4D** and **Table S15**). scFM showed the strongest odds ratios (ORs) for all 14 annotations, including active enhancers (OR = 18.1), 5′ UTRs (OR = 15.6), promoter-flanking regions (OR = 7.8), transcription start sites (TSS; OR = 7.3), and coding sequence (OR = 6.7), with ORs on average 3.4-fold greater than those of mvSuSiE. This difference coincided with lower average PIPs across common variants for scFM than mvSuSiE (6.37 x 10^-4^ vs. 1.54 x 10^-3^), suggesting that differences in the allocation of low PIP may contribute to the observed enrichment. SuSiE showed substantially weaker ORs across annotations (1.06-1.89). Fine-mapped variants were also strongly concentrated around TSS (**Fig. S14**).

Having characterized the ability of scFM to prioritize candidate causal regulatory variants, we next evaluated its ability to identify the cellular contexts in which these effects act. Across the nine immune cell types, scFM identified 11,837 CS-cell-type pairs, representing a 48.7% increase over SuSiE (7,958) and a 7.4% increase over mvSuSiE (11,022; **Fig. 4E**). Relative to SuSiE, these gains were observed across all nine cell types and were generally more pronounced in less abundant populations. The largest absolute gains were observed in CD8^+^ T cells (3,108 vs. 2,142; 45% increase) and natural killer (NK) cells (2,160 vs. 1,300; 66% increase), whereas the largest relative gains were observed in naive B cells (82% increase), memory B cells (110% increase), and plasma cells (82% increase). The gains relative to mvSuSiE were more heterogeneous across cell types: scFM identified more regulatory effects in T, NK, and B cells, but fewer in monocytes, dendritic cells, and plasma cells. CAFEH and CASE identified substantially more regulatory effects than the other methods (**Figs. S15-S16**); however, these additional discoveries should be interpreted cautiously given the elevated false discovery rates observed in simulations.

Given the differences in the number of CS-cell-type pairs identified across methods, we next assessed their reproducibility using independent single-cell eQTL data from FinnGen^8^. Across the eight OneK1K cell types with corresponding populations in FinnGen, scFM showed a slightly lower overall replication rate than mvSuSiE and SuSiE (72.2 ± 0.7%, 73.5 ± 0.7%, and 77.4 ± 0.7%, respectively), but identified a greater number of replicated associations (8,055 versus 7,975 and 6,075, respectively; **Fig. 4F**). Thus, scFM replicated 32.6% more effects than SuSiE and a comparable number to mvSuSiE (8,055 versus 7,975; 1.0% more), at a slightly lower replication rate, potentially reflecting the power-FDR trade-off observed in simulations.

Together, these analyses demonstrate the benefits of joint fine-mapping for causal-variant prioritization and the discovery of reproducible regulatory associations, with scFM additionally prioritizing variants with stronger functional genomic support.

### scFM resolves the cellular architecture of individual regulatory effects

Beyond localizing causal regulatory variants, scFM characterizes the cellular architecture of individual regulatory effects through two complementary features: effect-specific covariance matrices that capture sharing while accommodating differences in effect magnitude and direction across cell types, and active-cell-type inference that identifies the cellular contexts in which each effect acts. We leveraged these features to characterize the architecture of regulatory sharing across immune cell types.

We first examined pairwise sharing by averaging the inferred covariance matrices across CSs within each gene, then across genes in which both cell types were expressed, and converting the resulting matrix to a correlation matrix (see **Methods**). The resulting sharing matrix showed a clear lineage structure, with greater sharing within sub-lymphoid, B-cell, and myeloid populations than across these major immune-cell groups (mean within-group versus between-group sharing = 0.84 versus 0.65; *P* = 0.0036; **Fig. 5A-B**). The strongest sharing was observed between closely related cell types, including CD4^+^ and CD8^+^ T cells (0.94), memory and naive B cells (0.94), and classical monocytes and dendritic cells (0.90). We observed a similar lineage structure when examining the proportion of shared regulatory effects with opposite effect directions across cell types (**Fig. S17**). Directional discordance was rare between closely related cell types (0-4%), but more frequent between lymphoid and myeloid populations (5-14%). Plasma cells exhibited particularly high directional discordance with other cell types (9-19%), most notably with T and NK cells. Thus, scFM captures the lineage-dependent architecture of regulatory-effect sharing, both in terms of effect-size correlations and consistency of effect directions.

**Fig. 5:**
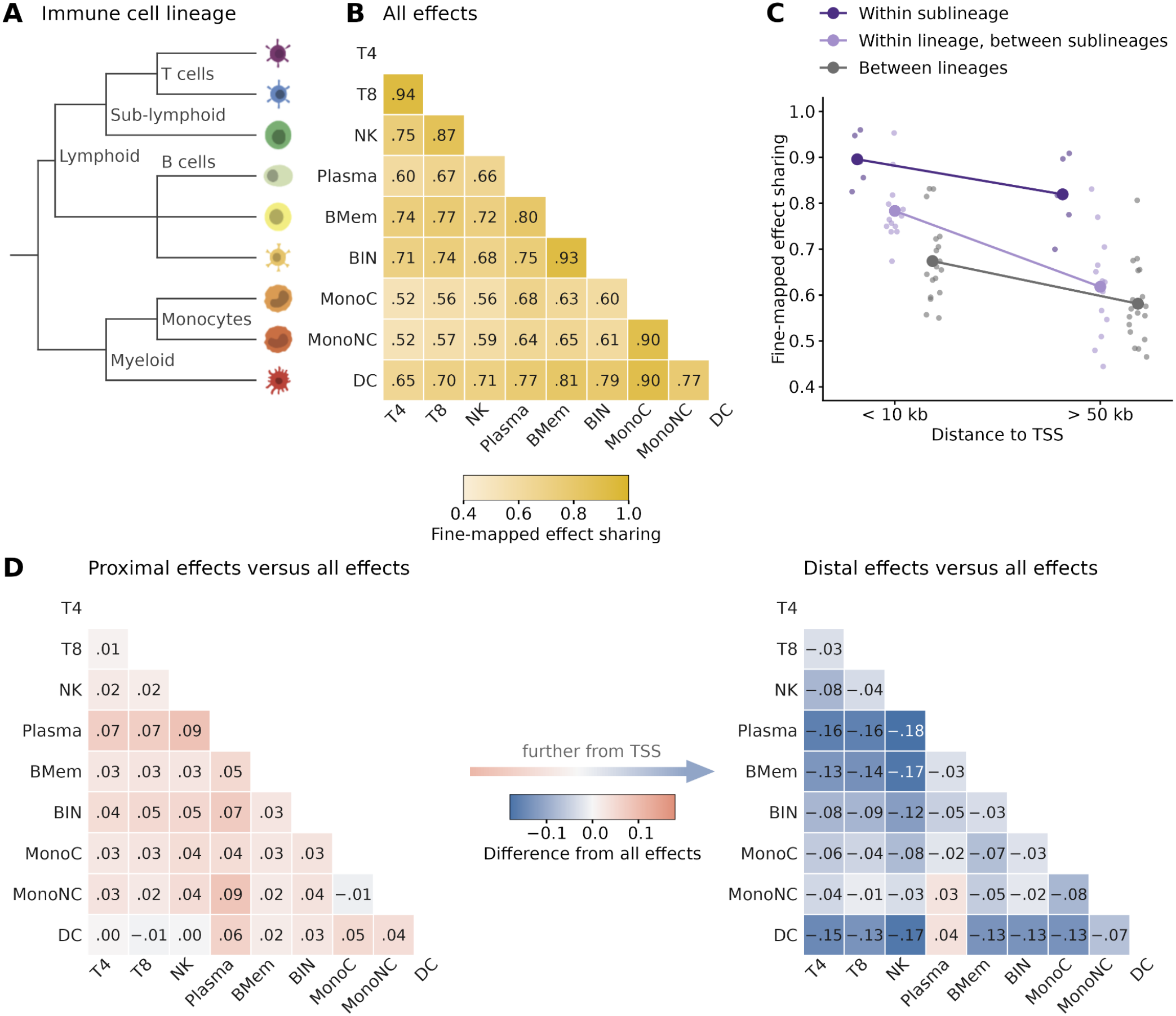
scFM reveals lineage- and distance-dependent sharing of regulatory effects across immune cell types. (**A**) Immune cell lineage. (**B**) Pairwise correlations of fine-mapped eQTL effects estimated by scFM. (**C**) Pairwise effect sharing for promoter-proximal (within 10 kb of the transcription start site (TSS)) and distal (more than 50 kb from the TSS) regulatory effects, stratified by lineage relationships. Small points represent individual cell-type pairs, and large points represent group means. Numerical results are reported in **Table S16**. (**D**) Differences in pairwise effect sharing between promoter-proximal (left) or distal (right) effects and all fine-mapped effects. Positive and negative values indicate increased and decreased sharing, respectively. Cell type icons from ref. ^4^.

We next investigated whether effect sharing varied with regulatory distance. Effect sharing decreased with increasing distance from the TSS, a pattern observed across cell-type pairs within sublineages, between sublineages within the same major lineage, and between lymphoid and myeloid lineages (**Fig. 5C** and **Table S16**). Promoter-proximal effects (within 10 kb of the TSS) generally showed greater sharing than the overall set of effects, with increases of approximately up to 0.09 in pairwise correlations (**Fig. 5D**). In contrast, distal effects (more than 50 kb from the TSS) showed reduced sharing, with decreases reaching 0.18 for some cell-type pairs. Notably, plasma cells exhibited particularly pronounced distance-dependent differences in regulatory-effect sharing, with increased sharing of promoter-proximal effects and reduced sharing of distal effects, especially with T and NK cells, consistent with changes in chromatin accessibility at distal regulatory elements during plasma-cell differentiation ^20,21^.

Having characterized pairwise sharing of regulatory effects between cell types, we next leveraged scFM’s active-cell-type inference to investigate how individual causal effects are shared across all nine cell types. Of 3,742 fine-mapped effects, 2,818 (75.3%) were active in multiple but not all cell types in which the corresponding gene was expressed, whereas 640 (17.1%) were fully shared and 284 (7.6%) were restricted to a single cell type (**Fig. 6A**). Thus, most causal regulatory effects were neither universally shared nor cell-type-specific, but instead exhibited intermediate patterns of sharing. Compared with mvSuSiE, scFM inferred a regulatory architecture more dominated by partial sharing, with a twofold higher ratio of partially to fully shared effects (4.4 versus 2.1; **Fig. S18**).

**Fig. 6:**
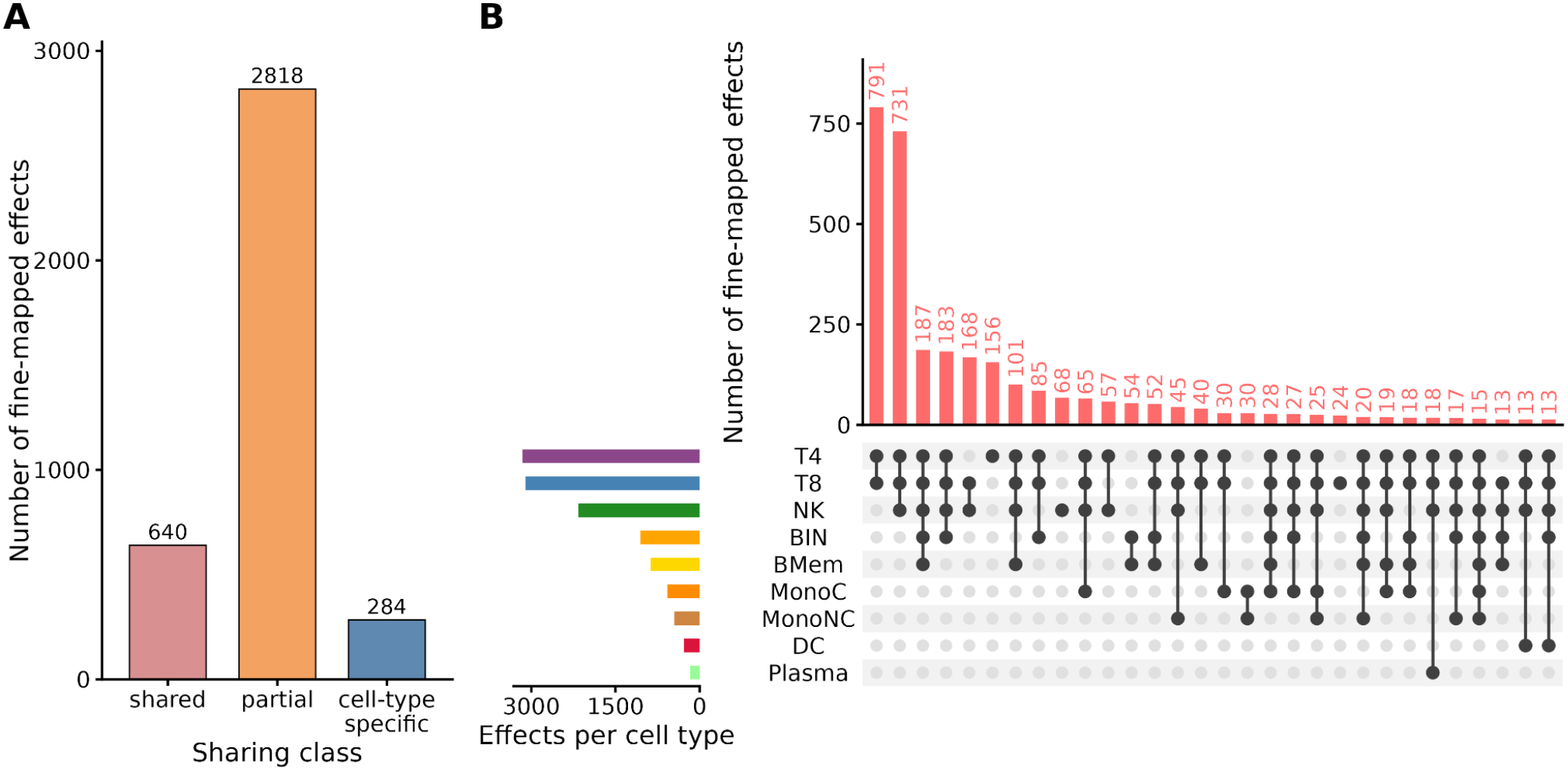
scFM’s active-cell-type inference reveals that most individual causal effects are partially shared across multiple cell types. **(A)** Number of fine-mapped causal effects classified as fully shared (active in all cell types tested for the corresponding gene), partially shared, or cell-type-specific (active in a single cell type). **(B)** UpSet plot showing the number of fine-mapped causal effects shared across different combinations of active cell types. Horizontal bars indicate the total number of effects active in each cell type, while vertical bars indicate the number of effects associated with each combination of cell types, represented by connected dots (Top 30).

We next examined which combinations of cell types shared individual causal effects (**Fig. 6B**). The most frequent sharing patterns involved CD4^+^ and CD8^+^ T cells (791 effects) and CD4^+^ and CD8^+^ T cells together with NK cells (731 effects), indicating extensive sharing within the sub-lymphoid lineage. Additional recurrent patterns were observed within B-cell and myeloid populations, whereas effects spanning more distantly related cell types were less frequent. Together, these results indicate that partial sharing is structured according to immune-cell relationships. In contrast, independent fine-mapping with SuSiE suggested a more cell-type-specific regulatory architecture, whereas mvSuSiE identified more broadly shared effects than scFM, including effects active across all nine cell types (**Fig. S19**). These differences illustrate how covariance modeling and active-cell-type inference can influence the inferred cellular architecture of cis-regulation. Cell-type-specific effects represented a relatively small fraction of effects fine-mapped by scFM (**Fig. S20**). The number of cell-type-specific effects varied substantially across cell types and was generally higher in more abundant populations, suggesting that their discovery remains strongly influenced by statistical power. We therefore interpret differences in the absolute number of cell-type-specific effects across cell types cautiously. Finally, we compared functional annotation enrichment across sharing classes (**Fig. S21**). Broadly shared effects tended to show stronger enrichment in promoter-associated annotations, whereas cell-type-specific effects showed suggestively greater enrichment in enhancer annotations, although these differences were not statistically significant.

Finally, we investigated whether independent causal effects targeting the same gene act in similar cellular contexts. Among pairs of independent effects targeting the same gene, 21.0% had identical active-cell-type assignments, 44.1% exhibited nested sharing patterns in which one effect was active in a subset of the cell types affected by the other, 30.5% had partially overlapping but distinct assignments, and only 4.5% had completely disjoint assignments (**Fig. S22**). Thus, although independent regulatory effects targeting the same gene generally acted in overlapping cellular contexts, their sharing patterns were frequently non-identical, with some effects acting in completely distinct cell populations.

Together, these analyses illustrate how scFM enables a comprehensive characterization of regulatory-effect sharing, from pairwise relationships between cell types to the cellular contexts of individual causal effects, including distinct sharing patterns among independent effects targeting the same gene.

### scFM prioritizes regulatory variants enriched for complex-trait heritability

We next investigated whether eQTL variants prioritized by scFM contribute disproportionately to complex-trait *h*^2^. Following ref. ^22^, we constructed continuous SNP annotations across all nine cell types using the maximum PIP across eGenes, and compared results with SuSiE (using the maximum PIP across cell types) and mvSuSiE. We evaluated these annotations using stratified LD score regression (S-LDSC) ^23–25^ and meta-analyzed results across 19 independent blood-related traits and immune-mediated diseases (see **Methods**).

While the PIP annotations from the three methods captured similar, albeit modest, proportions of *h*^2^ (1.47%, 1.92%, and 1.87% for scFM, mvSuSiE, and SuSiE, respectively; **Fig. 7A** and **Table S7**), the scFM annotation had substantially lower mean PIP across SNPs and achieved 4.3-fold and 1.7-fold greater *h*^2^ enrichment than SuSiE and mvSuSiE, respectively (25.0 ± 2.2x versus 5.8 ± 0.4x and 14.3 ± 1.4x; **Fig. 7B** and **Table S7**). All three annotations showed significant conditional effects on *h*^2^ after accounting for the baseline-LD model (*P* < 1.4 x 10^-14^ for all S-LDSC **τ**\* coefficients). These results indicate that scFM assigns lower average PIP across SNPs while capturing a comparable proportion of complex-trait *h*^2^, resulting in substantially greater *h*^2^ enrichment; this finding is consistent with the stronger enrichment of scFM PIP in functional annotations (**Fig. 4D**). As a negative control, we analyzed 25 independent brain-related traits and observed substantially lower *h*^2^ enrichment across all three methods (4.1-9.5-fold lower than for blood-related traits and immune-mediated diseases), with no significant conditional effects after accounting for the baseline-LD model and correcting for multiple testing (*P* > 0.04 for all **τ**\*; **Table S7**).

**Fig. 7:**
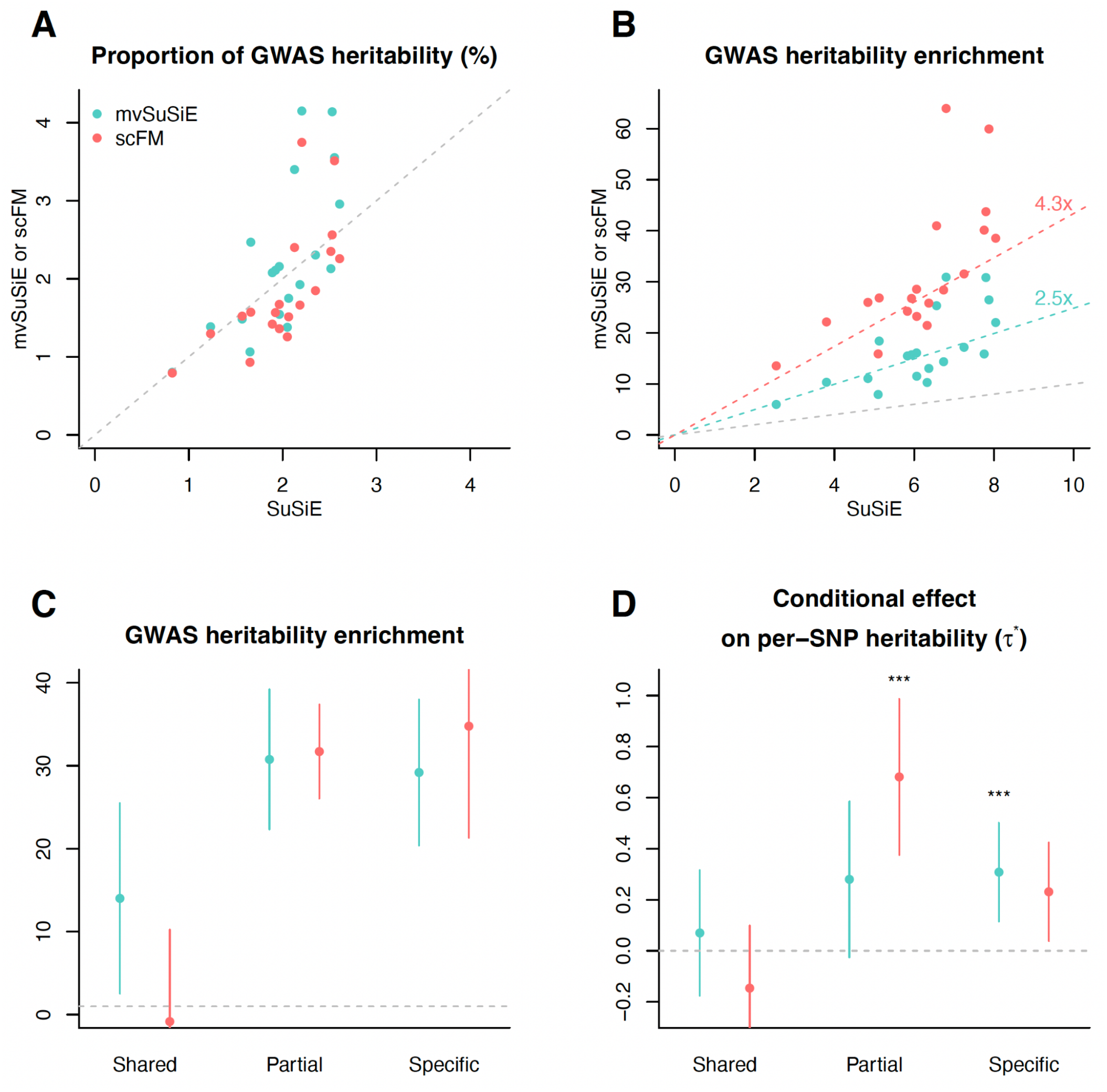
scFM prioritizes regulatory variants enriched for complex-trait heritability and characterizes the disease relevance of regulatory-effect sharing. (**A**) Proportion of heritability (*h*^2^) captured by continuous PIP annotations from scFM and mvSuSiE compared with SuSiE across 19 independent blood-related traits and immune-mediated diseases. (**B**) *h*^2^ enrichment of the same annotations. Each point represents one trait. Gray dashed lines indicate equality between methods, and colored dashed lines indicate the ratios of meta-analyzed *h*^2^ enrichment estimates relative to SuSiE. (**C**) *h*^2^ enrichment of PIP annotations from scFM and mvSuSiE constructed separately for fully shared, partially shared, and cell-type-specific regulatory effects. (**D**) Standardized conditional S-LDSC coefficients (τ*) estimated by jointly analyzing all six sharing-class annotations alongside the baseline-LD model. Results in (**C-D**) were meta-analyzed across the 19 traits. Asterisks indicate significance after Bonferroni correction for six annotations (***, *P* < 0.05/6). Error bars indicate 95% confidence intervals. Numerical results are reported in **Tables S7-S9**.

We next investigated whether the contribution of fine-mapped regulatory variants to complex-trait *h*^2^ varied across sharing classes. For each joint fine-mapping method, we constructed separate PIP annotations for fully shared, partially shared, and cell-type-specific effects and analyzed them jointly alongside the baseline-LD model. For scFM, partially shared and cell-type-specific effects exhibited significantly greater *h*^2^ enrichment (31.7 ± 2.9x and 34.8 ± 6.9x, respectively) than fully shared effects (−0.8 ± 5.7; *P* = 3.0 x 10^-7^ and 6.4 x 10^-5^ for differences, respectively). mvSuSiE yielded comparable *h*^2^ enrichment for partially shared and cell-type-specific effects, but higher enrichment for fully shared effects, resulting in a less pronounced contrast in *h*^2^ enrichment across sharing classes (**Fig. 7C** and **Table S8**).

We next examined the conditional effects of these annotations on per-SNP *h*^2^. When analyzing the three scFM annotations jointly alongside the baseline-LD model, both partially shared and cell-type-specific effects showed significant conditional effects (*P* = 3.2 x 10^-20^ and *P* = 8.0 x 10^-5^, respectively), whereas fully shared effects did not (*P* = 0.17; **Table S8**). To assess whether scFM provided additional information about complex-trait *h*^2^ beyond mvSuSiE, we jointly analyzed all six sharing-class annotations alongside the baseline-LD model. Two annotations remained significant after multiple-testing correction: partially shared effects identified by scFM (*P* = 1.3 x 10^-5^) and cell-type-specific effects identified by mvSuSiE (*P* = 3.3 x 10^-4^), with the former exhibiting the largest standardized conditional effect (**Fig. 7D** and **Table S9**).

Together, these results highlight the benefits of joint fine-mapping for prioritizing disease-associated regulatory variants and demonstrate the additional disease-relevant information provided by scFM’s characterization of partially shared regulatory effects.

### Joint fine-mapping prioritizes a regulatory variant associated with psoriasis

Having established that scFM prioritizes regulatory variants contributing disproportionately to complex-trait *h*^2^, we next sought to illustrate how scFM can improve the interpretation of individual disease-associated variants.

scFM prioritized rs559406, an intronic variant located 27 kb downstream of the transcription start site of *PTPN2*, as a likely causal eQTL for this gene (PIP = 0.999), and inferred that its regulatory effect was primarily active in NK cells, CD8⁺ T cells, and CD4⁺ T cells, with weaker inferred activity in memory B cells and dendritic cells (**Fig. 8**). These five cell types exhibited the strongest marginal associations at rs559406, including memory B cells (*P* = 0.028) and dendritic cells (*P* = 0.050; **Table S19**). Despite evidence of marginal association in several cell types (e.g., *P* = 1.8 x 10^-7^ in NK cells and *P* = 1.9 x 10^-5^ in CD8⁺ T cells), independent fine-mapping with SuSiE assigned substantially lower PIPs (maximum PIP = 0.316 in CD8⁺ T cells) and did not identify a CS in any of the nine cell types (**Table S19**). mvSuSiE similarly prioritized rs559406 as a likely causal eQTL (PIP = 0.985), but identified only the three cell types with the strongest inferred activity in scFM (**Fig. S23**).

**Figure 8.**
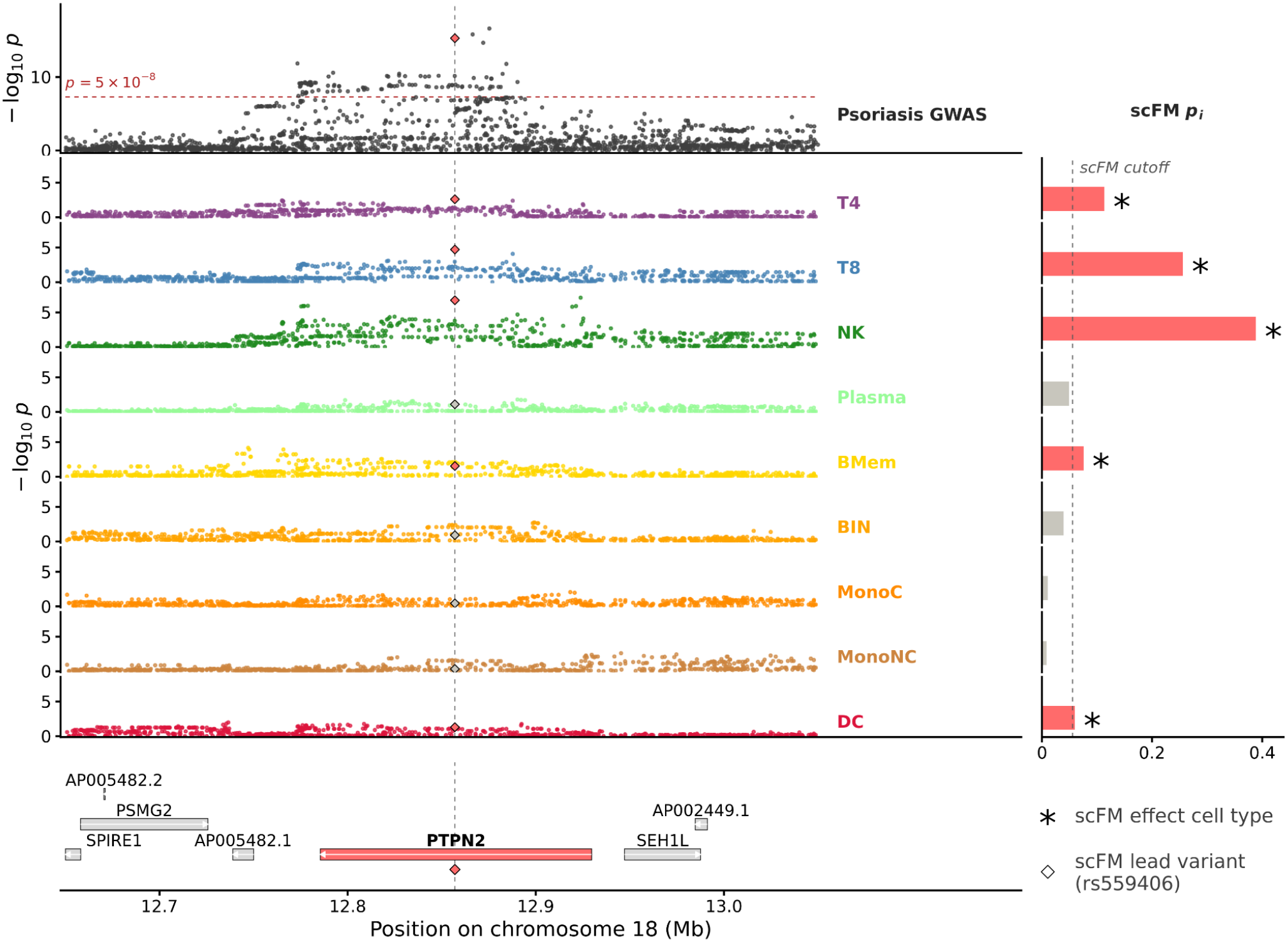
scFM fine-maps a psoriasis-associated *PTPN2* eQTL to a single variant and resolves the cell types in which it acts. Left, association at the *PTPN2* locus (GRCh37) for psoriasis ^26^ (dashed line, *P* = 5 x 10^-8^) and for *PTPN2* expression in nine OneK1K immune cell types, with the gene track below. Diamonds and the vertical dashed line indicate the variant prioritized by scFM (rs559406; PIP = 0.999). Right, relative contribution of each cell type to the regulatory effect inferred by scFM (*p*ᵢ). The vertical dashed line indicates the threshold for active-cell-type inference (1/2*k*, where *k* = 9). Red bars and asterisks indicate cell types inferred to be active, whereas gray bars indicate cell types not inferred to be active.

Notably, rs559406 has been reported as a lead variant at an established psoriasis susceptibility locus in previous GWAS ^26,27^. Colocalization analyses provided strong evidence for a shared causal variant underlying *PTPN2* expression and psoriasis susceptibility in NK cells (PP.H4 = 0.996) and CD8⁺ T cells (PP.H4 = 0.992). *PTPN2* encodes a protein tyrosine phosphatase that negatively regulates cytokine-induced JAK-STAT signaling by targeting JAK1 and JAK3 ^28^ and dephosphorylating STAT1 ^29^. Experimental studies have demonstrated its role in regulating cytokine responses in NK cells ^30^, CD8⁺ T cells ^31^, CD4⁺ T cells ^32^, dendritic cells ^33^, and B cells ^34^, consistent with the cellular contexts inferred by scFM.

Together, this example illustrates how joint fine-mapping substantially improves the prioritization of a psoriasis-associated regulatory variant compared with independent fine-mapping, while scFM provides a more detailed characterization of its inferred activity across immune cell types.

## Discussion

We developed scFM, a computationally efficient method that jointly fine-maps eQTLs across cell types in population-scale single-cell studies. By learning an effect-specific covariance structure, scFM simultaneously prioritizes candidate causal regulatory variants and characterizes the cellular contexts in which individual regulatory effects act. Across a wide range of simulated regulatory architectures, scFM achieved high causal-variant fine-mapping resolution and consistently high power to identify active cell types. Application to nine immune cell types from the OneK1K cohort demonstrated the benefits of joint fine-mapping for increasing the number of fine-mapped regulatory effects within individual cell types, with both joint fine-mapping methods identifying substantially more regulatory associations replicating in FinnGen than independent fine-mapping. Furthermore, scFM concentrated posterior probability on variants with greater enrichment in functional genomic annotations and complex-trait *h*^2^. By leveraging the cellular architecture inferred by scFM, we further showed that partially shared and cell-type-specific regulatory effects provided complementary information about complex-trait *h*^2^. Together, these results highlight the importance of accounting for regulatory-effect sharing during fine-mapping to improve both the localization and cellular interpretation of causal regulatory variants.

Our results highlight several advantages of scFM over existing fine-mapping approaches. Compared with independent fine-mapping using SuSiE, joint fine-mapping increases statistical power by leveraging regulatory effects shared across cell types, improving fine-mapping resolution and increasing the number of effects identified within individual cell types. Independent fine-mapping may also lead to an apparently cell-type-specific regulatory architecture because shared effects remain undetected in less abundant cell populations. Compared with mvSuSiE, scFM achieved comparable or improved causal-variant fine-mapping resolution and substantially greater power to identify active cell types in simulations, although with generally higher CS FDR and higher active-cell-type FDR in some partially shared scenarios. In real data, scFM also achieved greater enrichment in functional genomic annotations and complex-trait *h*^2^. Interestingly, scFM inferred a regulatory architecture more dominated by partial sharing than mvSuSiE, potentially reflecting differences in both covariance modeling and active-cell-type inference. The greater contrast in *h*^2^ enrichment between partially and fully shared effects for scFM, together with the additional *h*^2^ information provided by its partially shared annotation, suggests that these modeling choices may influence the prioritization of disease-relevant regulatory variants. In contrast, CAFEH exhibited elevated CS FDR in simulations containing causal effects, while CASE additionally exhibited substantial false-positive discovery under the global null. Although the larger number of regulatory effects identified by CASE in OneK1K is consistent with its original publication, our simulations under the global null, a scenario not considered in the original CASE study, suggest that some of these additional discoveries may reflect false positives rather than increased statistical power. More broadly, differences in the regulatory sharing patterns inferred by these methods illustrate how statistical modeling choices can influence our understanding of the cellular architecture of gene regulation.

The ability to resolve the cellular contexts of individual regulatory effects has important implications for downstream analyses of single-cell molecular QTLs. FastGxC analyses showed that context-specific eQTLs colocalized with complex-trait GWAS signals more frequently than shared eQTLs ^7^. Recent work also highlighted the relevance of regulatory effects shared across related immune-cell populations to disease susceptibility ^6^. Using CIGMA, Chen et al. demonstrated complex-trait *h*^2^ enrichment in genomic regions surrounding genes exhibiting cell-type-dependent genetic regulation ^14^. Whereas Chen et al. evaluated gene-level annotations, our analyses directly evaluated fine-mapped regulatory variants stratified by their inferred sharing architectures. Consistent with their gene-level findings, we observed high *h*^2^ enrichment for partially shared and cell-type-specific regulatory effects, with both classes providing complementary information about complex-trait *h*^2^. Furthermore, partially shared effects identified by scFM provided additional information about complex-trait *h*^2^ beyond the sharing-class annotations derived from mvSuSiE, while cell-type-specific effects identified by mvSuSiE also provided complementary information. Our results thus extend previous gene-level observations to individual regulatory effects, distinguishing the disease relevance of different sharing architectures within a unified fine-mapping framework. Our analysis of the psoriasis-associated variant rs559406 at the *PTPN2* locus illustrates how joint fine-mapping can improve the prioritization of disease-associated regulatory variants while characterizing their activity across cell types. As population-scale single-cell and multiome resources continue to expand ^6,8,9^, we anticipate that scFM will be increasingly useful for fine-mapping molecular QTLs beyond gene expression, including chromatin accessibility QTLs (caQTLs), and for characterizing regulatory effects across finer cellular populations and states. Jointly fine-mapping eQTLs and caQTLs could further improve fine-mapping power by leveraging shared genetic effects across molecular phenotypes, while providing insights into the regulatory mechanisms underlying gene expression. Another potential application of scFM is to improve cell-type-specific transcriptome-wide association studies (TWAS)^35^. Previous studies have demonstrated the benefits of leveraging shared genetic regulation across cell types for TWAS^36,37^. Incorporating scFM’s effect-specific covariance modeling could further improve gene expression prediction by accommodating distinct sharing patterns among independent regulatory effects targeting the same gene. Integrating these results with GWAS fine-mapping, colocalization, and functional genomic annotations could improve the interpretation of disease-associated loci and guide the selection of variants and cellular contexts for experimental validation.

We note several limitations and directions for future work. First, although scFM learns effect-specific covariance structures from the data, its prior does not explicitly model a separate component for cell-type-specific effects. While our simulations demonstrated that scFM can identify such effects, their discovery remains limited by statistical power, particularly in rare cell populations where little information can be borrowed from other cell types. Given the high *h*^2^ enrichment observed for cell-type-specific effects, improving their discovery may be particularly informative for disease genetics. More generally, active-cell-type inference depends on statistical power and modeling assumptions, and differences in inferred sharing patterns between methods do not necessarily reflect differences in biological accuracy. Larger cohorts and more flexible prior specifications may further improve the characterization of regulatory sharing. Second, scFM currently models normalized pseudobulk gene expression using a Gaussian likelihood. Extending the framework to directly model count data, as implemented for eQTL mapping in jaxQTL ^3^, could better account for the distributional properties of single-cell expression data. Third, scFM currently requires individual-level genotype and expression data; an extension to summary statistics would facilitate joint analyses across cohorts for which individual-level data cannot be shared. Fourth, our empirical analyses were restricted to circulating immune cells from predominantly European-ancestry cohorts. Despite the high *h*^2^ enrichment of fine-mapped eQTLs, the proportion of complex-trait *h*^2^ captured by these annotations remained modest across all methods ^38^. Larger cohorts and profiling of additional disease-relevant cell types and states may increase the proportion of *h*^2^ captured, while applications to genetically diverse populations and extensions to multi-ancestry fine-mapping could further improve resolution and generalizability. Finally, although scFM prioritizes candidate causal regulatory variants and their cellular contexts, establishing the underlying molecular mechanisms will require complementary functional and perturbational studies.

Despite these limitations, scFM provides a flexible framework for jointly fine-mapping regulatory variants and resolving the cellular architecture of individual regulatory effects. By linking genetic variation to molecular phenotypes and their cellular contexts, scFM facilitates the interpretation of disease-associated variants and advances our understanding of the regulatory mechanisms underlying complex traits.

## Materials and methods

### scFM model and inference

#### Statistical model

To jointly fine-map variants that regulate gene expression across multiple cell types, we assume a model similar to mvSuSiE ^18^, in which pseudobulk gene expression *Y* is an *N* by *K* matrix, where *N* and *K* are the numbers of individuals and cell types, respectively. Individual-level genotypes X are represented by an *N* by *p* matrix, where *p* is the number of SNPs. We model pseudobulk gene expression as a linear combination of genotypes *X* and the effect matrix *B*, a p by *K* matrix accounting for the cis-regulatory effect of each SNP in each cell type distributed as

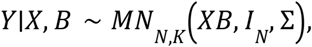

where *MN_N_*_,*K*_(*M*, *U*, *V*) denotes the matrix normal distribution with mean *M*, row-covariance *U*, and column-covariance *V*. Here, we assume *U* = *I_N_* (i.e. individuals are independent) and *V* = Σ which captures residual covariance across K cell types within individuals.

The total genetic effect matrix B is the sum of L single-effect (i.e. rank-1) matrices given by, 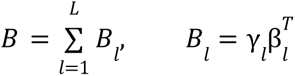 where γ*_l_* ∈ {0, 1}^*p*^ is an indicator vector (i.e. which variant is causal) with exactly one nonzero entry identifying the variant for effect *l*, and β_*l*_ ∈ *R^K^* is a vector of effect sizes across cell types. We assume the prior distributions γ_*l*_ ∼ *Multinomial*(1, π), β*_l_*∼ *N_K_*(0, *C_l_*), where π specifies the prior probabilities of variant inclusion and *C_l_* is the *K* by *K* prior effect-size covariance matrix for effect *l*. Learning a separate covariance matrix for each effect allows independent regulatory variants targeting the same gene to exhibit distinct cellular sharing architectures.

#### Variational inference of model parameters

Given the scFM model, we seek to infer the posterior distribution of the latent variables γ and β conditional on the observed genotype and expression data, with *C_l_*, π and Σ as hyperparameters. Exact inference of the joint distribution of latent variables is computationally intractable because of the large number of possible causal-variant configurations. Therefore, we use variational inference to approximate the posterior by maximizing the evidence lower bound, which is equivalent to minimizing the Kullback-Leibler (KL) divergence from the variational distribution to the posterior. The algorithm iteratively infers the hyperparameters while keeping the variational parameters fixed, and infers the variational parameters while keeping the hyperparameters fixed. scFM initializes a canonical covariance matrix and learns the prior covariance during fine-mapping, without requiring users to specify a collection of covariance structures. This is different from the two step approach in mvSuSiE, which involves specifying prior effect-size covariance structures using a data-driven approach (i.e. mashr^39^) or specifying existing structures before performing fine-mapping. We provided the complete mathematical derivations and the coordinate ascent variational inference algorithm^40^ in **Supplementary Note 1** and details of the differences from mvSuSiE in **Supplementary Note 4**.

#### Computing PIP and credible sets

For SNP *j*, the joint posterior inclusion probability (PIP) is the posterior probability of a nonzero regulatory effect in at least one cell type. Let α*_lj_* denote the variational posterior probability that SNP *j* is selected for effect *l*. Under the factorized approximation, the marginal PIP is 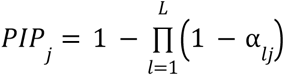. For each effect, we construct a credible set (CS) at coverage level ρ by selecting the smallest set of SNPs whose cumulative effect-specific posterior probability is at least 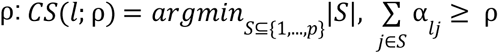. We used 90% CSs throughout our simulation and real data analysis. For scFM, we excluded CSs with purity below 0.5, defined as the minimum absolute pairwise genotype correlation among variants in the CS, and applied the likelihood-ratio filter implemented in mvSuSiE ^18^ to remove likely null effects.

#### Active-cell-type inference

For each scFM effect *l* of an eGene, we extract the learned prior effect covariance matrix *C*_l_ and compute its leading eigenvector *u*_l_. We define the per-cell-type loading for cell type *i* as the normalized squared component of this eigenvector: 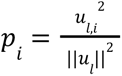. The loading measures the contribution of each cell type to the dominant cross-cell-type axis of the effect, which equals 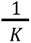 under uniform effects and approaches 1 for an effect confined to a single cell type. Squaring the eigenvector components evaluates effect activity based on magnitude alone while ignoring effect direction. We classify cell type *i* as active if its loading exceeds half the expected value under uniform sharing across tested cell types, i.e., 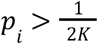

### Simulations

#### Fine-mapping methods

We benchmarked scFM against SuSiE^16^, CAFEH^17^, mvSuSiE^18^, and CASE^13^ using 90% credible sets (CSs) alongside each method’s standard post-processing and filtering workflows, where applicable. While SuSiE was executed independently within each cell type, CASE performed joint fine-mapping on summary statistics across cell types to output cell-type-specific results. The remaining methods jointly modeled expression data across multiple cell types. Because SuSiE and CASE return cell-type-specific posterior inclusion probabilities (PIPs) and CSs, we assigned each variant its maximum PIP across cell types and kept CSs distinct across cell types to prevent double-counting inferred signals. For scFM, we filtered out CSs with purity below 0.5 (defined as the minimum absolute pairwise correlation among variants within the set) and applied mvSuSiE’s likelihood-ratio test to eliminate likely null effects. In null simulations, all methods were run with their default settings for the maximum number of causal effects. For simulations containing causal signals, we fixed the number of causal effects (*L*) across all tools except CASE, which automatically infers signal count. To test robustness against misspecification of *L*, we re-analyzed the baseline simulations using maximum causal effect counts of 2, 3, 5, or 10 for SuSiE, CAFEH, mvSuSiE, and scFM.

#### Null simulations using OneK1K data

To evaluate false-positive discovery under the null, we selected 2,479 genes identified as eGenes by SuSiE, mvSuSiE, CASE and scFM in the OneK1K analysis (see section below). For each gene, we permuted individual-level genotypes while keeping gene expression and covariates unchanged across nine cell types, thereby disrupting genotype-expression associations while preserving genotype distributions and cross-cell-type expression structure. We quantified false-positive discovery as the proportion of genes with at least one reported CS and the average number of CSs per gene.

#### Simulation of genotype data

To simulate realistic genotype data, we generated standardized genotypes based on LD patterns from the European-ancestry panel of the 1000 Genomes Project ^41^. We randomly selected 200 genes from GENCODE ^42^ and extracted variants within ±500 kb of their transcription start and end sites. Variants were filtered for minor allele frequency (MAF) > 0.01 and Hardy-Weinberg equilibrium *P* > 10^-5^. Only genes with at least 100 SNPs in cis-regions for testing were selected for analyses. For each gene, we estimated LD from the retained variants and simulated standardized genotypes using this LD matrix (see **Supplementary Note 3**).

#### Simulation of gene-expression data

For each gene, we simulated gene expression across *K* cell types and *N* individuals as a function of the genotype matrix, *L* causal eQTL effects with per-cell-type *h*^2^, cross-cell-type effect correlation ρ_g_ and residual correlation ρ_e_. For fully shared effects, we sampled a vector of effect sizes for each causal variant from a multivariate normal distribution *MVN*(0, Σ), where Σ is a *K* x *K* effect covariance matrix (if effects are broadly shared by K cell types) with diagonal elements *h*^2^/*L* and off-diagonal elements ρ_g_*h*^2^/*L*. The resulting expression phenotypes were generated by adding residual variation with variance 1 - *h*^2^ and cross-cell-type correlation ρ_e_. Genetic components Xβ were standardized within each cell type so that the genetic variance equaled *h*^2^, giving each phenotype unit total variance.

As a baseline, we simulated *L* = 2 causal eQTLs across *K* = 9 cell types, with a sample size of *N* = 600, per-cell-type *h*^2^ = 0.05, cross-cell-type effect correlation of ρ_g_ = 0.8, and residual correlation of ρ_e_ = 0.4. These parameters were chosen to approximate population-scale single-cell eQTL studies. We considered different sharing architectures and independently varied *K*, *L*, *N*, *h*^2^, ρ_g_, and ρ_e_ around this baseline configuration.

We next simulated partially shared causal effects by restricting each causal variant to *c* of the *K* cell types, with *c* varying from three to seven out of *K* = 9. For each causal variant, effect sizes in the *c* active cell types were sampled from the multivariate normal distribution described above, while effects in the remaining *K* − *c* cell types were set to zero. Both causal variants were active in the same randomly selected subset of cell types, mimicking regulatory effects shared across a limited number of cell types.

We further considered two scenarios combining fully shared and cell-type-specific causal effects. Cell-type-specific effects were simulated as nonzero in a single cell type, with effect sizes drawn from a normal distribution. The first scenario combined one fully shared effect with one cell-type-specific effect in each of the *K* cell types. The second combined one fully shared effect with cell-type-specific effects restricted to a randomly selected subset of *c* cell types. Further details are provided in **Supplementary Note 3**.

#### Evaluation metrics for simulations with causal effects

We evaluated fine-mapping methods using three categories of metrics: causal-variant fine-mapping, active-cell-type inference, and computational efficiency. Unless otherwise specified, metrics were calculated for each simulated gene and averaged across the 200 genes in each simulation scenario.

For causal-variant fine-mapping, we evaluated four metrics: (i) mean PIP at causal variants, defined as the average PIP assigned to simulated causal variants; (ii) CS size, defined as the average number of variants per reported CS; (iii) CS coverage, defined as the proportion of simulated causal variants contained within at least one reported CS; and (iv) CS FDR, defined as the proportion of reported CSs that did not contain a simulated causal variant. For simulations combining shared and cell-type-specific effects, PIP and CS coverage were additionally evaluated separately for each class of causal effects.

For active-cell-type inference, we defined a cell type as truly active when the simulated causal variant had a nonzero effect in that cell type. For scFM, active cell types were identified using the inferred effect-specific covariance structure. For mvSuSiE, we used the local false sign rate (lfsr) ^19^, whereas for SuSiE and CASE, a cell type was considered active when a CS was reported for the corresponding effect in that cell type. We evaluated active-cell-type power, defined as the proportion of truly active cell types correctly identified, and active-cell-type FDR, defined as the proportion of inferred active cell types that were not truly active. Active-cell-type power and FDR were calculated for each CS, averaged across CSs within each gene, and then averaged across simulated genes. For computational efficiency, we measured the wall-clock time required to fine-map each gene, excluding input/output operations, and reported the median runtime per gene using a single CPU thread. Additionally, scFM can be run on GPU which will further reduce the runtime of fine-mapping.

### Real data analysis

#### Dataset and Preprocessing

We obtained our large-scale single-cell RNA-seq dataset from OneK1K^4^, which includes 14 cell types from 982 individuals: dendritic cells (DC), non-classical monocytes (MonoNC), classical monocytes (MonoC), CD4ET, CD4NC, CD4SOX4, CD8NC, CD8S100B, CD8ET, NKR, NK, BIN, BMem and plasma cells. For downstream interpretation, following the cell lineage shown in Fig. 1D of the OneK1K paper ^4^, we grouped CD4NC, CD4SOX4 and CD4ET into T4 cells, CD8NC, CD8S100B and CD8ET into T8 cells, and NKR and NK into NK cells. The analyses were conducted on nine cell types after grouping.

We applied the GTEx pipeline (Web Resources) to prepare expression measurements from scRNA-seq for the linear model. We filtered genes using a minimum expression frequency of 10% of individuals and a transcripts per million (TPM) threshold of 0.1. After quality control, 10,565 genes remained, and we applied a rank-based inverse normal transformation to their expression measurements.

Since scFM jointly models molecular phenotypes across multiple cell types, we analyzed 9,644 genes expressed in at least two cell types. We selected SNPs in the cis-region (±500 kb) of each gene with MAF > 1% and HWE mid-adjusted *P* > 10^-6^. We ran scFM with *L* = 10, adjusting for seven gene-expression PCs, five genotype PCs, age and sex.

#### Method comparison

Based on overall performance across simulation scenarios, we focused our main OneK1K comparisons on scFM, mvSuSiE and SuSiE. SuSiE, although not designed for multiple cell types, provides a baseline to demonstrate the advantage of joint modeling of gene expression across cell types. CAFEH and CASE results are presented in supplementary analyses. We compared scFM with SuSiE and mvSuSiE, with CAFEH and CASE results reported in supplementary analyses. We defined eGenes as genes with at least one CS passing the applicable filters. We compared eGene discovery, the frequency of high-confidence variants (PIP > 0.9), average CS size, number of CSs per eGene and number of CS-cell-type pairs. For comparisons restricted to common eGenes, we used genes identified by all three methods. We used 90% CSs and the purity filter described above. SuSiE was run independently within each cell type.

#### Replication of fine-mapped effects in FinnGen

We evaluated the replication of CS-cell-type pairs identified by all three methods using the FinnGen single-nucleus multiome dataset (release v1; ref. ^8^), which profiled peripheral blood mononuclear cells from 1,108 Finnish donors. Public cis-eQTL summary statistics estimated using SAIGE-QTL ^2^ on GRCh38 were used for the analysis. We mapped OneK1K CD4 T cells, CD8 T cells, NK cells, and dendritic cells to their corresponding FinnGen level-1 populations; naive and memory B cells were mapped to B cells, and classical and non-classical monocytes were mapped to monocytes. Plasma cells were excluded due to the lack of a corresponding level-1 population. For each CS-cell-type pair, we tested the lead variant. Pairs were eligible for evaluation if the gene was tested and the lead variant was present in the corresponding FinnGen dataset. Successful replication required a significance threshold of *P* < 0.05 and concordant effect directions with the OneK1K marginal association (estimated by regressing residualized expression on residualized genotype). We report both the total count and proportion of eligible pairs that replicated. Note that because some OneK1K cell populations map to broader FinnGen categories, replication does not independently establish subtype-specific activity.

#### Functional enrichment analysis

We evaluated functional enrichment among eGenes identified by all three methods. For each gene and functional annotation, we modeled SNP PIPs using logistic regression, following an approach similar to TORUS ^43^. For a SNP with binary annotation indicator *a_j_*, we fitted the model *logit*(*P_j_*) = *b*_0_+ *wa_j_*, where *P_j_* is the modeled PIP and *w* is the log odds ratio for the annotation. We meta-analyzed log odds ratios across genes for which the regression converged, using inverse-variance weights, and exponentiated the resulting estimate. We also characterized the distance of fine-mapped eQTLs from the transcription start site (TSS).

#### Characterization of sharing patterns across cell types

scFM outputs joint credible sets inferred across all available cell types for each eGene. Using the active-cell-type inference described above, we characterized effects as fully shared, partially shared or cell-type-specific. We computed the number of effects in each sharing class, the number of cell-type-specific effects for each cell type, and the effect-sharing patterns across all nine cell types.

For each fine-mapped effect *l* of a gene, scFM estimates an effect covariance matrix *C_l_* across the cell types tested for that gene. For each gene, we averaged these matrices over effects with a CS, and for each pair of cell types we averaged the resulting entry over all genes in which both cell types were tested, yielding *S_ij_*. The pairwise effect-sharing correlation was calculated as 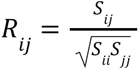.

We defined the distance of each CS from the TSS using the absolute distance between its lead variant and the TSS. Proximal effects were within 10 kb of the TSS and distal effects were more than 50 kb away. We calculated pairwise sharing separately for each subset and compared it with sharing across all effects. We grouped the 36 cell-type pairs by lineage relationship: within sublineage (5 pairs), within lineage but between sublineages (13 pairs), or between lymphoid and myeloid lineages (18 pairs). The sublineages were T cells, B cells (including plasma cells), NK cells, monocytes and dendritic cells. We report individual pairwise correlations and group means.

We classified effects using the active-cell-type inference procedure described above and tabulated sharing classes and combinations of active cell types. For effects active in both members of a cell-type pair, we evaluated the proportion with opposite effect directions. Among genes with at least two CSs, we compared their sets of active cell types, classifying pairs as identical, nested, partially overlapping or disjoint. For nested pairs, we additionally counted the difference in the number of active cell types.

### Estimating complex-trait heritability enrichment of fine-mapped eQTLs

Following ref. ^22^, we constructed continuous SNP annotations from fine-mapping results. For scFM and mvSuSiE, we assigned each SNP its maximum PIP across eGenes. For SuSiE, we additionally took the maximum across cell types. We constructed cell-type-specific annotations retaining effects inferred to be active in the corresponding cell type. For scFM and mvSuSiE, we additionally constructed separate annotations for fully shared, partially shared and cell-type-specific effects.

We assessed the contribution of fine-mapped eQTLs to complex-trait *h*^2^ using S-LDSC ^23–25^ across 19 independent blood-related traits and immune-mediated diseases and 25 independent brain-related traits as negative controls (**Table S7**). We computed stratified LD scores using 1-cM windows and the 1000 Genomes Project Phase 3 European reference panel ^41^. Regression used HapMap3 SNPs excluding the MHC region. We analyzed each overall PIP annotation separately alongside the 97 annotations of the baseline-LD v2.2 model ^25^. For sharing-class analyses, we fitted the three annotations for each method jointly alongside baseline-LD and additionally fitted all six sharing-class annotations from scFM and mvSuSiE in a single model.

We evaluated the proportion of *h*^2^ attributed to each annotation, enrichment and the standardized conditional regression coefficient **τ**\*. For continuous annotation *a*, enrichment is the proportion of *h*^2^ attributed to the annotation divided by its mean value across SNPs. The standardized coefficient is 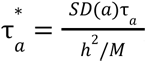, where *M* is the number of SNPs used to define total *h*^2^. This coefficient quantifies the proportional change in per-SNP *h*^2^ associated with a one-standard-deviation increase in the annotation, conditional on other annotations in the model. The baseline-LD model includes probabilistic molecular-QTL annotations derived from GTEx and BLUEPRINT ^22,44,45^. We meta-analyzed results across traits within each group. For the six-annotation model, we used Bonferroni correction for six tests.

### Case Study

To illustrate the application of joint fine-mapping, we selected *PTPN2* as a case study, where sc-eQTL was identified by scFM but missed by fine mapping performed on each cell type using SuSiE ^16^. Fine-mapping results were obtained from the OneK1K analysis described above ^4^. For the scFM credible set led by rs559406, a cell type was defined as active when its share of the effect (*p*_i_) was at least 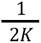 with *K* = 9 cell types. For mvSuSiE, a cell type was defined as active when the local false sign rate of the corresponding credible set was below 0.01, following the threshold established in the original study ^18^. Marginal eQTL statistics were computed per cell type by least-squares regression of residualized gene expression on genotype for each cis-SNP (n = 740 donors).

We obtained GWAS summary statistics for the psoriasis meta-analysis of Dand et al.^26^ for the region surrounding *PTPN2* (Supplementary Data 1). rs559406 was reported as the sole independent association signal (*P* = 2.48 x 10^-17^). GWAS variants were matched to the eQTL SNP set on position and both alleles, and effects were aligned to the allele counted in the eQTL data.

A previous study ^26^ reported a single psoriasis association signal in the linkage disequilibrium (LD) block containing *PTPN2*. We therefore tested colocalization between the psoriasis GWAS and the *PTPN2* eQTL separately within each cell type under the single-causa-variant coloc ^46,47^. We applied the default prior probabilities (*p*_1_ = *p*_2_ = 10^-4^; *p*_12_ = 10^-5^) and set the prior effect standard deviations to 0.2 for the GWAS and 15% of the expression standard deviation for the eQTL.

## Supporting information

Supplementary Notes 2-4 (scFM Method Details)

Supplementary Note 1 (scFM Method Derivation)

## Data Availability

All data produced in the present work are contained in the manuscript

## Code and Data Availability

scFM software: https://github.com/mancusolab/scfm

scFM analysis code: https://github.com/mancusolab/scfm_analysis_code

OneK1K fine-mapping results: https://doi.org/10.5281/zenodo.25395159

## Web Resources

JAX: https://github.com/jax-ml/jax

eQTL Gen: https://www.eqtlgen.org/cis-eqtls.html

GTEx pipeline:https://github.com/broadinstitute/gtex-pipeline

## Declaration of AI Usage

The authors used generative AI tools, including ChatGPT and Gemini, to refine the language of the manuscript, and AI-assisted coding tools, including Claude Code, to assist with data analysis. The authors reviewed and verified the resulting text and code and took full responsibility for the content of the manuscript.

## Acknowledgments

This work was funded in part by the National Institutes of Health (NIH) under awards P01CA196569, R01HG012133, R01CA258808, R35GM147789, and R01GM140287. We thank Dr. Joseph Powell for kindly sharing their processed OneK1K gene expression count matrix and genotype data. We thank members from the Impact of Genomic Variation on Function (IGVF) consortium QTL focus group for insightful discussions. We thank all members of Mancuso lab and Gazal lab for fruitful discussions. We appreciate Dr. Kelly Street, Dr. Arun Durvasula and Dr. Brunilda Balliu for valuable feedback for the work. We thank the International Multiple Sclerosis Genetics Consortium (IMSGC) for sharing multiple sclerosis GWAS summary statistics.

## Author Contributions

X.R., N.M., and S.G. conceived the study. X.R., S.G., and N.M. developed the method. X.R. and S.G. performed analyses. X.R., Z.Z., Z.L and Y.D. prepared data. All authors edited and approved the manuscript.

