## Supplementary Figures for "Joint fine-mapping of single-cell eQTLs resolves disease-relevant regulatory sharing"

### Supplementary material for Joint eQTL fine-mapping across cell types reveals pervasive partial sharing of cis-regulatory effects

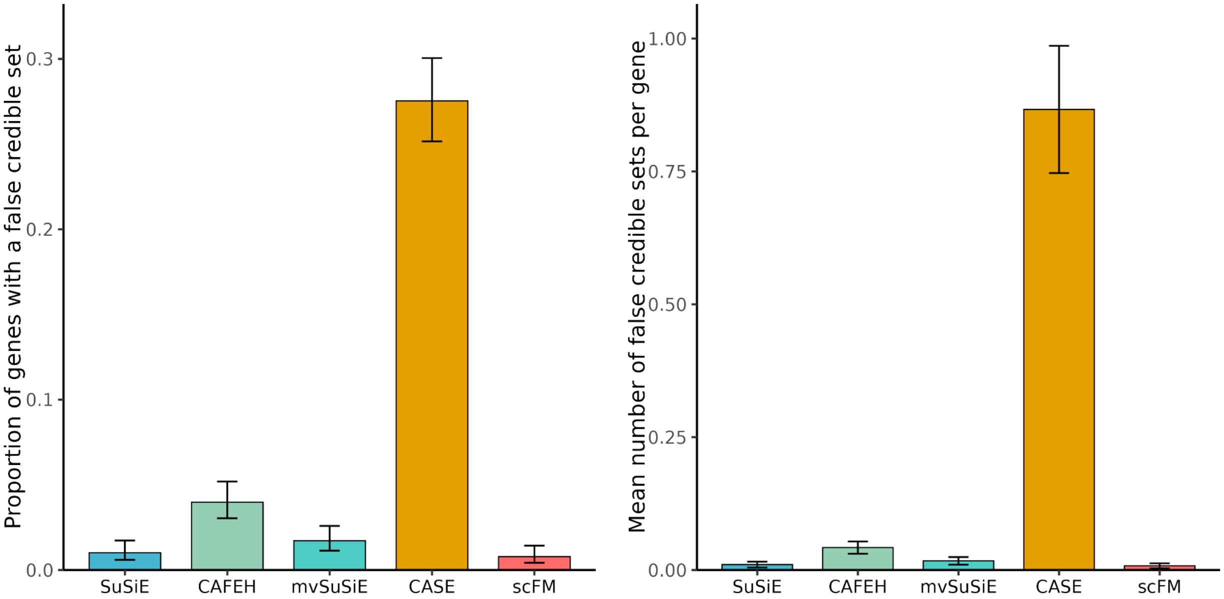


**Fig. S1: scFM controls false-positive discovery in OneK1K-derived null simulations.**

Genotypes were permuted across individuals for 2,479 genes and nine cell types to remove genotype-expression associations while preserving the cross-cell-type expression structure. Performance of SuSiE, CAFEH, mvSuSiE, CASE, and scFM was assessed by the proportion of genes with at least one false CS (left) and the mean number of false CS per gene (right). Error bars indicate 95% confidence intervals.

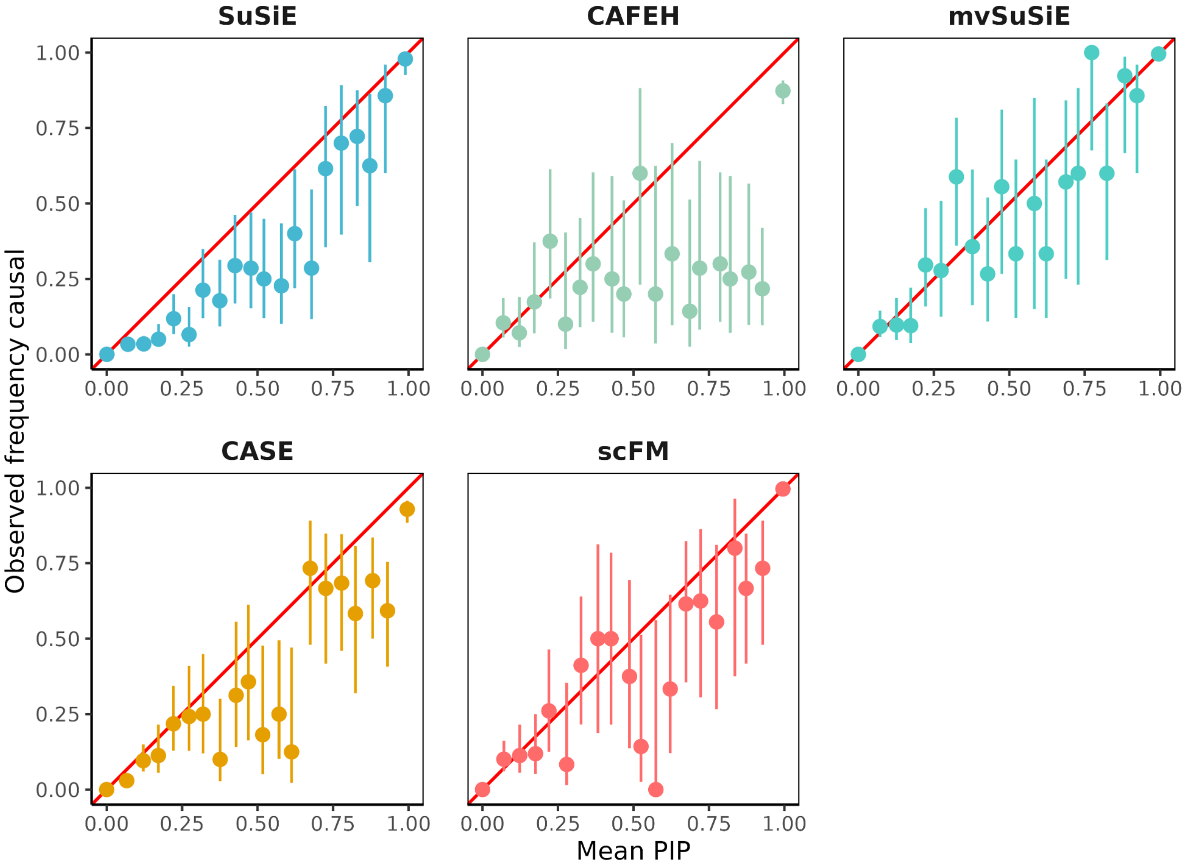



**Fig. S2: Assessment of PIP calibration.**

Variables across all simulations were grouped into 20 bins according to their reported PIP. The plot shows the average PIP for each bin against the proportion of the SNP being causal in that bin. A well-calibrated method should produce points near $x = y$ line (the diagonal red lines). Error bars indicate 95% confidence intervals.

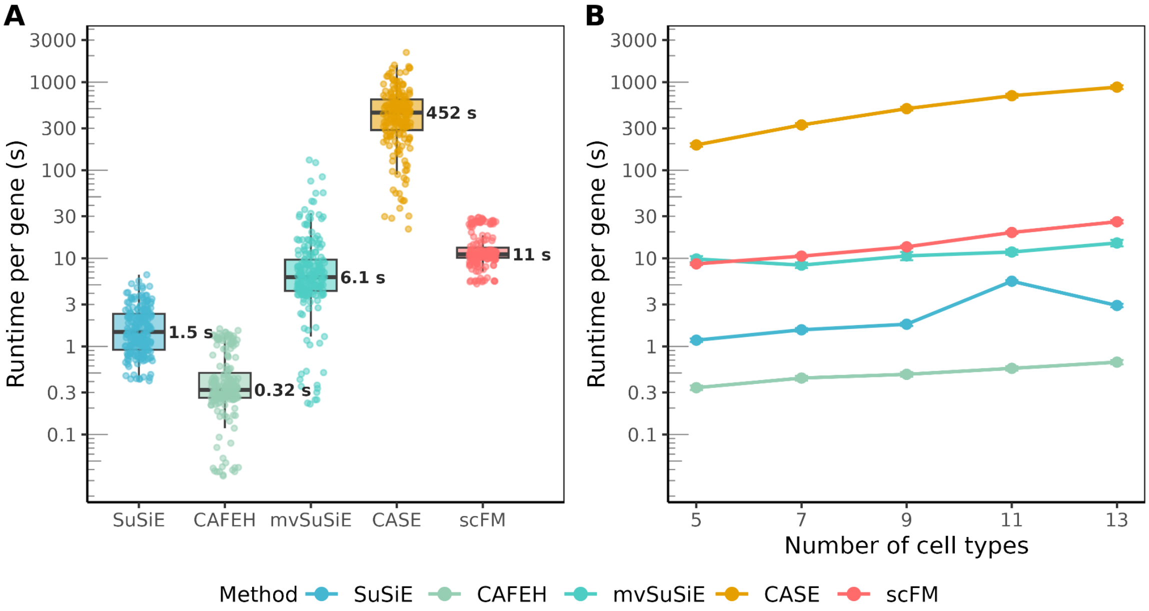


**Fig. S3: Comparison of computational runtime across fine-mapping methods in simulations.**

**(A)** Distribution of runtime per gene for SuSiE, CAFEH, mvSuSiE, CASE, and scFM, with median runtime indicated for each method. **(B)** Runtime per gene across increasing numbers of cell types ($K$ = 5, 7, 9, 11, and 13). Runtime is reported in seconds on a logarithmic scale.

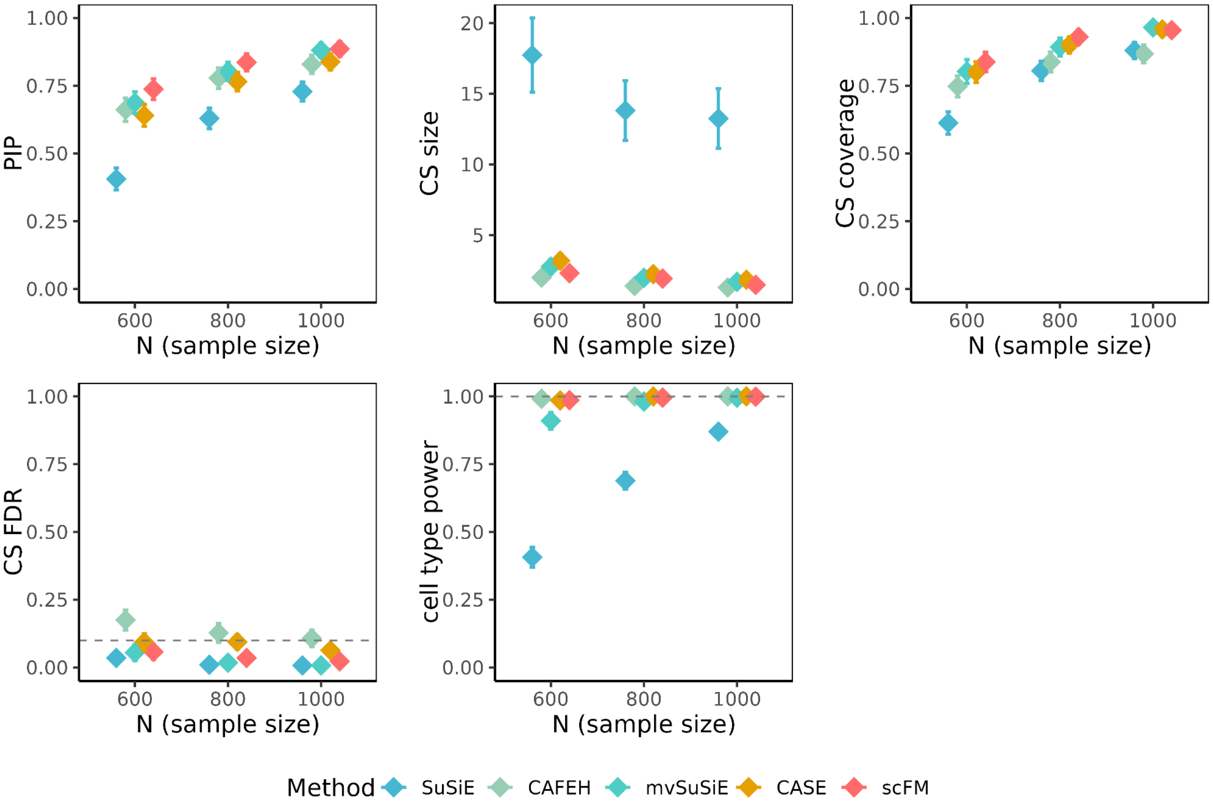


**Fig. S4: Performance of fine-mapping methods across sample sizes in simulations.**

Performance of SuSiE, CAFEH, mvSuSiE, CASE, and scFM across increasing sample sizes ($N$ = 600, 800, and 1,000), assessed by causal-variant PIP, CS size, CS coverage, CS FDR, and active-cell-type power. Error bars indicate 95% confidence intervals.

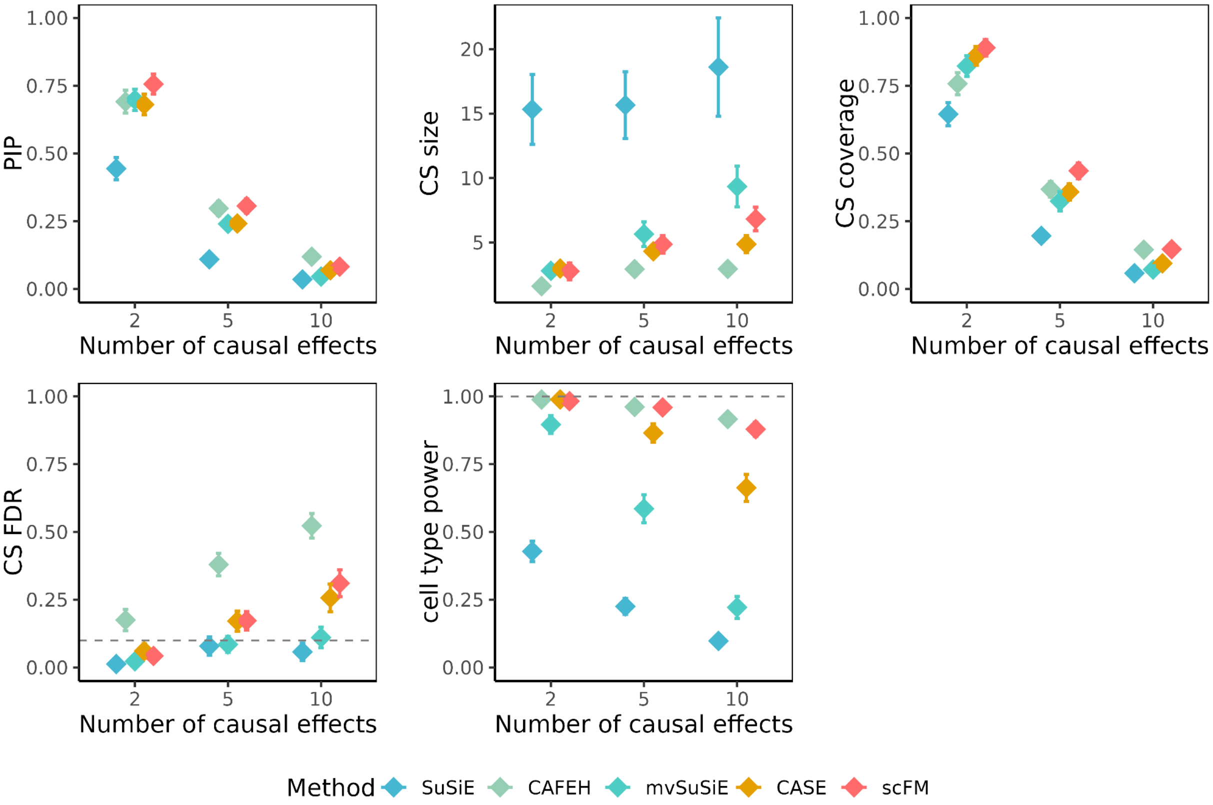



**Fig. S5: Performance of fine-mapping methods across numbers of causal variants in simulations.**

Performance of SuSiE, CAFEH, mvSuSiE, CASE, and scFM across increasing numbers of causal variants ($L$ = 2, 5, and 10), assessed by causal-variant PIP, CS size, CS coverage, CS FDR, and active-cell-type power.Error bars indicate 95% confidence intervals.

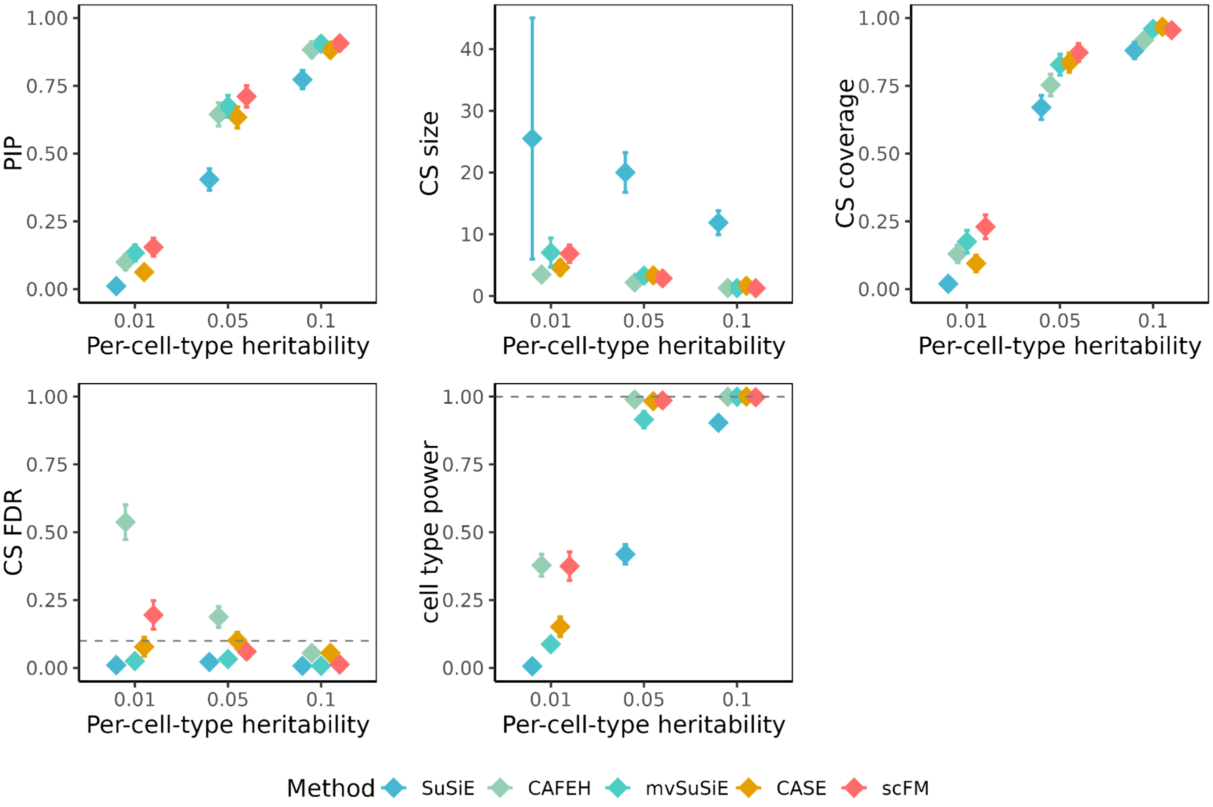


**Fig. S6: Performance of fine-mapping methods across heritability levels in simulations.**

Performance of SuSiE, CAFEH, mvSuSiE, CASE, and scFM across different per-cell-type heritability levels ($h^2$ = 0.01, 0.05, and 0.10), assessed by causal-variant PIP, CS size, CS coverage, CS FDR, and active-cell-type power. Error bars indicate 95% confidence intervals.

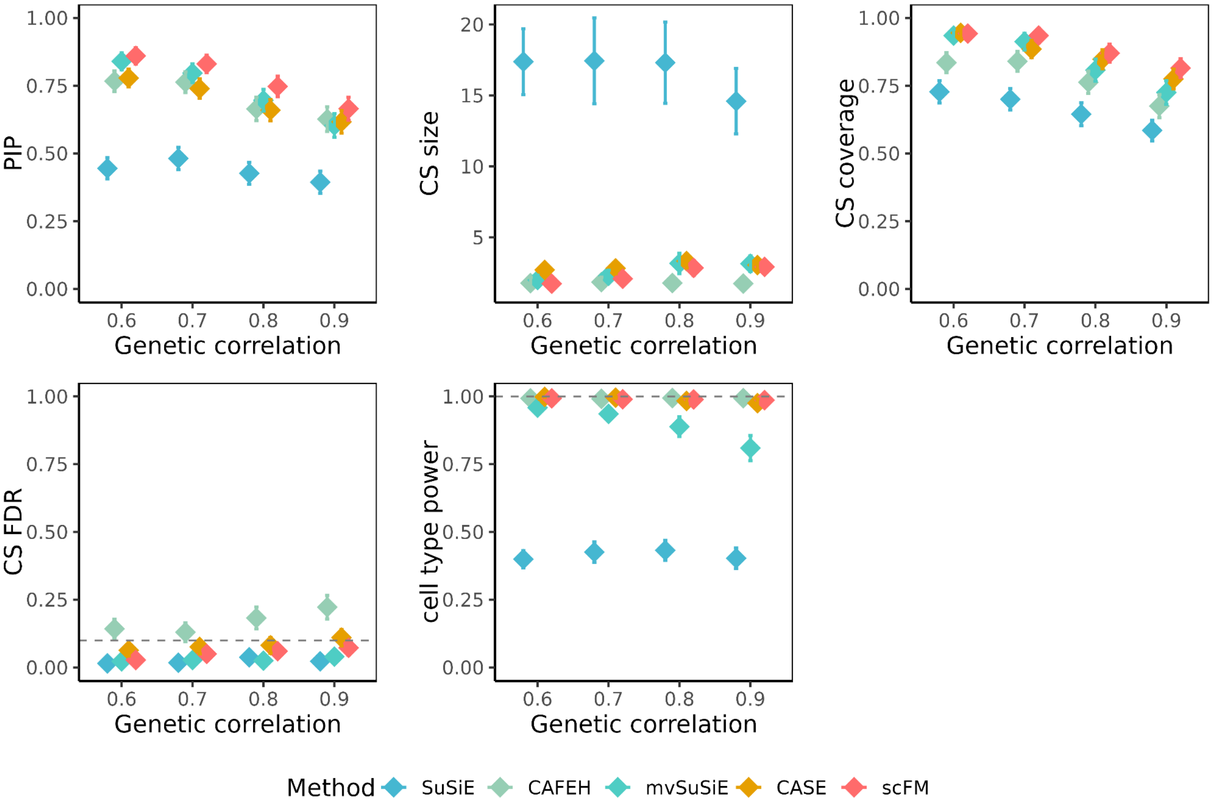


**Fig. S7: Performance of fine-mapping methods across genetic correlations in simulations.**

Performance of SuSiE, CAFEH, mvSuSiE, CASE, and scFM across different cross-cell-type effect correlations ($\rho_g$ = 0.6, 0.7, 0.8, and 0.9), assessed by causal-variant PIP, CS size, CS coverage, CS FDR, and active-cell-type power. Error bars indicate 95% confidence intervals.

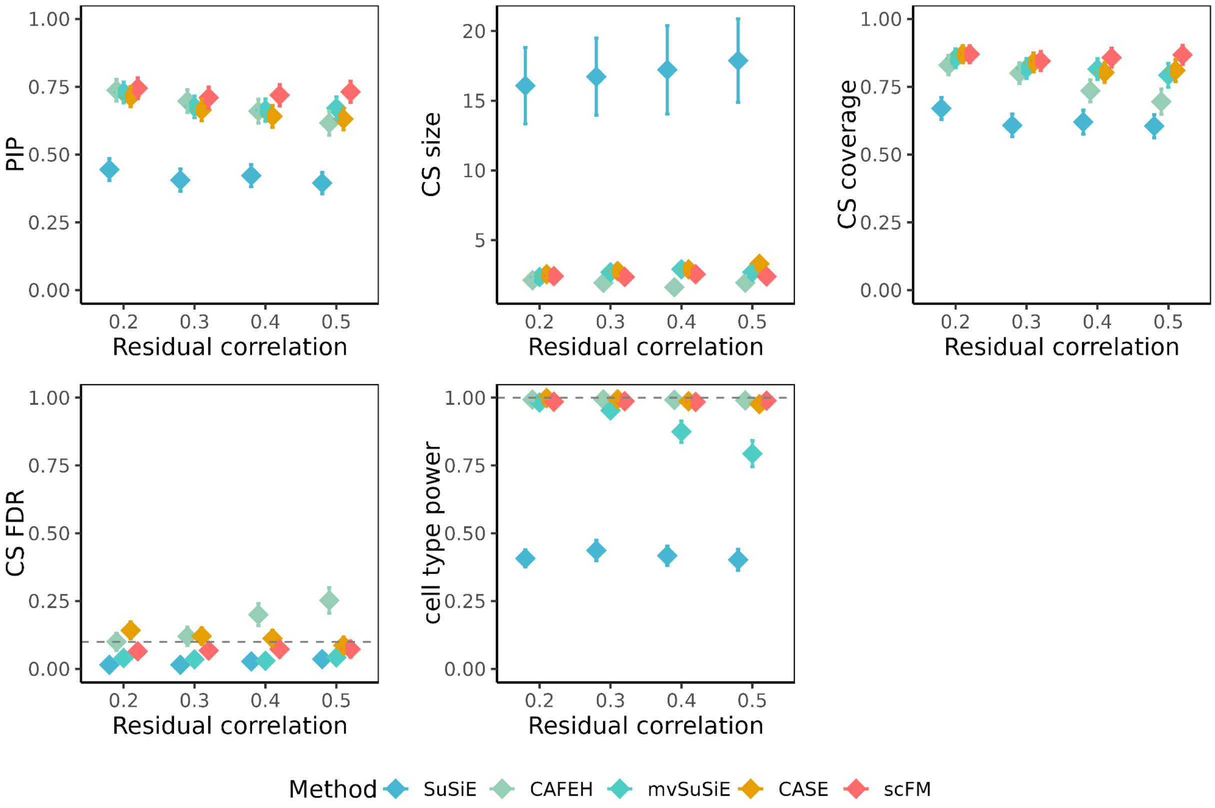


**Fig. S8: Performance of fine-mapping methods across residual correlations in simulations.**

Performance of SuSiE, CAFEH, mvSuSiE, CASE, and scFM across different residual correlations ($\rho_e$ = 0.2, 0.3, 0.4, and 0.5), assessed by causal-variant PIP, CS size, CS coverage, CS FDR, and active-cell-type power. Error bars indicate 95% confidence intervals.

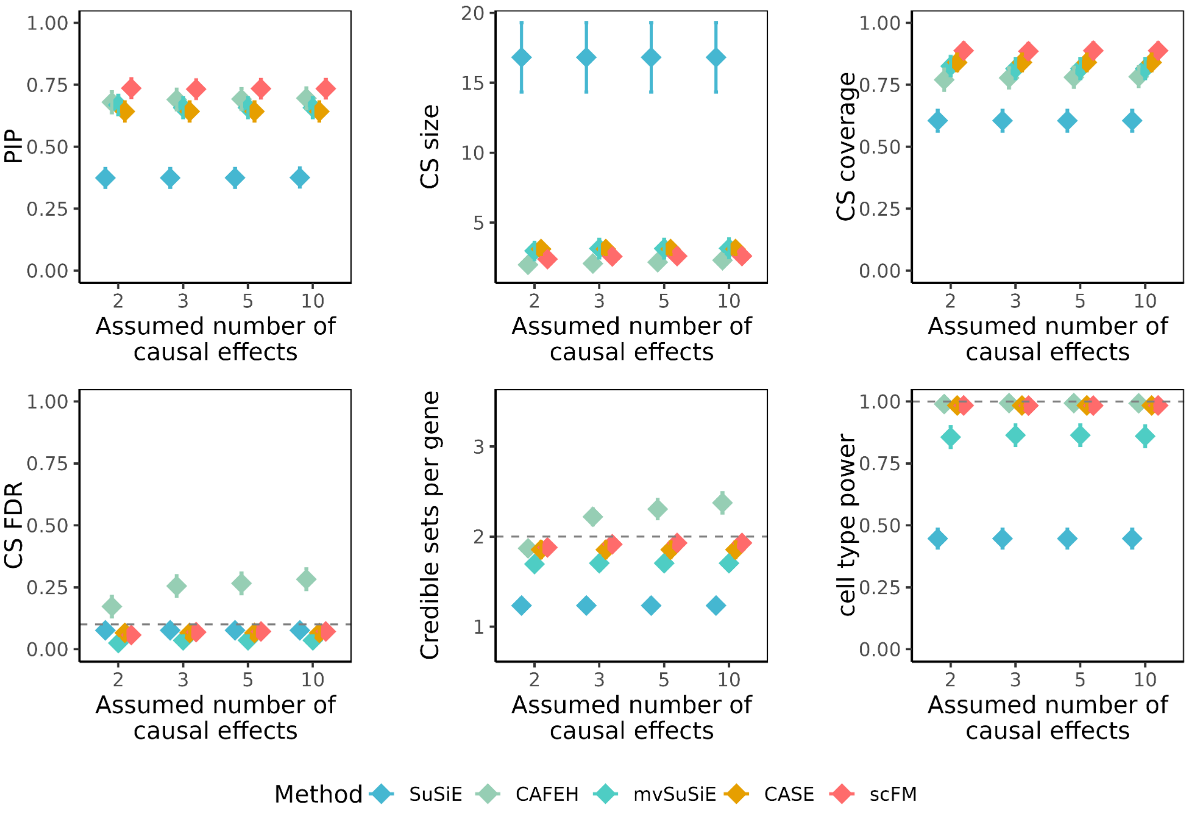


**Fig. S9: Performance of fine-mapping methods under misspecification of the number of causal effects in simulations.**

Performance of SuSiE, CAFEH, mvSuSiE, and scFM when the true number of causal effects was fixed at $L = 2$ and the maximum number of inferred effects was varied ($L$ = 2, 3, 5 and 10 (default)), assessed by causal-variant PIP, CS size, CS coverage, and CS FDR. CASE results are shown for comparison, although the maximum number of causal effects cannot be specified for this method. Error bars indicate 95% confidence intervals.

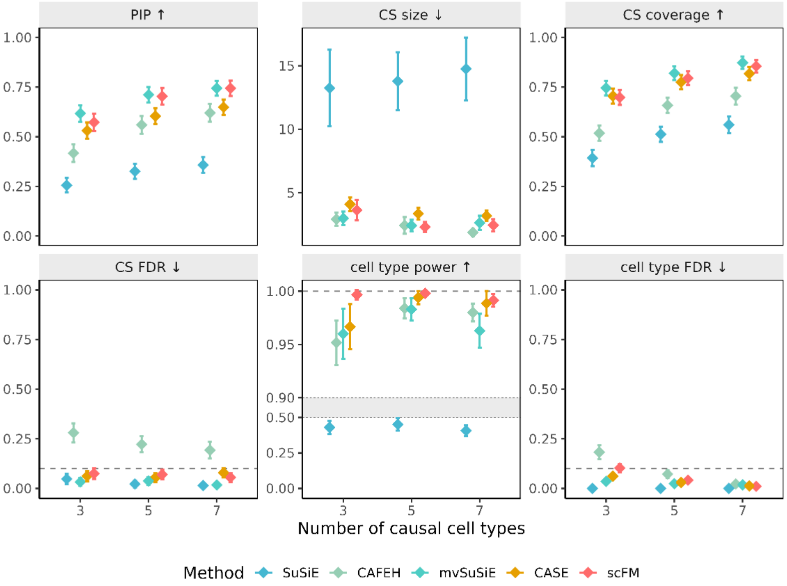


**Fig. S10: Performance of fine-mapping methods under partial sharing in simulations, with a zoomed-in view of active-cell-type power.**

Performance of SuSiE, CAFEH, mvSuSiE, CASE, and scFM across increasing numbers of active cell types ($c$ = 3-7 out of $K$ = 9, the same as main fig. 3B), assessed by causal-variant PIP, CS size, CS coverage, CS FDR, and active-cell-type power and FDR, as in **Fig. 3B**, but with a narrower y-axis range for active-cell-type power to better visualize differences between methods. Error bars indicate 95% confidence intervals.

.

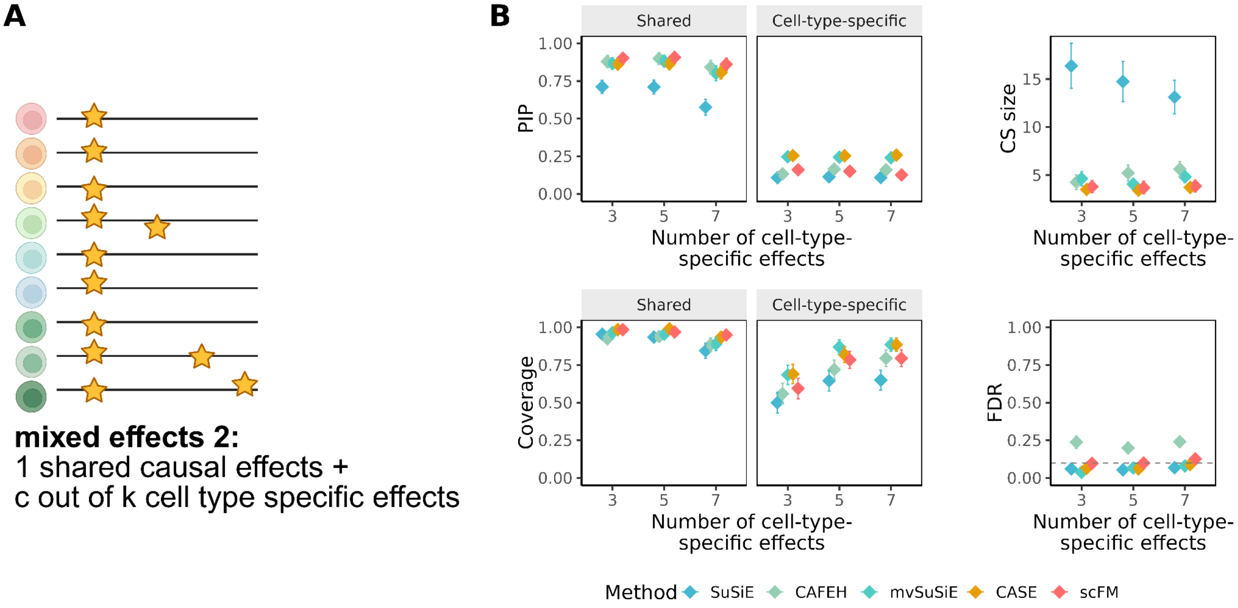


**Fig. S11: Performance of fine-mapping methods under mixed shared and partially distributed cell-type-specific effects in simulations.**

**(A)** Simulation with one causal eQTL shared across all $K = 9$ cell types and $c$ cell-type-specific causal eQTLs, each active in a different cell type, with $c$ varying from three to seven. **(B)** Performance of SuSiE, CAFEH, mvSuSiE, CASE, and scFM across increasing numbers of cell-type-specific effects, assessed by causal-variant PIP, CS size, CS coverage, and CS FDR. PIP and CS coverage were evaluated separately for shared and cell-type-specific effects. Active-cell-type power and FDR were not evaluated because all cell types contained causal effects, with different active-cell-type patterns across CSs. Error bars indicate 95% confidence intervals. Upward and downward arrows indicate the direction of better performance.

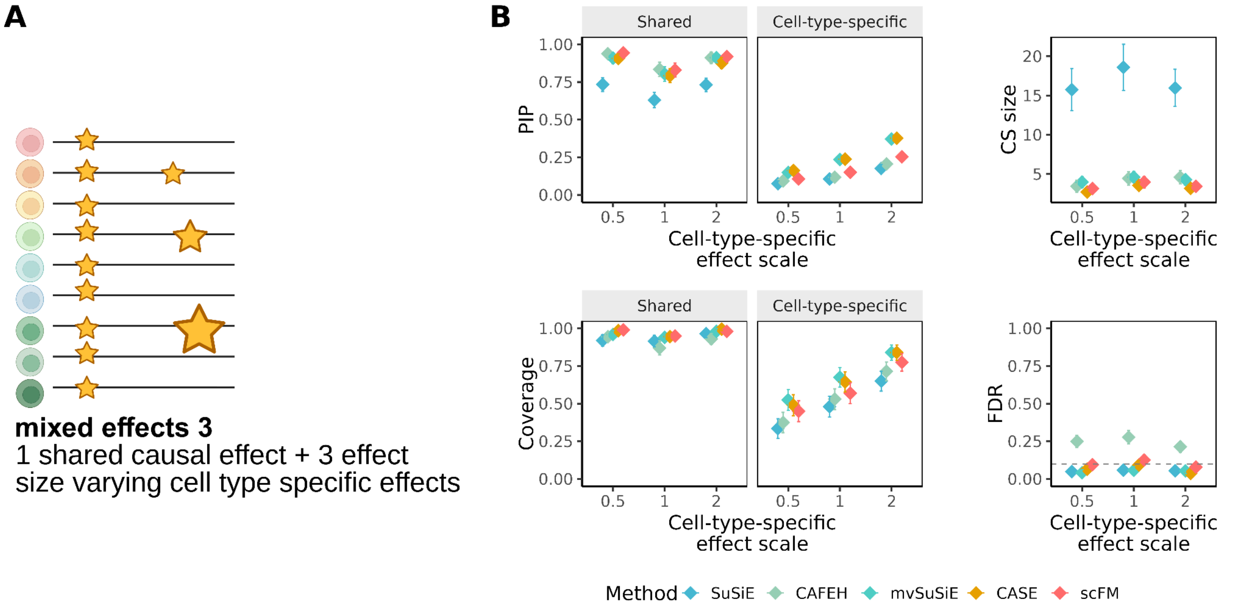


**Fig. S12: Performance of fine-mapping methods under mixed effects with varying cell-type-specific effect sizes in simulations.**

**(A)** Simulation with one causal eQTL shared across all $K = 9$ cell types, and three cell-type-specific causal eQTLs with varying effect sizes. **(B)** Performance of SuSiE, CAFEH, mvSuSiE, and scFM across increasing cell-type-specific effect sizes, assessed by causal-variant PIP, CS size, CS coverage, and CS FDR. PIP and CS coverage were evaluated separately for shared and cell-type-specific effects. Active-cell-type power and FDR were not evaluated because all cell types contained causal effects, with different active-cell-type patterns across CSs. Error bars indicate 95% confidence intervals. Upward and downward arrows indicate the direction of better performance.

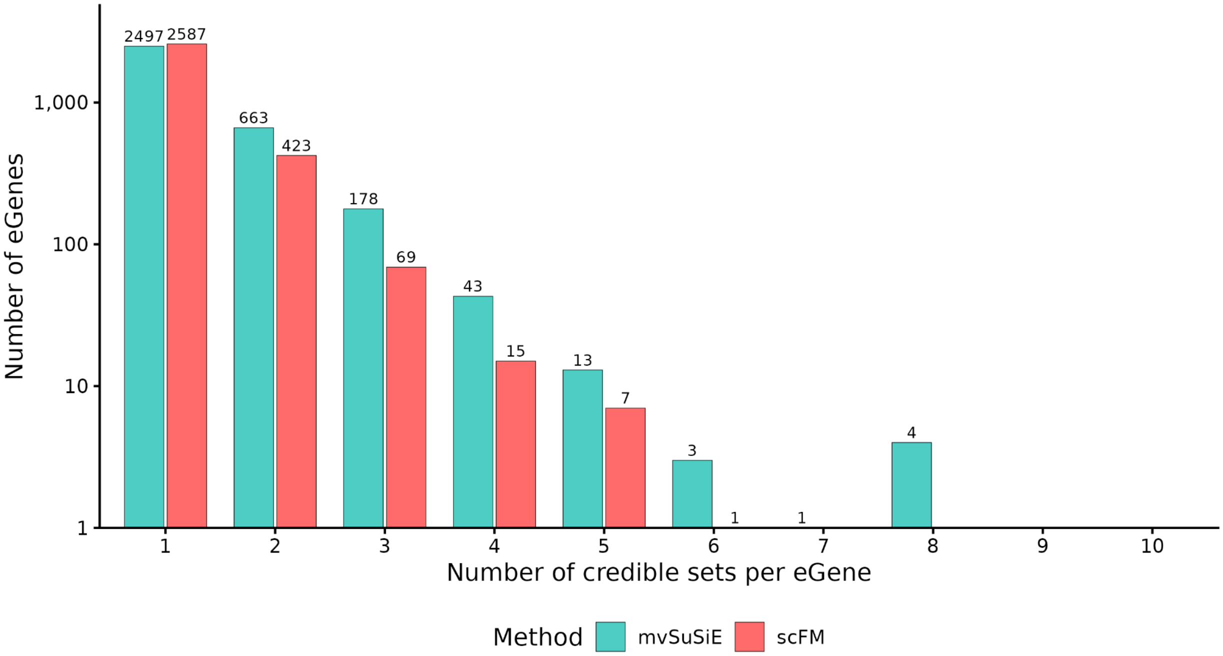


**Fig. S13: Distribution of the number of CSs per eGene in OneK1K.**

Number of eGenes with increasing numbers of CSs identified by scFM and mvSuSiE. The y-axis is shown on a logarithmic scale.

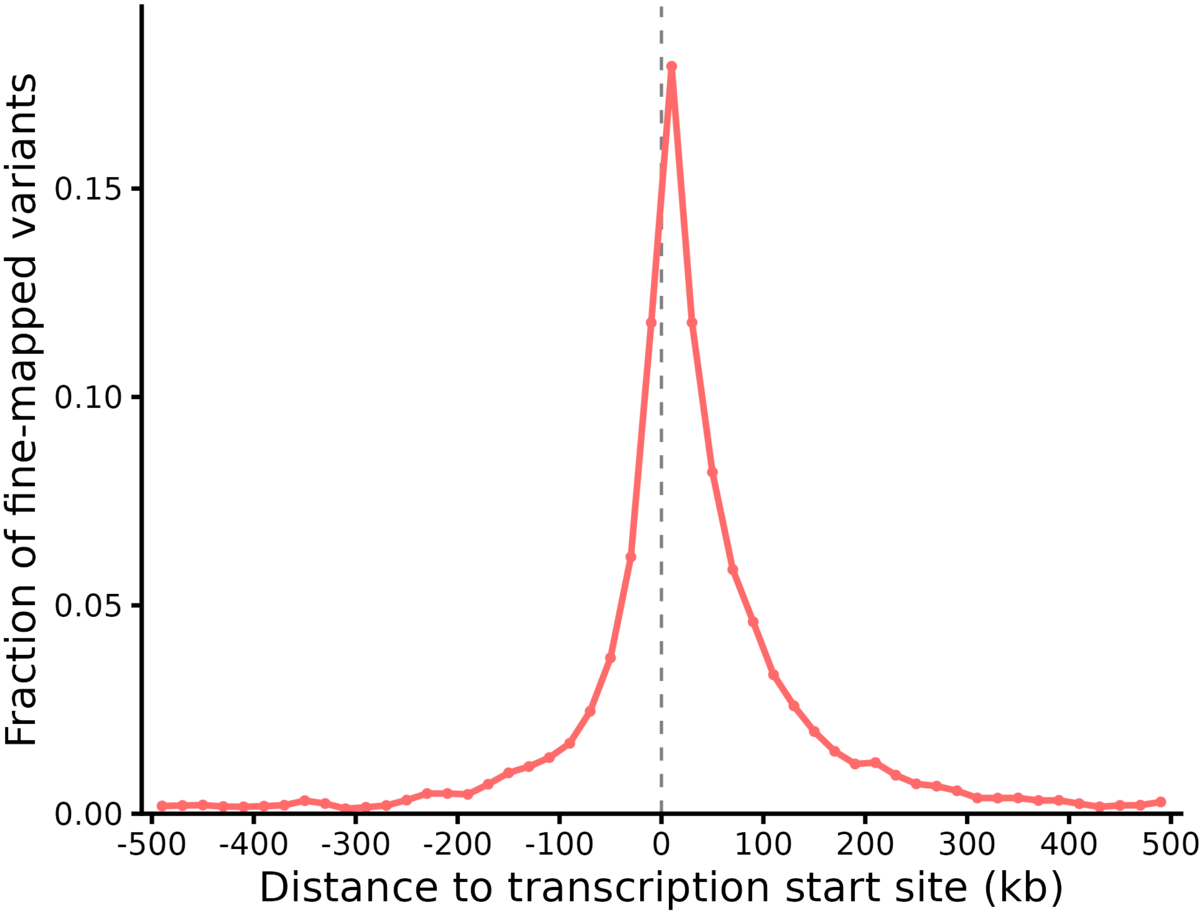


**Fig. S14: scFM fine-mapped variants concentrate near the transcription start site.**

Distribution of scFM credible-set variants by signed distance to the transcription start site of their eGene. Negative distances are upstream and positive distances are downstream, relative to the direction of transcription. Variants were counted in 20 kb bins from −500 kb to +500 kb, and each point shows the fraction of variants in that bin, plotted at the bin midpoint. The dashed line marks the transcription start site. The figure includes 91,753 variants within ±500 kb of the transcription start site from the credible sets of 3,102 eGenes, with no posterior inclusion probability threshold. The 0–20 kb downstream bin holds the largest share (18%), 30% of variants lie within 20 kb of the transcription start site, and 66% are downstream.

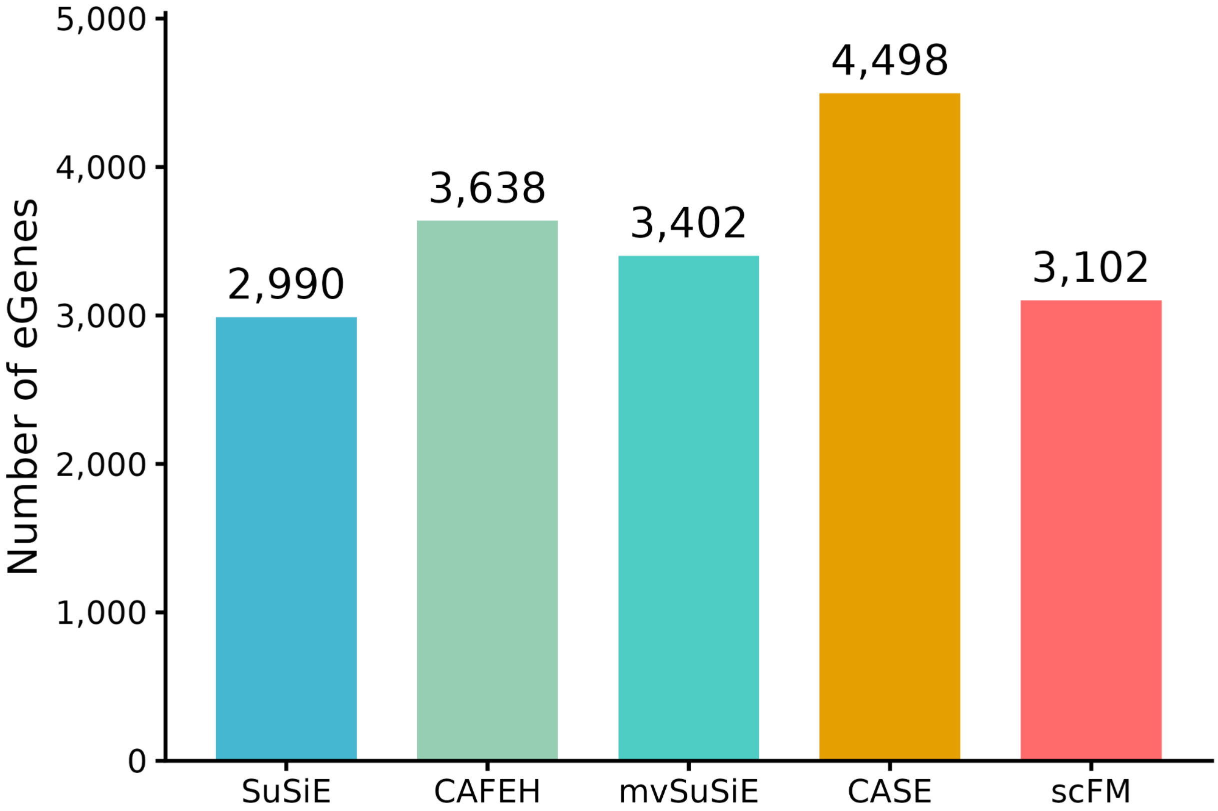


**Fig. S15: Comparison of eGene discovery across fine-mapping methods in OneK1K.**

Number of eGenes identified by SuSiE, CAFEH, mvSuSiE, CASE, and scFM across nine immune cell types. An eGene was defined as a gene with at least one reported CS. CAFEH and CASE identified substantially more eGenes than the other methods, consistent with their elevated CS false discovery rates (FDRs) and false-positive rates in simulations.

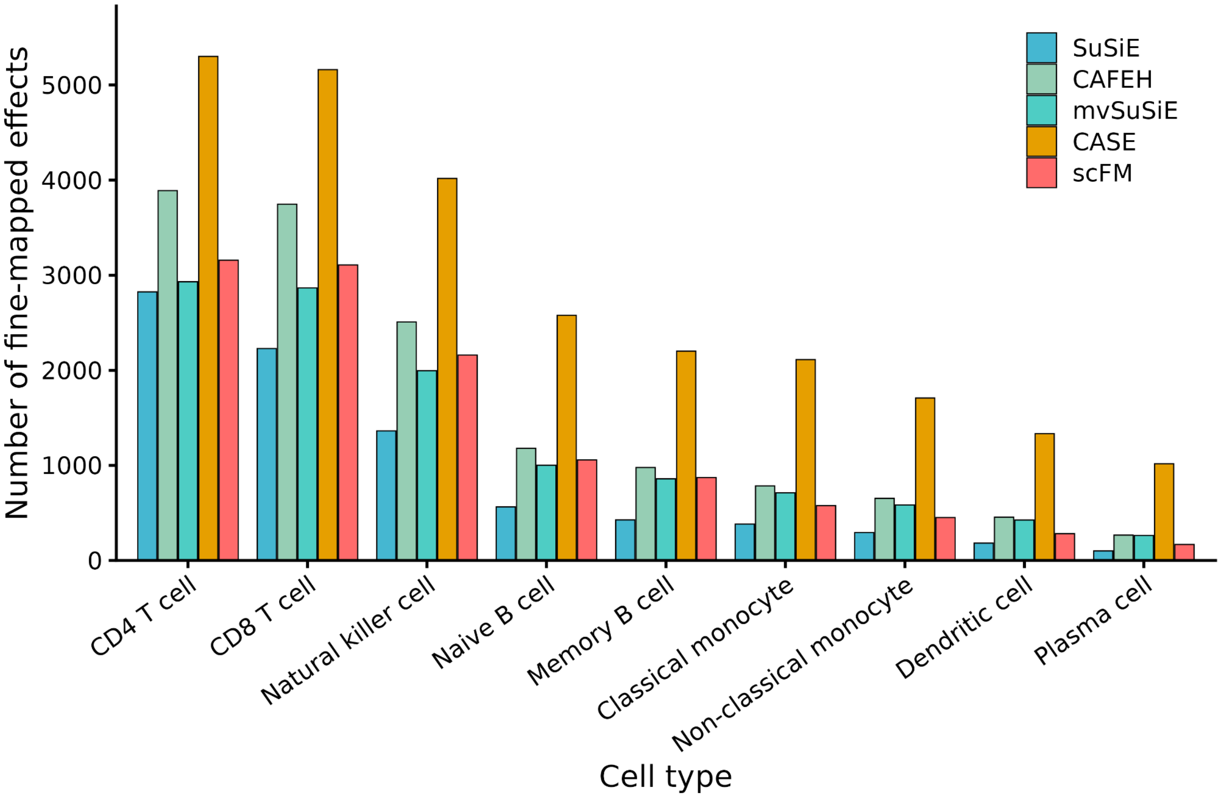


**Fig. S16: Comparison of fine-mapped eQTL effects across methods in OneK1K.**

Number of fine-mapped eQTL effects identified by SuSiE, CAFEH, mvSuSiE, CASE, and scFM in each of the nine immune cell types. CAFEH and CASE identified more effects than the other methods across all cell types, consistent with their elevated CS false discovery rates (FDRs) and false-positive rates in simulations.

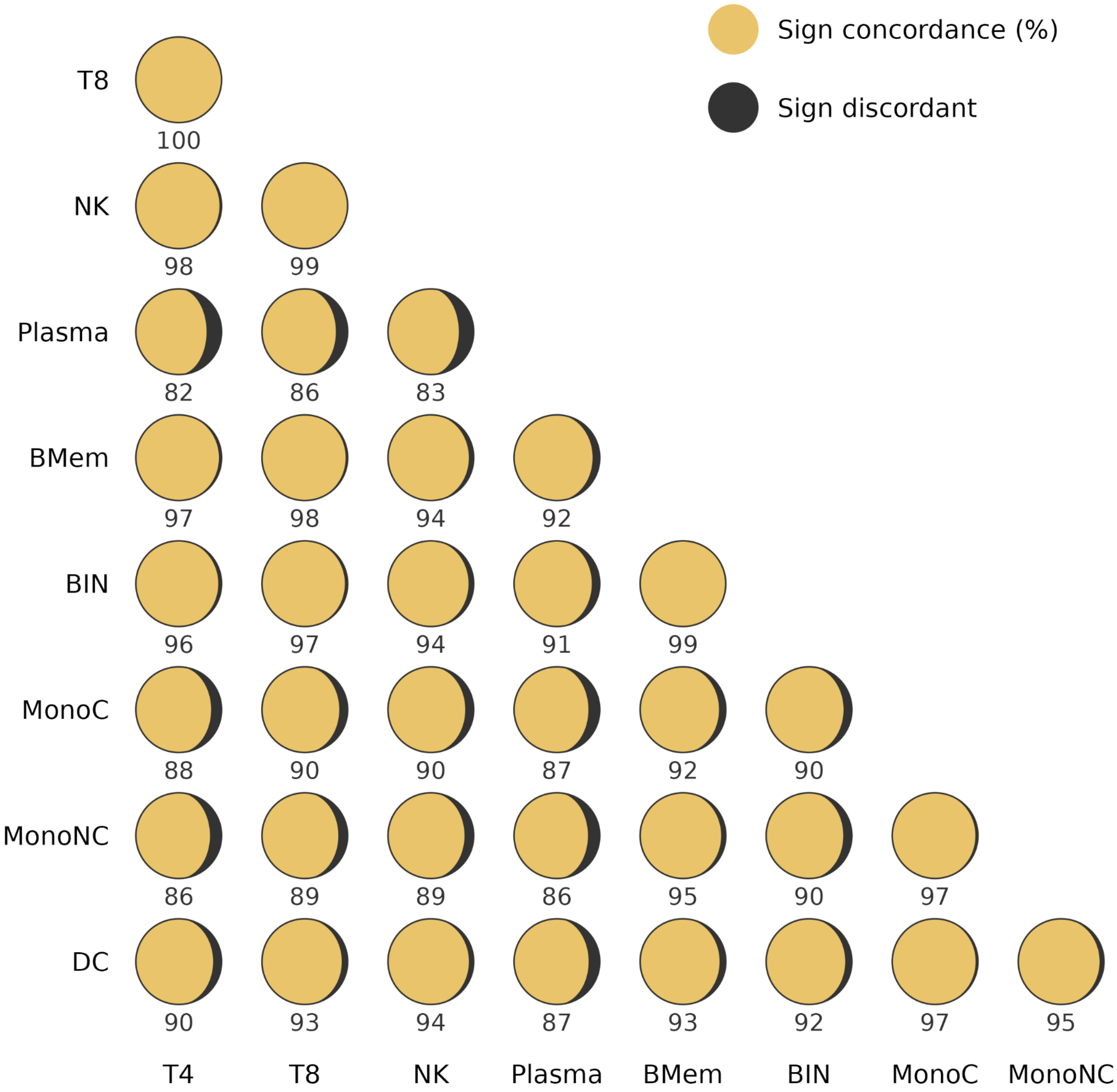


**Fig S17. Directional concordance of shared regulatory effects across immune cell types.** For each pair of cell types, circles show the proportion of fine-mapped effects inferred by scFM to be active in both cell types that exhibit concordant (yellow) or discordant (black) effect directions. Numbers below circles indicate the percentage of effects with concordant directions.

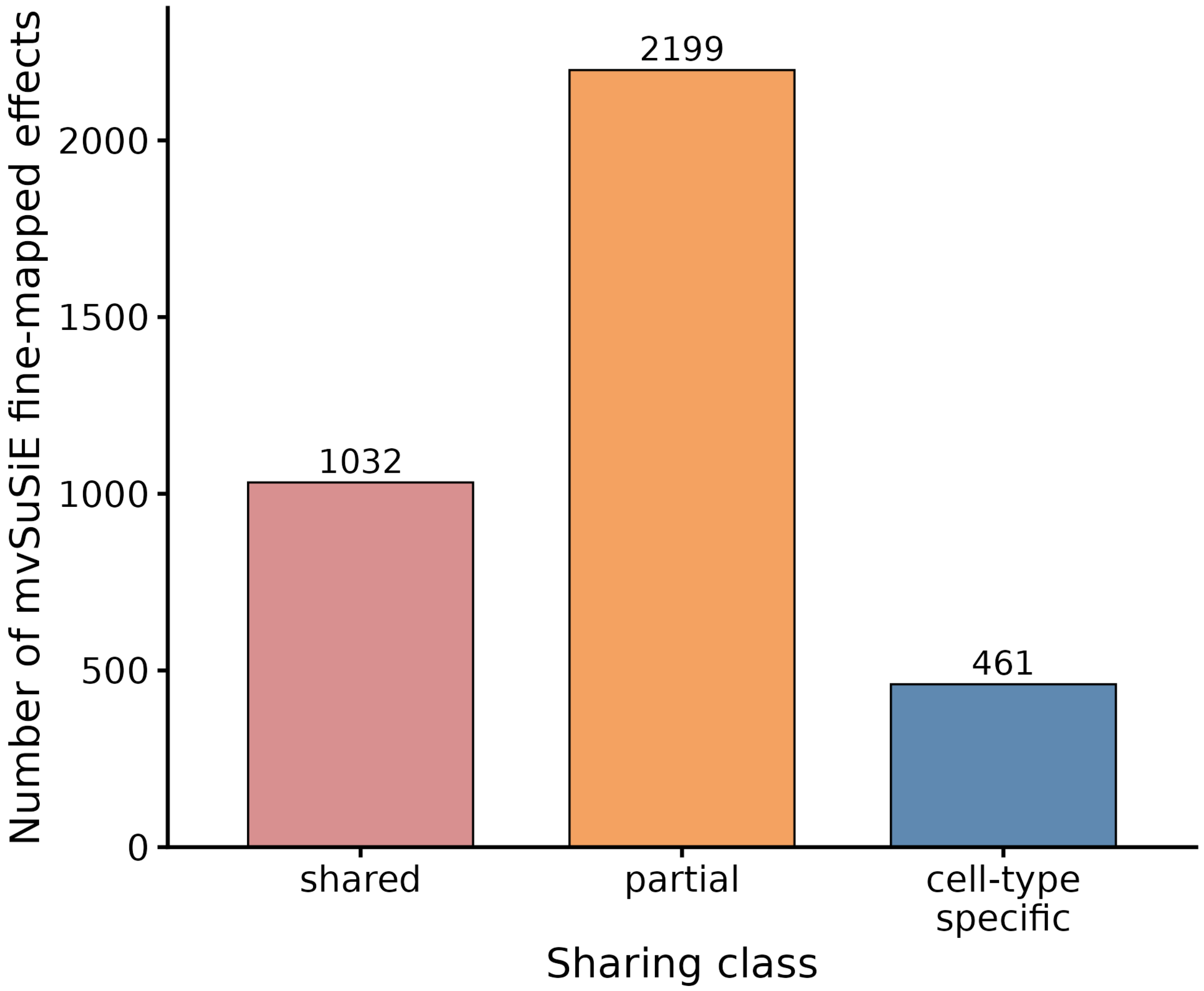


**Fig S18. Effect sharing patterns of mvSuSiE.** Number of fine-mapped causal effects classified as fully shared (active in all expressed cell types), partially shared, or cell-type-specific (active in a single cell type).

.

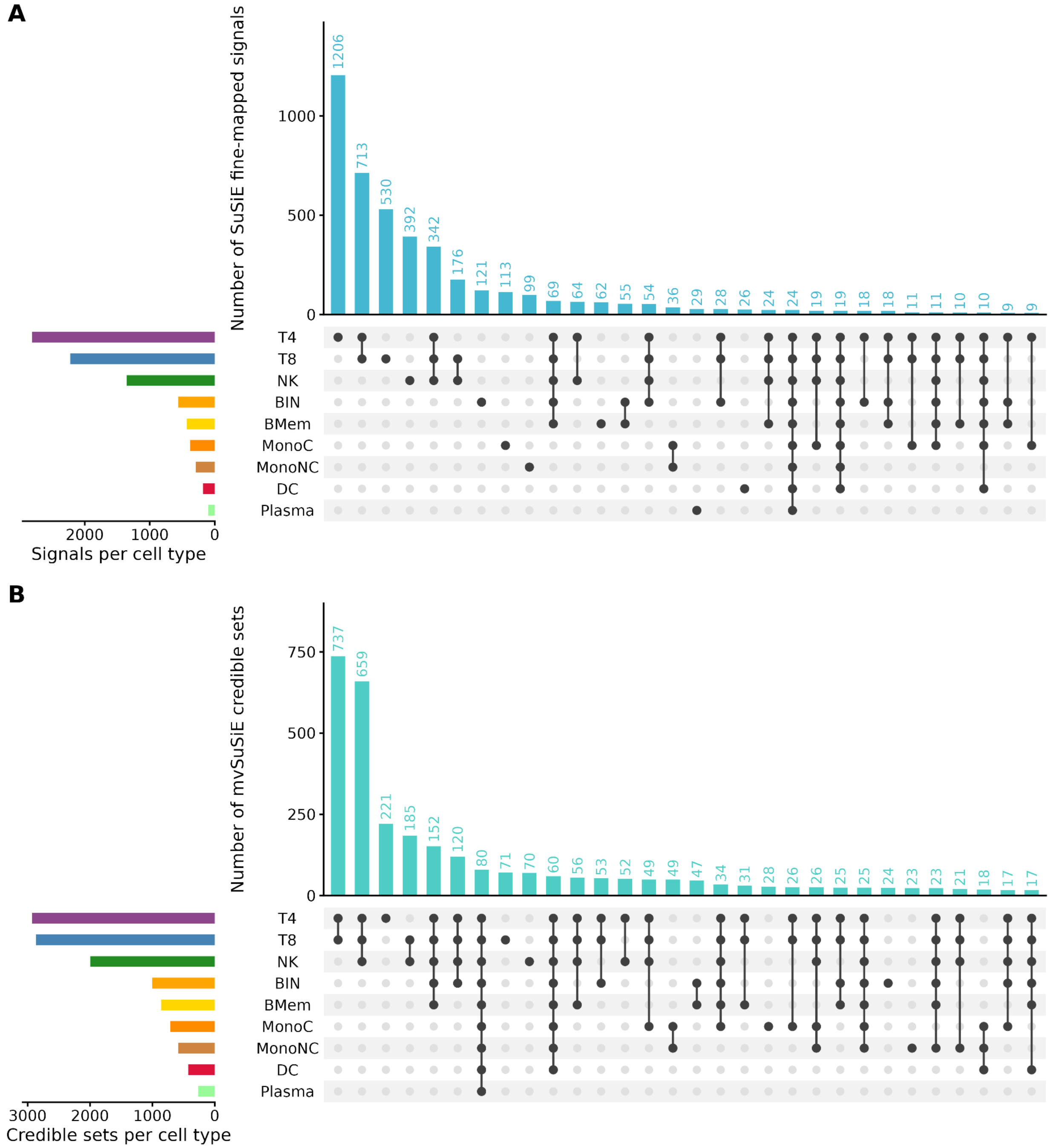


**Fig S19: Upset plot for SuSiE and mvSuSiE. Cell-type sharing of fine-mapped effects, shown as in Figure 6B.** (A) SuSiE signals (4,302; credible sets from different cell types merged when they share a SNP). (B) mvSuSiE credible sets, active in a cell type at local false sign rate $\leq 0.01$ (3,692). Credible sets with no active cell type are excluded. Vertical bars show the 30 most frequent combinations; horizontal bars show the total number of credible sets per cell type.

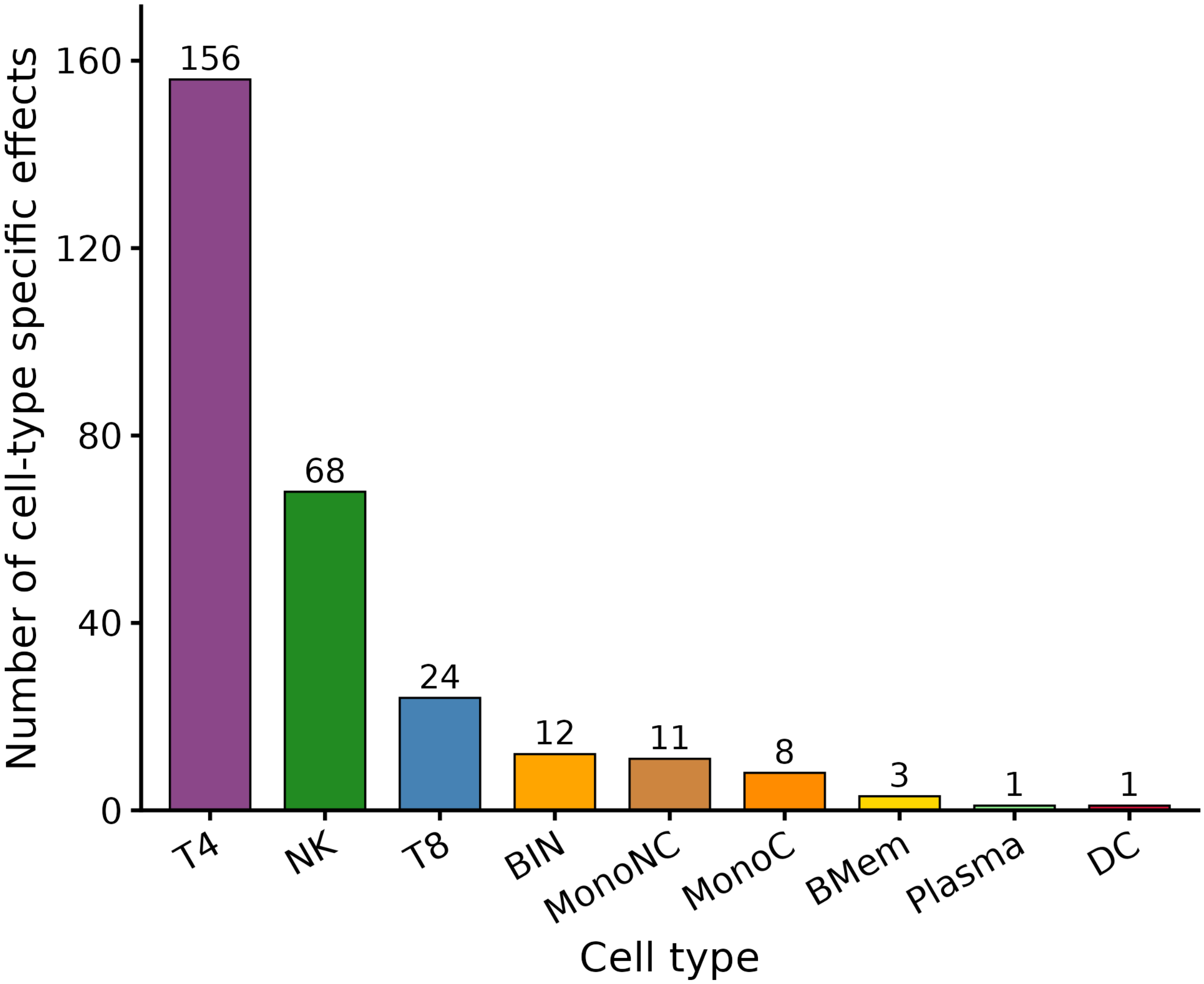


**Fig S20: Number of cell-type-specific effects identified by scFM in each of the nine immune cell types.**

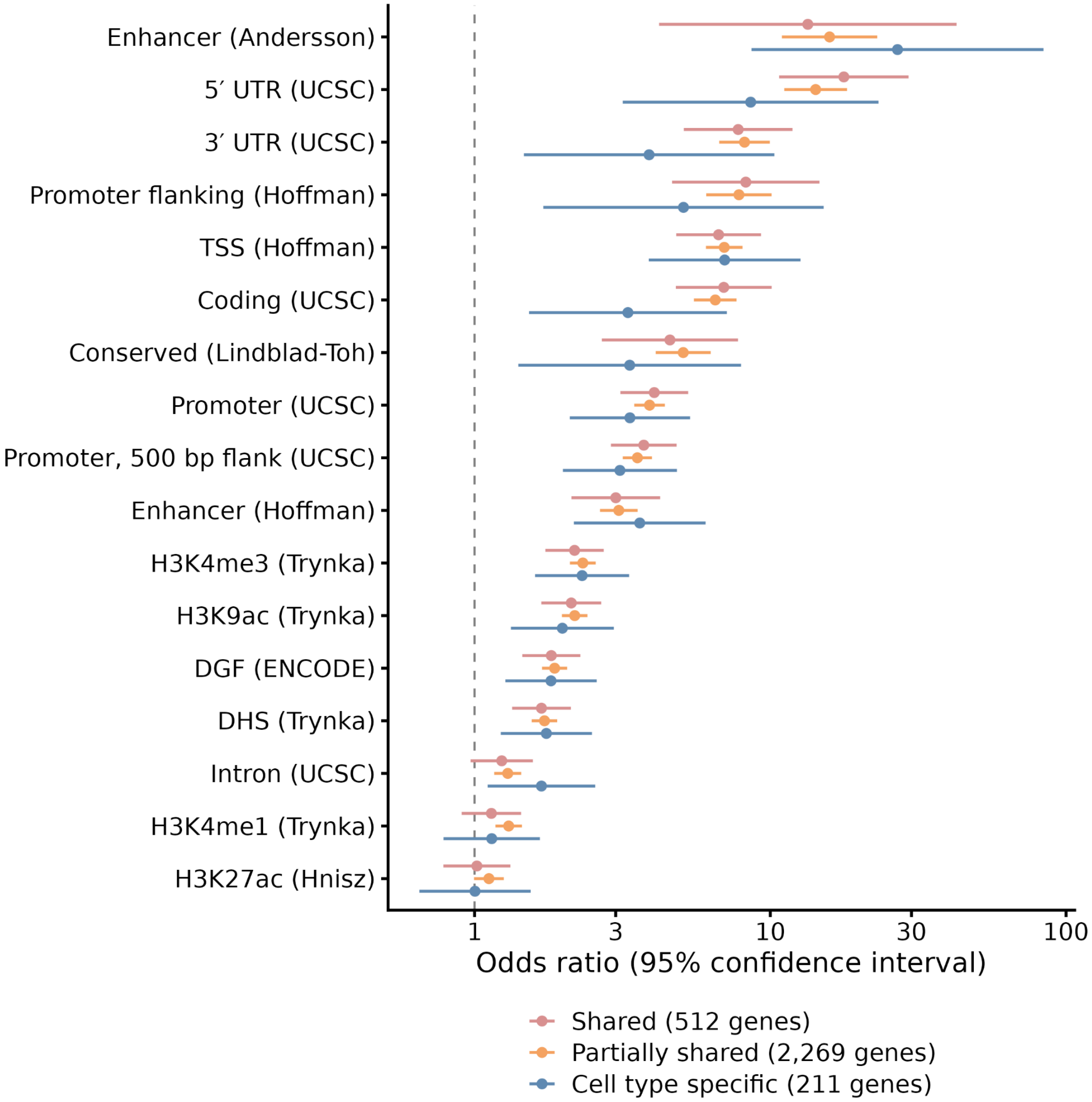


**Fig. S21: Functional enrichment of scFM fine-mapped variants by cell type sharing class.**

Odds ratios for enrichment of scFM PIPs across 17 functional genomic annotations, stratified by cell-type sharing class. Genes were classified as fully shared (512 genes), partially shared (2,269 genes), or cell-type-specific (211 genes) based on the active-cell-type assignments of their CSs. Genes with CSs belonging to multiple sharing classes (100 genes) were excluded. No significant differences in enrichment were observed between sharing classes for any annotation. Error bars indicate 95% confidence intervals. The dashed vertical line indicates an odds ratio of 1.

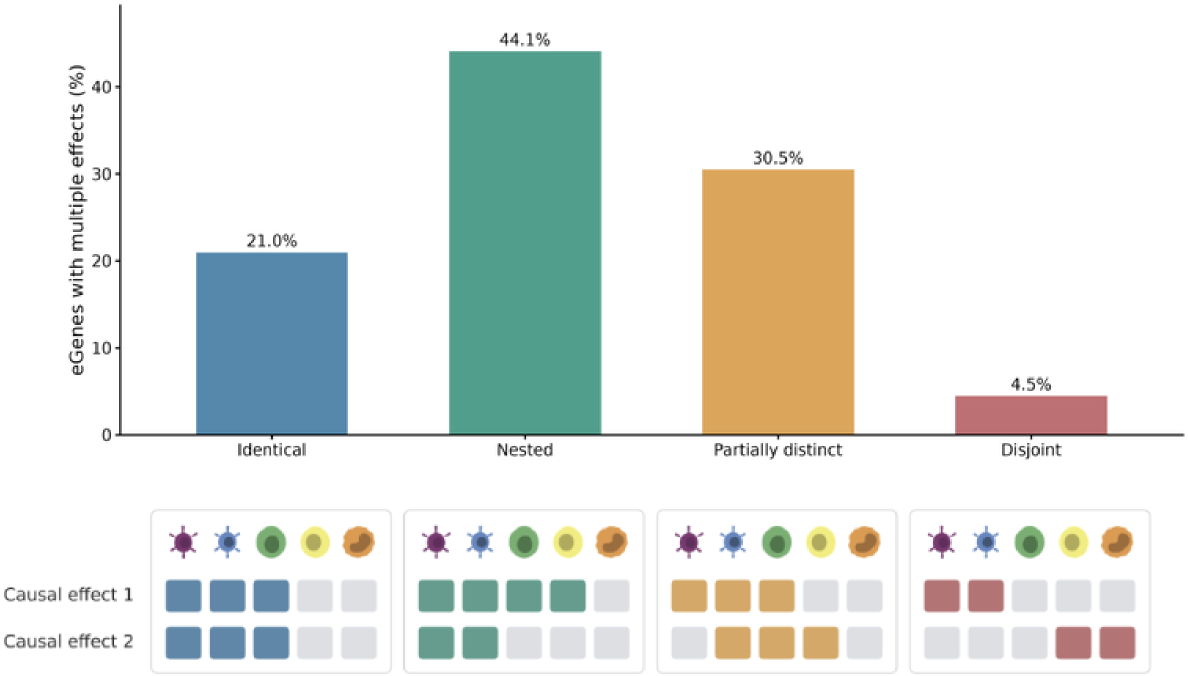


**Fig. S22: Cellular sharing patterns of independent regulatory effects targeting the same gene.** Proportion of the eGenes with multiple fine-mapped effects classified into four categories based on their active-cell-type assignments: identical (effects active in the same cell types), nested (one effect active in a subset of the cell types affected by the other), partially distinct (overlapping but non-nested active-cell-type assignments), and disjoint (effects active in non-overlapping cell types). For genes with more than two CSs, we considered only the two primary CSs. Schematic illustrations below each category show representative sharing patterns, with colored and gray squares indicating active and inactive cell types, respectively.

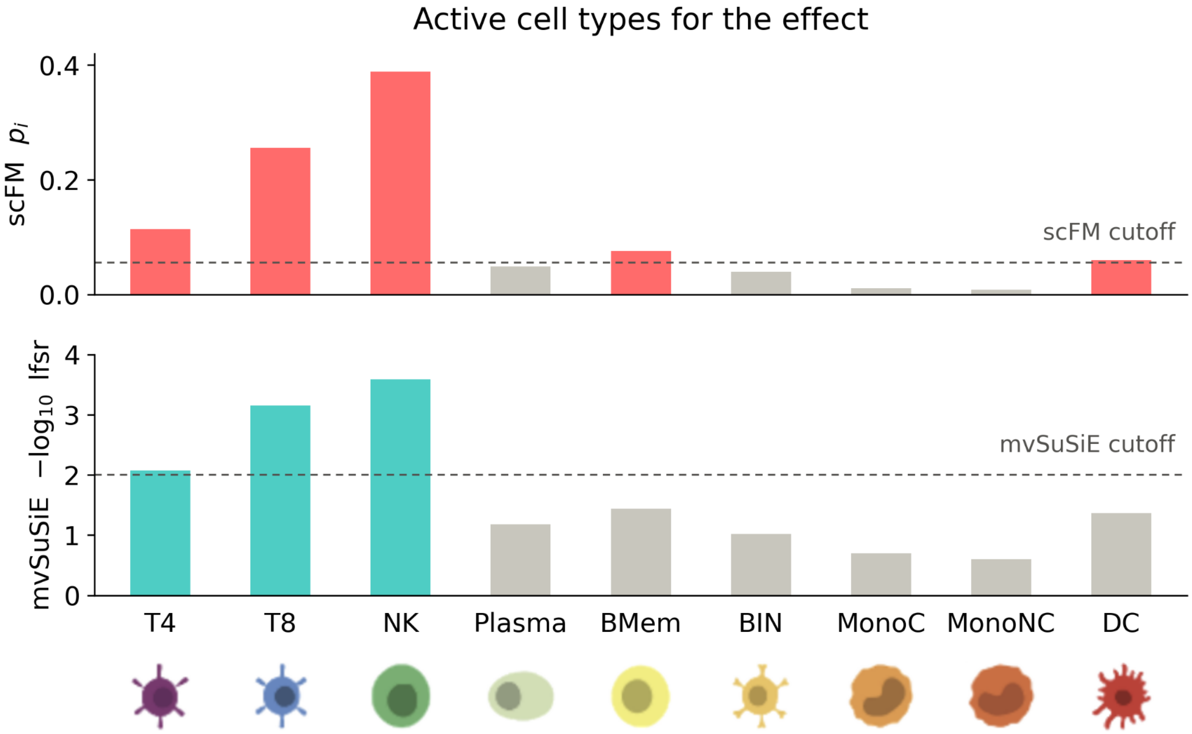


**Fig. S23: Active cell types assigned to the PTPN2 effect at rs559406 by scFM and mvSuSiE.** Top, scFM share of the effect in each cell type ($p_i$); the dashed line is the cutoff 1/(2k), k = 9. Bottom, mvSuSiE $-log_{10} lfsr$ (local false sign rate) ; the dashed line is 2 for $lfsr = 0.01$ cutoff. scFM assigns the effect to five cell types and mvSuSiE to three.
