## Supplementary Notes 2-4 (scFM Method Details) for "Joint fine-mapping of single-cell eQTLs resolves disease-relevant regulatory sharing"

#### Quantify scFM statistics

See Materials and methods (“Computing PIP and credible sets” and “Active-cell-type inference”) in the scFM manuscript for the definitions of joint PIPs and 90% credible sets and for the procedure used to identify active cell types.

### Supplementary notes 3

#### Detailed simulation procedures

##### Simulating genotypes

To construct the simulation baseline, 200 genes were randomly selected from the GENCODE (v19, GRCh37) annotation file [14]. For each gene, we extracted cis-SNPs within a 500-kb window surrounding the transcription start site (TSS) and transcription end site (TES) using European samples from the 1000 Genomes Project [15,16]. Quality control was performed using PLINK2: genes with fewer than 100 cis-SNPs were excluded, and variants were filtered out if they exhibited a minor allele frequency (MAF) $\leq 0.01$ or a Hardy-Weinberg equilibrium (HWE) p-value $\leq 10^{-5}$. Finally, linkage disequilibrium (LD) matrices were calculated to simulate realistic genotype profiles.

##### Simulations under the model

We simulated phenotypes across a spectrum of cell-type counts ranging from 5 to 13 to reflect typical single-cell RNA-seq experimental settings. Our baseline setup consisted of 600 individuals, 2 causal variants, a genetic correlation ($\rho g$) of 0.8, a residual correlation ($\rho e$) of 0.1, and a heritability ($h^2 g$) of 0.05. Model performance was evaluated based on the posterior inclusion probability (PIP) at true causal variants, 90% credible set size, and empirical coverage (calibration).

#### Simulations under model misspecification

Misspecification of cell-type numbers

Scenario 1: Combination of shared causal and cell-type-specific effects

We generated one shared causal effect alongside $k$ cell-type-specific effects to capture the joint influence of shared promoter activity and cell-type-specific enhancer regulation on target gene expression.

Scenario 2: Partially shared causal effects across cell types

We simulated two causal variants with regulatory effects shared across a subset $c$ of the total $k$ cell types (where $c < k$).

To systematically evaluate robustness, phenotypes were simulated across a comprehensive parameter grid: sample size $N \in \{200, 400, 600, 800\}$, number of cell types $k \in \{7, 9, 11, 13\}$, number of causal variants $L \in \{2, 3\}$, genetic correlation $\rho_g \in \{0.5, 0.6, 0.7, 0.8, 0.9\}$, residual correlation $\rho_e \in \{0.1, 0.2, 0.3, 0.4, 0.5\}$, and heritability $h_{2g} \in \{0.01, 0.03, 0.05, 0.07\}$. The representative baseline parameter setup was specified as $N = 600$, $L = 2$, $k = 11$, $\rho_g = 0.8$, $\rho_e = 0.4$, and $h_{2g} = 0.05$. Model performance was benchmarked across all simulation conditions.

We benchmarked scFM against standard fine-mapping frameworks, including Cafeh, SuSiE, and mvSuSiE. Cafeh models causal effects independently across traits (cell types). SuSiE was applied independently to each cell type followed by meta-analysis, ignoring inter-cell-type correlation structures. mvSuSiE extends SuSiE to multivariate settings by accounting for shared genetic architectures. Although mvSuSiE supports data-driven prior covariance estimation via mashr [29], genome-wide sharing estimation is poorly suited for gene-centric fine-mapping; we therefore evaluated mvSuSiE using a fixed prior correlation matrix.

### Supplementary notes 4

#### scFM’s difference from mvSuSiE

Although scFM shares the same underlying base model as mvSuSiE, it differs in prior variance specification to accommodate distinct application settings. Below, we detail the specific differences in prior covariance parameterization and estimation implemented in our software.

In mvSuSiE, the prior covariance matrix is specified via the *prior_variance* argument as follows:

**Argument specification:**

**prior_variance**

Can be either (1) a vector of length L, or a scalar, for scaled prior variance when Y is univariate (which should then be equivalent to susie); or (2) a matrix for a simple multivariate regression; or (3) a mixture prior from create_mixture_prior.

Because our objective is to estimate prior effect covariance across diverse cell types under the assumption of extensive effect sharing, we contrast our prior covariance formulation directly with mvSuSiE mode (2).

#### Prior effect covariance specification in mvSuSiE mode (2)

When setting *prior_variance* = $U$, mvSuSiE models the prior distribution for each single effect $b\ell$ as:

$$b\ell, j \sim N(0, s\ell \cdot U)$$

where $U$ denotes a fixed, user-specified $R \times R$ covariance matrix and $S_\ell \in R^+$ represents a scalar estimated independently for each effect.

#### Prior effect covariance updates in scFM

$$\mathbf{C}_\ell = \sum_{j=1}^{p} \alpha_{\ell,j} \left( \tilde{\mathbf{C}}_{\ell,j} + \tilde{\mu}_{\ell,j} \tilde{\mu}_{\ell,j}^{\top} \right)$$

In contrast, scFM updates the complete covariance matrix $C_\ell$ via the M-step of the Expectation-Maximization (EM) algorithm, as described in Section 2.3.2.

In summary, the key methodological distinctions between scFM and mvSuSiE are summarized below:

| | scFM | mvSuSiE mode (2) |
| --- | --- | --- |
| Prior form | $C_l$ is a full k×k matrix, one per effect $l$ | Single R×R matrix $U$ shared across all L effects |
| Update mechanism | Closed form EM update | Scalar scaling of fixed $U$ |
| What’s estimated | Full covariance matrix | Scalar multiplier on a pre-specificed $U$ |
| Per-effect flexibility | Each effect $l$ gets its own $C_l$ | All effects share the same scaled $U$ |

The principal distinction lies in covariance flexibility: whereas mvSuSiE constrains $U$ to a fixed structure scaled by a scalar multiplier, scFM directly estimates a full covariance matrix $C_\ell$ for each single effect $\ell$. As a result, mvSuSiE mode (2) cannot capture heterogeneous architectures in which effect $\ell = 1$ exhibits shared effects across specific cell types while effect $\ell = 2$ remains cell-type-specific. By estimating $C_\ell$ independently per effect, scFM accommodates distinct regulatory patterns, accounting for its superior performance under complex simulation scenarios.
