## Supplementary Note 1 (scFM Method Derivation) for "Joint fine-mapping of single-cell eQTLs resolves disease-relevant regulatory sharing"



**Abstract**

Keys: Substitute by definitions, until the very end, take expectation - factor expectation when independent


#### 1 Intro

Let $\mathbf{Y} = [\mathbf{y}_1, \ldots, \mathbf{y}_k]$ be the $n \times k$ matrix of transformed pseudo-bulk gene expression of a focal gene across $k$ cell types. We model the relationship between *cis*-genetic variation at $n \times p$ genotype matrix $\mathbf{X}$ and $p \times k$ sparse effect matrix $\mathbf{B}$ as,

$$\mathbf{Y} \mid \mathbf{X}, \mathbf{B} \sim \mathcal{MN}_{n,k}(\mathbf{X}\mathbf{B}, \mathbf{I}_n, \boldsymbol{\Sigma})$$

where $\boldsymbol{\Sigma}$ is the $k \times k$ environmental covariance across residuals for each observation

$$\mathbf{B} = \sum_{\ell=1}^{L} \boldsymbol{\gamma}_\ell \boldsymbol{\beta}_\ell^\intercal$$

where $\boldsymbol{\beta}_\ell \in \mathbb{R}^{k \times 1}$ is the cis-MolQTL effects and $\boldsymbol{\gamma}_\ell$ is a binary indicator vector with only one non-zero entry specifying which single SNP is the shared cis-molQTL for the $l^{th}$ effect while allowing cell type-specific effect size.

$$\begin{aligned}
\boldsymbol{\gamma}_\ell &\sim \text{Multi}(1, \boldsymbol{\pi}) \\
\boldsymbol{\beta}_\ell &\sim \mathcal{N}(0, \mathbf{C}_\ell)
\end{aligned}$$

We model $\boldsymbol{\gamma}_\ell$ following $\text{Multi}(1, \pi)$, $\boldsymbol{\pi}$ is the prior probability of a variant to be selected, and $\mathbf{C}_\ell$ is the $k \times k$ prior effect-size covariance for the $\ell$th effect.

Here we derive some helpful terms for the computation later.

The *complete-data* log likelihood is,

$$\log \mathcal{L}(\boldsymbol{\Theta} \mid \text{Data}) = \log \mathcal{MN}_{n,k}(\mathbf{X}\mathbf{B}, \mathbf{I}_n, \boldsymbol{\Sigma}) + \sum_{\ell=1}^{L} \log \text{Multi}(\boldsymbol{\gamma}_\ell \mid 1, \boldsymbol{\pi}) + \sum_{\ell=1}^{L} \log \mathcal{N}(\boldsymbol{\beta}_\ell \mid 0, \mathbf{C}_\ell),$$

where $\boldsymbol{\Theta} = \boldsymbol{\Sigma}, \{\boldsymbol{\gamma}_\ell, \boldsymbol{\beta}_\ell\}_{\ell=1}^{L}$ and,

$$\begin{aligned}
\log \mathcal{MN}_{n,k}(\mathbf{Y} \mid \mathbf{X}\mathbf{B}, \mathbf{I}_n, \boldsymbol{\Sigma}) &= -\frac{k}{2} \log(2\pi) - \frac{n}{2} \log |\boldsymbol{\Sigma}| - \frac{1}{2} \text{tr}\left[\boldsymbol{\Sigma}^{-1} (\mathbf{Y} - \mathbf{X}\mathbf{B})^\intercal (\mathbf{Y} - \mathbf{X}\mathbf{B})\right] \\
\log \text{Multi}(\boldsymbol{\gamma}_\ell \mid 1, \boldsymbol{\pi}) &= \sum_{j=1}^{p} \boldsymbol{\gamma}_{\ell,j} \log \boldsymbol{\pi}_j \\
\log \mathcal{N}(\boldsymbol{\beta}_\ell \mid 0, \mathbf{C}_\ell) &= -\frac{p}{2} \log |\mathbf{C}_\ell| - \frac{1}{2} \boldsymbol{\beta}_\ell^\intercal \mathbf{C}_\ell^{-1} \boldsymbol{\beta}_\ell.
\end{aligned}$$

### 2 Inference

#### 2.1 Variational Approximation and Parameters

We assume the approximate posterior factorizes as,

$$Q(\mathbf{B}) = \prod_{\ell=1}^{L} Q(\boldsymbol{\gamma}_\ell, \boldsymbol{\beta}_\ell) = \prod_{\ell=1}^{L} Q(\boldsymbol{\beta}_\ell \mid \boldsymbol{\gamma}_\ell) Q(\boldsymbol{\gamma}_\ell).$$

To simplify downstream derivations, let $\mathbf{B}_\ell := \boldsymbol{\gamma}_\ell \boldsymbol{\beta}_\ell^\intercal$ and define $\mathbf{R}_\ell := \mathbf{Y} - \mathbf{X}(\sum_{\ell' \neq \ell} \mathbf{B}_{\ell'})$.

$$\begin{aligned}
\log Q(\boldsymbol{\gamma}_\ell, \boldsymbol{\beta}_\ell) &= \mathbb{E}_Q \left[\log \mathcal{L}(\boldsymbol{\Theta} \mid \text{Data}) \mid \boldsymbol{\gamma}_\ell, \boldsymbol{\beta}_\ell\right] \\
&= \mathbb{E}_Q \left[\log \mathcal{MN}_{n,k}(\mathbf{Y} \mid \mathbf{XB}, \mathbf{I}_n, \boldsymbol{\Sigma}) + \log \text{Multi}(\boldsymbol{\gamma}_\ell \mid 1, \boldsymbol{\pi}) + \log \mathcal{N}(\boldsymbol{\beta}_\ell \mid 0, \mathbf{C}_\ell) \mid \boldsymbol{\gamma}_\ell, \boldsymbol{\beta}_\ell\right] + O(1) \\
&= \mathbb{E}_Q \left[\log \mathcal{MN}_{n,k}(\mathbf{Y} \mid \mathbf{XB}, \mathbf{I}_n, \boldsymbol{\Sigma}) \mid \boldsymbol{\gamma}_\ell, \boldsymbol{\beta}_\ell\right] + \log \text{Multi}(\boldsymbol{\gamma}_{\ell,j} = 1 \mid 1, \boldsymbol{\pi}) + \log \mathcal{N}(\boldsymbol{\beta}_\ell \mid 0, \mathbf{C}_\ell) + O(1) \\
&= -\frac{1}{2} \mathbb{E}_Q \left[\text{tr}\left[\boldsymbol{\Sigma}^{-1}(\mathbf{Y} - \mathbf{XB})^\intercal (\mathbf{Y} - \mathbf{XB})\right] \mid \boldsymbol{\gamma}_\ell, \boldsymbol{\beta}_\ell\right] + \sum_{j=1}^{p} \boldsymbol{\gamma}_{\ell,j} \log \boldsymbol{\pi}_j - \frac{1}{2} \boldsymbol{\beta}_\ell^\intercal \mathbf{C}_\ell^{-1} \boldsymbol{\beta}_\ell + O(1) \\
&= -\frac{1}{2} \mathbb{E}_Q \left[\text{tr}\left[\boldsymbol{\Sigma}^{-1}(\mathbf{R}_\ell - \mathbf{XB}_\ell)^\intercal (\mathbf{R}_\ell - \mathbf{XB}_\ell)\right] \mid \boldsymbol{\gamma}_\ell, \boldsymbol{\beta}_\ell\right] + \sum_{j=1}^{p} \boldsymbol{\gamma}_{\ell,j} \log \boldsymbol{\pi}_j - \frac{1}{2} \boldsymbol{\beta}_\ell^\intercal \mathbf{C}_\ell^{-1} \boldsymbol{\beta}_\ell + O(1) \\
&= -\frac{1}{2} \mathbb{E}_Q \left[\text{tr}\left[\boldsymbol{\Sigma}^{-1}(-2\mathbf{R}_\ell^\intercal \mathbf{XB}_\ell + \mathbf{B}_\ell^\intercal \mathbf{X}^\intercal \mathbf{XB}_\ell)\right] \mid \boldsymbol{\gamma}_\ell, \boldsymbol{\beta}_\ell\right] + \sum_{j=1}^{p} \boldsymbol{\gamma}_{\ell,j} \log \boldsymbol{\pi}_j - \frac{1}{2} \boldsymbol{\beta}_\ell^\intercal \mathbf{C}_\ell^{-1} \boldsymbol{\beta}_\ell + O(1) \\
&= -\frac{1}{2} \text{tr}\left[\boldsymbol{\Sigma}^{-1}(-2\mathbb{E}_Q[\mathbf{R}_\ell]^\intercal \mathbf{XB}_\ell + \mathbf{B}_\ell^\intercal \mathbf{X}^\intercal \mathbf{XB}_\ell)\right] + \sum_{j=1}^{p} \boldsymbol{\gamma}_{\ell,j} \log \boldsymbol{\pi}_j - \frac{1}{2} \boldsymbol{\beta}_\ell^\intercal \mathbf{C}_\ell^{-1} \boldsymbol{\beta}_\ell + O(1) \\
&= -\frac{1}{2} \sum_{j=1}^{p} \boldsymbol{\gamma}_{\ell,j} \text{tr}\left[^{-1}(-2\mathbb{E}_Q[\mathbf{R}_\ell]^\intercal \mathbf{XB}_\ell + \mathbf{B}_\ell^\intercal \mathbf{X}^\intercal \mathbf{XB}_\ell)\right] + \sum_{j=1}^{p} \boldsymbol{\gamma}_{\ell,j} \log \boldsymbol{\pi}_j - \frac{1}{2} \boldsymbol{\beta}_\ell^\intercal \mathbf{C}_\ell^{-1} \boldsymbol{\beta}_\ell + O(1) \\
&= -\frac{1}{2} \sum_{j=1}^{p} \boldsymbol{\gamma}_{\ell,j} \text{tr}\left[\boldsymbol{\Sigma}^{-1}(-2\mathbb{E}_Q[\mathbf{R}_\ell]^\intercal \mathbf{X} \boldsymbol{\gamma}_\ell \boldsymbol{\beta}_\ell^\intercal + \boldsymbol{\beta}_\ell \boldsymbol{\gamma}_\ell^\intercal \mathbf{X}^\intercal \mathbf{X} \boldsymbol{\gamma}_\ell \boldsymbol{\beta}_\ell^\intercal)\right] + \sum_{j=1}^{p} \boldsymbol{\gamma}_{\ell,j} \log \boldsymbol{\pi}_j - \frac{1}{2} \boldsymbol{\beta}_\ell^\intercal \mathbf{C}_\ell^{-1} \boldsymbol{\beta}_\ell + O(1) \\
&= -\frac{1}{2} \sum_{j=1}^{p} \boldsymbol{\gamma}_{\ell,j} \text{tr}\left[\boldsymbol{\Sigma}^{-1}(-2\mathbb{E}_Q[\mathbf{R}_\ell]^\intercal \mathbf{X}_j \boldsymbol{\beta}_\ell^\intercal + \boldsymbol{\beta}_\ell \mathbf{X}_j^\intercal \mathbf{X}_j \boldsymbol{\beta}_\ell^\intercal)\right] + \sum_{j=1}^{p} \boldsymbol{\gamma}_{\ell,j} \log \boldsymbol{\pi}_j - \frac{1}{2} \boldsymbol{\beta}_\ell^\intercal \mathbf{C}_\ell^{-1} \boldsymbol{\beta}_\ell + O(1) \\
&= -\frac{1}{2} \sum_{j=1}^{p} \boldsymbol{\gamma}_{\ell,j} \text{tr}\left[-2\boldsymbol{\Sigma}^{-1} \mathbb{E}_Q[\mathbf{R}_\ell]^\intercal \mathbf{X}_j \boldsymbol{\beta}_\ell^\intercal + \boldsymbol{\Sigma}^{-1} \boldsymbol{\beta}_\ell \mathbf{X}_j^\intercal \mathbf{X}_j \boldsymbol{\beta}_\ell^\intercal\right] + \sum_{j=1}^{p} \boldsymbol{\gamma}_{\ell,j} \log \boldsymbol{\pi}_j - \frac{1}{2} \boldsymbol{\beta}_\ell^\intercal \mathbf{C}_\ell^{-1} \boldsymbol{\beta}_\ell + O(1) \\
&= -\frac{1}{2} \sum_{j=1}^{p} \boldsymbol{\gamma}_{\ell,j} \left[\text{tr}\left[-2\boldsymbol{\Sigma}^{-1} \mathbb{E}_Q[\mathbf{R}_\ell]^\intercal \mathbf{X}_j \boldsymbol{\beta}_\ell^\intercal\right] + \text{tr}\left[\boldsymbol{\Sigma}^{-1} \boldsymbol{\beta}_\ell \mathbf{X}_j^\intercal \mathbf{X}_j \boldsymbol{\beta}_\ell^\intercal\right]\right] + \sum_{j=1}^{p} \boldsymbol{\gamma}_{\ell,j} \log \boldsymbol{\pi}_j - \frac{1}{2} \boldsymbol{\beta}_\ell^\intercal \mathbf{C}_\ell^{-1} \boldsymbol{\beta}_\ell + O(1) \\
&= -\frac{1}{2} \sum_{j=1}^{p} \boldsymbol{\gamma}_{\ell,j} \left[\text{tr}\left[-2\boldsymbol{\Sigma}^{-1} \mathbb{E}_Q[\mathbf{R}_\ell]^\intercal \mathbf{X}_j \boldsymbol{\beta}_\ell^\intercal\right] + \text{tr}\left[\boldsymbol{\beta}_\ell^\intercal \boldsymbol{\Sigma}^{-1} \boldsymbol{\beta}_\ell \mathbf{X}_j^\intercal \mathbf{X}_j\right]\right] + \sum_{j=1}^{p} \boldsymbol{\gamma}_{\ell,j} \log \boldsymbol{\pi}_j - \frac{1}{2} \boldsymbol{\beta}_\ell^\intercal \mathbf{C}_\ell^{-1} \boldsymbol{\beta}_\ell + O(1) \\
&= -\frac{1}{2} \sum_{j=1}^{p} \boldsymbol{\gamma}_{\ell,j} \left[\text{tr}\left[-2\boldsymbol{\Sigma}^{-1} \mathbb{E}_Q[\mathbf{R}_\ell]^\intercal \mathbf{X}_j \boldsymbol{\beta}_\ell^\intercal\right] + \boldsymbol{\beta}_\ell^\intercal \boldsymbol{\Sigma}^{-1} \boldsymbol{\beta}_\ell \mathbf{X}_j^\intercal \mathbf{X}_j\right] + \sum_{j=1}^{p} \boldsymbol{\gamma}_{\ell,j} \log \boldsymbol{\pi}_j - \frac{1}{2} \boldsymbol{\beta}_\ell^\intercal \mathbf{C}_\ell^{-1} \boldsymbol{\beta}_\ell + O(1) \\
&= -\frac{1}{2} \sum_{j=1}^{p} \boldsymbol{\gamma}_{\ell,j} \left[\text{tr}\left[-2\boldsymbol{\Sigma}^{-1} \mathbb{E}_Q[\mathbf{R}_\ell]^\intercal \mathbf{X}_j \boldsymbol{\beta}_\ell^\intercal\right] + \boldsymbol{\beta}_\ell^\intercal \boldsymbol{\Sigma}^{-1} \boldsymbol{\beta}_\ell \mathbf{X}_j^\intercal \mathbf{X}_j + \boldsymbol{\beta}_\ell^\intercal \mathbf{C}_\ell^{-1} \boldsymbol{\beta}_\ell\right] + \sum_{j=1}^{p} \boldsymbol{\gamma}_{\ell,j} \log \boldsymbol{\pi}_j + O(1) \\
&= -\frac{1}{2} \sum_{j=1}^{p} \boldsymbol{\gamma}_{\ell,j} \left[\text{tr}\left[-2\boldsymbol{\Sigma}^{-1} \mathbb{E}_Q[\mathbf{R}_\ell]^\intercal \mathbf{X}_j \boldsymbol{\beta}_\ell^\intercal\right] + \boldsymbol{\beta}_\ell^\intercal \underbrace{(\boldsymbol{\Sigma}^{-1} \mathbf{X}_j^\intercal \mathbf{X}_j + \mathbf{C}_\ell^{-1})}_{\widetilde{\mathbf{C}}_{\ell,j}^{-1}} \boldsymbol{\beta}_\ell\right] + \sum_{j=1}^{p} \boldsymbol{\gamma}_{\ell,j} \log \boldsymbol{\pi}_j + O(1) \\
&= -\frac{1}{2} \sum_{j=1}^{p} \boldsymbol{\gamma}_{\ell,j} \left[-2\boldsymbol{\beta}_\ell^\intercal \widetilde{\mathbf{C}}_{\ell,j}^{-1} \underbrace{\widetilde{\mathbf{C}}_{\ell,j} \boldsymbol{\Sigma}^{-1} \mathbb{E}_Q[\mathbf{R}_\ell]^\intercal \mathbf{X}_j}_{\widetilde{\boldsymbol{\mu}}_{\ell,j}} + \boldsymbol{\beta}_\ell^\intercal \widetilde{\mathbf{C}}_{\ell,j}^{-1} \boldsymbol{\beta}_\ell\right] + \sum_{j=1}^{p} \boldsymbol{\gamma}_{\ell,j} \log \boldsymbol{\pi}_j + O(1) \\
&= -\frac{1}{2} \sum_{j=1}^{p} \boldsymbol{\gamma}_{\ell,j} \left[-2\boldsymbol{\beta}_\ell^\intercal \widetilde{\mathbf{C}}_{\ell,j}^{-1} \widetilde{\boldsymbol{\mu}}_{\ell,j} + \boldsymbol{\beta}_\ell^\intercal \widetilde{\mathbf{C}}_{\ell,j}^{-1} \boldsymbol{\beta}_\ell\right] + \sum_{j=1}^{p} \boldsymbol{\gamma}_{\ell,j} \log \boldsymbol{\pi}_j + O(1) \\
&= -\frac{1}{2} \sum_{j=1}^{p} \boldsymbol{\gamma}_{\ell,j} \left[(\boldsymbol{\beta}_\ell - \widetilde{\boldsymbol{\mu}}_{\ell,j})^\intercal \widetilde{\mathbf{C}}_{\ell,j}^{-1} (\boldsymbol{\beta}_\ell - \widetilde{\boldsymbol{\mu}}_{\ell,j})\right] + \sum_{j=1}^{p} \boldsymbol{\gamma}_{\ell,j} \log \boldsymbol{\pi}_j + O(1) \\
&= \sum_{j=1}^{p} \boldsymbol{\gamma}_{\ell,j} \left[-\frac{1}{2} (\boldsymbol{\beta}_\ell - \widetilde{\boldsymbol{\mu}}_{\ell,j})^\intercal \widetilde{\mathbf{C}}_{\ell,j}^{-1} (\boldsymbol{\beta}_\ell - \widetilde{\boldsymbol{\mu}}_{\ell,j})\right] + \sum_{j=1}^{p} \boldsymbol{\gamma}_{\ell,j} \log \boldsymbol{\pi}_j + O(1)
\end{aligned}$$

Define $\widetilde{\mathbf{C}}_{\ell,j}^{-1} = \boldsymbol{\Sigma}^{-1}\mathbf{X}_j^\intercal \mathbf{X}_j + \mathbf{C}_\ell^{-1}$ and $\widetilde{\boldsymbol{\mu}}_{\ell,j} = \widetilde{\mathbf{C}}_{\ell,j}\boldsymbol{\Sigma}^{-1}\mathbf{R}_\ell^\intercal \mathbf{X}_j$

$$Q(\boldsymbol{\gamma}_\ell, \boldsymbol{\beta}_\ell) = \text{Multi}(\boldsymbol{\gamma}_\ell \mid 1, \boldsymbol{\alpha}_\ell) \prod_{j=1}^{p} \left[ \mathcal{N}(\boldsymbol{\beta}_\ell \mid \widetilde{\boldsymbol{\mu}}_{\ell,j}, \widetilde{\mathbf{C}}_{\ell,j}) \right]^{\boldsymbol{\gamma}_{\ell,j}}$$

$$Q(\boldsymbol{\beta}_\ell \mid \boldsymbol{\gamma}_{\ell,j} = 1) = \mathcal{N}(\boldsymbol{\beta}_\ell \mid \widetilde{\boldsymbol{\mu}}_{\ell,j}, \widetilde{\mathbf{C}}_{\ell,j})$$

$$Q(\boldsymbol{\beta}_\ell) = \sum_{j=1}^{p} Q(\boldsymbol{\beta}_\ell \mid \boldsymbol{\gamma}_{\ell,j} = 1) \cdot Q(\boldsymbol{\gamma}_{\ell,j} = 1)$$

Next, we infer $Q(\boldsymbol{\gamma}_{\ell,j} = 1)$ - the posterior probability of being causal:

$$\log Q(\boldsymbol{\gamma}_{\ell,j} = 1) = ... = \log \boldsymbol{\pi}_j - \log \mathcal{N}(0 \mid \widetilde{\boldsymbol{\mu}}_{\ell,j}, \widetilde{\mathbf{C}}_{\ell,j}) + O(1)$$

$$Q(\boldsymbol{\gamma}_\ell) = \text{Multi}(\boldsymbol{\gamma}_\ell \mid 1, \alpha_l), \text{where} \alpha_{l,j} := \text{softmax}(\log \boldsymbol{\pi}_j - \log \mathcal{N}(\widetilde{\boldsymbol{\mu}}_{\ell,j} \mid \mathbf{0}, \widetilde{\mathbf{C}}_{\ell,j}))$$

Putting this all together we have,

$$Q(\mathbf{B}) = \prod_{\ell=1}^{L} Q(\boldsymbol{\gamma}_\ell, \boldsymbol{\beta}_\ell) = \prod_{\ell=1}^{L} \left[ \text{Multi}(\boldsymbol{\gamma}_\ell \mid 1, \boldsymbol{\alpha}_\ell) \prod_{j=1}^{p} \left[ \mathcal{N}(\boldsymbol{\beta}_\ell \mid \widetilde{\boldsymbol{\mu}}_{\ell,j}, \widetilde{\mathbf{C}}_{\ell,j}) \right]^{\boldsymbol{\gamma}_{\ell,j}} \right]$$

#### 2.2 ELBO

##### 2.2.1 Derive ELBO

To compute the maximum likelihood estimate of the variance term $\boldsymbol{\Sigma}$ and $\mathbf{C}_1, ..., \mathbf{C}_L$ and determine the likelihood of the data under MultiCell SuSiE, we write out the Evidence Lower Bound (ELBO). Let $\mathbf{C} = \mathbf{C}_1, \ldots, \mathbf{C}_L$

$$
\begin{aligned}
\mathsf{ELBO}(\boldsymbol{\Sigma}, \mathbf{C}_1, \ldots, \mathbf{C}_L) &= \mathbb{E}_Q \left[ \log \mathcal{L}(\boldsymbol{\Theta} \mid \text{Data}) \right] - \mathbb{E}_Q [\log Q(\mathbf{B})] \\
&= \mathbb{E}_Q \left[ \log \mathcal{MN}_{n,k}(\mathbf{Y} \mid \mathbf{XB}, \mathbf{I}_n, \boldsymbol{\Sigma}) + \log \Pr(\mathbf{B} \mid \mathbf{C}, \boldsymbol{\pi}) \right] - \mathbb{E}_Q [\log Q(\mathbf{B})] \\
&= \mathbb{E}_Q \left[ \log \mathcal{MN}_{n,k}(\mathbf{Y} \mid \mathbf{XB}, \mathbf{I}_n, \boldsymbol{\Sigma}) + \sum_{\ell=1}^{L} \log \Pr(\boldsymbol{\gamma}_\ell, \boldsymbol{\beta}_\ell \mid \mathbf{C}_\ell, \boldsymbol{\pi}) \right] - \mathbb{E}_Q \left[ \sum_{\ell=1}^{L} \log Q(\boldsymbol{\gamma}_\ell, \boldsymbol{\beta}_\ell) \right] \\
&= \mathbb{E}_Q \left[ \log \mathcal{MN}_{n,k}(\mathbf{Y} \mid \mathbf{XB}, \mathbf{I}_n, \boldsymbol{\Sigma}) \right] + \sum_{\ell=1}^{L} \mathbb{E}_Q \left[ \log \Pr(\boldsymbol{\gamma}_\ell, \boldsymbol{\beta}_\ell \mid \mathbf{C}_\ell, \boldsymbol{\pi}) \right] - \sum_{\ell=1}^{L} \mathbb{E}_Q \left[ \log Q(\boldsymbol{\gamma}_\ell, \boldsymbol{\beta}_\ell) \right] \\
&= \mathbb{E}_Q \left[ \log \mathcal{MN}_{n,k}(\mathbf{Y} \mid \mathbf{XB}, \mathbf{I}_n, \boldsymbol{\Sigma}) \right] - \sum_{\ell=1}^{L} \mathbb{E}_Q \left[ \log \frac{Q(\boldsymbol{\gamma}_\ell, \boldsymbol{\beta}_\ell)}{\Pr(\boldsymbol{\gamma}_\ell, \boldsymbol{\beta}_\ell \mid \mathbf{C}_\ell, \boldsymbol{\pi})} \right] \\
&= \mathbb{E}_Q \left[ \log \mathcal{MN}_{n,k}(\mathbf{Y} \mid \mathbf{XB}, \mathbf{I}_n, \boldsymbol{\Sigma}) \right] - \sum_{\ell=1}^{L} D_{\mathsf{KL}}(Q(\boldsymbol{\gamma}_\ell, \boldsymbol{\beta}_\ell) || \Pr(\boldsymbol{\gamma}_\ell, \boldsymbol{\beta}_\ell))
\end{aligned}
$$

We can expand the first term:

$$
\begin{aligned}
\mathbb{E}_Q \left[ \log \mathcal{MN}_{n,k}(\mathbf{Y} \mid \mathbf{XB}, \mathbf{I}_n, \boldsymbol{\Sigma}) \right] &= -\frac{1}{2} \mathbb{E}_Q \left[ \text{tr}\left( \boldsymbol{\Sigma}^{-1} (\mathbf{Y} - \mathbf{XB})^\intercal (\mathbf{Y} - \mathbf{XB}) \right) - \frac{k}{2} \log(2\pi) - \frac{n}{2} \log |\boldsymbol{\Sigma}| \right] \\
&= -\frac{1}{2} \left[ \text{tr}(\boldsymbol{\Sigma}^{-1} \mathbf{Y}^\intercal \mathbf{Y}) - 2\text{tr}(\boldsymbol{\Sigma}^{-1} \mathbf{Y}^\intercal \mathbf{X} \mathbb{E}_Q[\mathbf{B}]) - \text{tr}(\boldsymbol{\Sigma}^{-1} \mathbb{E}_Q[\mathbf{B}) \mathbf{X}^\intercal \mathbf{Y}] + \text{tr}(\boldsymbol{\Sigma}^{-1} \mathbb{E}_Q[\mathbf{B}^\intercal \mathbf{X}^\intercal \mathbf{XB}]) \right] - \frac{k}{2} \log(2\pi) - \frac{n}{2} \log |\boldsymbol{\Sigma}| \\
&= -\frac{1}{2} \left[ \text{tr}(\boldsymbol{\Sigma}^{-1} \mathbf{Y}^\intercal \mathbf{Y}) - 2 \underbrace{\text{tr}(\boldsymbol{\Sigma}^{-1} \mathbf{Y}^\intercal \mathbf{X} \mathbb{E}_Q[\mathbf{B}])}_{(*)} + \underbrace{\text{tr}(\boldsymbol{\Sigma}^{-1} \mathbb{E}_Q[\mathbf{B}^\intercal \mathbf{X}^\intercal \mathbf{XB}])}_{(**)} \right] - \frac{k}{2} \log(2\pi) - \frac{n}{2} \log |\boldsymbol{\Sigma}|.
\end{aligned}
$$

Recall that $\sum_{j=1}^{p} \boldsymbol{\gamma}_{\ell,j} = 1$, and $\boldsymbol{\gamma}_\ell^\intercal \boldsymbol{\gamma}_\ell = 1$. We can derive the expectation terms as,

$$
\begin{aligned}
\mathbb{E}_Q[\mathbf{B}] &= \mathbb{E}_Q\left[\sum_{\ell=1}^{L} \boldsymbol{\gamma}_\ell \boldsymbol{\beta}_\ell^\intercal\right] = \sum_{\ell=1}^{L} \mathbb{E}_Q\left[\boldsymbol{\gamma}_\ell \boldsymbol{\beta}_\ell^\intercal\right] \\
&= \sum_{\ell=1}^{L} \sum_{j=1}^{p} \mathbf{e}_j \mathbb{E}_Q[\boldsymbol{\gamma}_{\ell,j} = 1] \mathbb{E}_Q[\boldsymbol{\beta}_\ell^\intercal \mid \boldsymbol{\gamma}_{\ell,j} = 1] \\
&= \sum_{\ell=1}^{L} \text{diag}(\boldsymbol{\alpha}_\ell) \widetilde{\boldsymbol{\mu}}_\ell^\intercal \\
\mathbf{e}_j &:= \text{zero vector with “1” in } j\text{th position} \\
\widetilde{\boldsymbol{\mu}}_\ell &:= \left[\widetilde{\boldsymbol{\mu}}_{\ell,1}, \ldots, \widetilde{\boldsymbol{\mu}}_{\ell,p}\right] \\
\mathbb{E}_Q[\boldsymbol{\beta}_\ell \boldsymbol{\gamma}_\ell^\intercal \boldsymbol{\gamma}_\ell \boldsymbol{\beta}_\ell^\intercal] &= \mathbb{E}_Q[\boldsymbol{\beta}_\ell \boldsymbol{\beta}_\ell^\intercal] = \sum_{j=1}^{p} \boldsymbol{\gamma}_{\ell,j} \mathbb{E}_Q[\boldsymbol{\beta}_\ell \boldsymbol{\beta}_\ell^\intercal] \\
&= \sum_{j=1}^{p} \mathbb{E}_Q\left[\boldsymbol{\gamma}_{\ell,j} (\boldsymbol{\beta}_\ell \boldsymbol{\beta}_\ell^\intercal)\right] \\
&= \sum_{j=1}^{p} \mathbb{E}_Q[\boldsymbol{\gamma}_{\ell,j} = 1] \mathbb{E}_Q[\boldsymbol{\beta}_\ell \boldsymbol{\beta}_\ell^\intercal \mid \boldsymbol{\gamma}_{\ell,j} = 1] \\
&= \sum_{j=1}^{p} \mathbb{E}_Q[\boldsymbol{\gamma}_{\ell,j} = 1] \left(\mathbb{E}_Q[\boldsymbol{\beta}_\ell \mid \boldsymbol{\gamma}_{\ell,j} = 1] \mathbb{E}_Q[\boldsymbol{\beta}_\ell \mid \boldsymbol{\gamma}_{\ell,j} = 1]^\intercal + \mathbb{V}(\boldsymbol{\beta}_\ell \mid \boldsymbol{\gamma}_{\ell,j} = 1)\right) \\
&= \sum_{j=1}^{p} \boldsymbol{\alpha}_{\ell,j} (\widetilde{\boldsymbol{\mu}}_{\ell,j} \widetilde{\boldsymbol{\mu}}_{\ell,j}^\intercal + \widetilde{\mathbf{C}}_{\ell,j}) \\
\mathbb{E}_Q[\mathbf{B}^\intercal \mathbf{X}^\intercal \mathbf{X} \mathbf{B}] &= \mathbb{E}_Q\left[\left(\sum_{\ell=1}^{L} \boldsymbol{\beta}_\ell \boldsymbol{\gamma}_\ell^\intercal\right) \mathbf{X}^\intercal \mathbf{X} \left(\sum_{\ell=1}^{L} \boldsymbol{\gamma}_\ell \boldsymbol{\beta}_\ell^\intercal\right)\right] \\
&= \mathbb{E}_Q\left[\sum_{\ell=1}^{L} \boldsymbol{\beta}_\ell \boldsymbol{\gamma}_\ell^\intercal \mathbf{X}^\intercal \mathbf{X} \boldsymbol{\gamma}_\ell \boldsymbol{\beta}_\ell^\intercal + \sum_{\ell=1}^{L} \sum_{\ell' \neq \ell} \boldsymbol{\beta}_\ell \boldsymbol{\gamma}_\ell^\intercal \mathbf{X}^\intercal \mathbf{X} \boldsymbol{\gamma}_{\ell'} \boldsymbol{\beta}_{\ell'}^\intercal\right] \\
&= \sum_{\ell=1}^{L} \sum_{j=1}^{p} \mathbf{X}_j^\intercal \mathbf{X}_j \boldsymbol{\alpha}_{\ell,j} \mathbb{E}_Q[\boldsymbol{\beta}_\ell \boldsymbol{\beta}_\ell^\intercal \mid \boldsymbol{\gamma}_{\ell,j} = 1] + \sum_{\ell=1}^{L} \sum_{\ell' \neq \ell} \mathbb{E}_Q[\boldsymbol{\beta}_\ell \boldsymbol{\gamma}_\ell^\intercal] \mathbf{X}^\intercal \mathbf{X} \mathbb{E}_Q[\boldsymbol{\gamma}_{\ell'} \boldsymbol{\beta}_{\ell'}^\intercal] \\
&= \sum_{\ell=1}^{L} \sum_{j=1}^{p} \mathbf{X}_j^\intercal \mathbf{X}_j \boldsymbol{\alpha}_{\ell,j} (\widetilde{\boldsymbol{\mu}}_{\ell,j} \widetilde{\boldsymbol{\mu}}_{\ell,j}^\intercal + \widetilde{\mathbf{C}}_{\ell,j}) + \sum_{\ell=1}^{L} \sum_{\ell' \neq \ell} \widetilde{\boldsymbol{\mu}}_\ell \text{diag}(\boldsymbol{\alpha}_\ell) \mathbf{X}^\intercal \mathbf{X} \text{diag}(\boldsymbol{\alpha}_{\ell'}) \widetilde{\boldsymbol{\mu}}_{\ell'}^\intercal \\
&= \sum_{\ell=1}^{L} \sum_{j=1}^{p} \mathbf{X}_j^\intercal \mathbf{X}_j \boldsymbol{\alpha}_{\ell,j} (\widetilde{\boldsymbol{\mu}}_{\ell,j} \widetilde{\boldsymbol{\mu}}_{\ell,j}^\intercal + \widetilde{\mathbf{C}}_{\ell,j}) + \sum_{\ell=1}^{L} \sum_{\ell' \neq \ell} \widetilde{\boldsymbol{\mu}}_\ell \text{diag}(\boldsymbol{\alpha}_\ell) \mathbf{X}^\intercal \mathbf{X} \text{diag}(\boldsymbol{\alpha}_{\ell'}) \widetilde{\boldsymbol{\mu}}_{\ell'}^\intercal \\
&= \sum_{\ell=1}^{L} \mathbb{E}_Q[\boldsymbol{\beta}_\ell \boldsymbol{\gamma}_\ell^\intercal \mathbf{X}^\intercal \mathbf{X} \boldsymbol{\gamma}_\ell \boldsymbol{\beta}_\ell^\intercal] + \mathbb{E}_Q[\mathbf{B}]^\intercal \mathbf{X}^\intercal \mathbf{X} \mathbb{E}_Q[\mathbf{B}]
\end{aligned}
$$

Therefore, expanding $(*)$ and $(**)$ terms, we have

$$
\begin{aligned}
\text{tr}\left(\boldsymbol{\Sigma}^{-1} \mathbf{Y}^\intercal \mathbf{X} \mathbb{E}_Q[\mathbf{B}]\right) &= \text{tr}\left(\boldsymbol{\Sigma}^{-1} \mathbf{Y}^\intercal \mathbf{X} \sum_{\ell=1}^{L} \text{diag}(\boldsymbol{\alpha}_\ell) \widetilde{\boldsymbol{\mu}}_\ell^\intercal\right) \\
\text{tr}\left(\boldsymbol{\Sigma}^{-1} \mathbb{E}_Q[\mathbf{B}^\intercal \mathbf{X}^\intercal \mathbf{X} \mathbf{B}]\right) &= \text{tr}\left(\boldsymbol{\Sigma}^{-1} \left(\sum_{\ell=1}^{L} \mathbb{E}_Q[\boldsymbol{\beta}_\ell \boldsymbol{\gamma}_\ell^\intercal \mathbf{X}^\intercal \mathbf{X} \boldsymbol{\gamma}_\ell \boldsymbol{\beta}_\ell^\intercal] + \mathbb{E}_Q[\mathbf{B}]^\intercal \mathbf{X}^\intercal \mathbf{X} \mathbb{E}_Q[\mathbf{B}]\right)\right)
\end{aligned}
$$

Putting these together, we have

$$
\begin{aligned}
\mathbb{E}_Q \left[ \log \mathcal{MN}_{n,k}(\mathbf{Y} \mid \mathbf{XB}, \mathbf{I}_n, \mathbf{\Sigma}) \right] &= -\frac{1}{2} \left[ \text{tr}(\mathbf{\Sigma}^{-1}\mathbf{Y}^\intercal\mathbf{Y}) - 2\text{tr}(\mathbf{\Sigma}^{-1}\mathbf{Y}^\intercal\mathbf{X}\mathbb{E}_Q[\mathbf{B}]) + \text{tr}(\mathbf{\Sigma}^{-1}\mathbb{E}_Q[\mathbf{B}^\intercal\mathbf{X}^\intercal\mathbf{XB}]) \right] - \frac{k}{2}\log(2\pi) - \frac{n}{2}\log|\mathbf{\Sigma}| \\
&= -\frac{1}{2} \left[ \text{tr}(\mathbf{\Sigma}^{-1}\mathbf{Y}^\intercal\mathbf{Y}) - 2\text{tr}(\mathbf{\Sigma}^{-1}\mathbf{Y}^\intercal\mathbf{X} \sum_{\ell=1}^{L} \text{diag}(\boldsymbol{\alpha}_\ell)\widetilde{\boldsymbol{\mu}}_\ell^\intercal) \right. \\
&\quad + \sum_{\ell=1}^{L} \text{tr}\left( \mathbf{\Sigma}^{-1} \left( \mathbb{E}_Q[\boldsymbol{\beta}_\ell\boldsymbol{\gamma}_\ell^\intercal\mathbf{X}^\intercal\mathbf{X}\boldsymbol{\gamma}_\ell\boldsymbol{\beta}_\ell^\intercal] + \mathbb{E}_Q[\mathbf{B}]^\intercal\mathbf{X}^\intercal\mathbf{X}\mathbb{E}_Q[\mathbf{B}] \right) \right) \\
&\quad - \frac{k}{2}\log(2\pi) - \frac{n}{2}\log|\mathbf{\Sigma}|
\end{aligned}
$$

Next, we can expand the second term:

$$
\begin{aligned}
D_{\mathsf{KL}}(Q(\boldsymbol{\gamma}_\ell, \boldsymbol{\beta}_\ell) || \Pr(\boldsymbol{\gamma}_\ell, \boldsymbol{\beta}_\ell)) &= \mathbb{E}_Q \left[ \log \frac{Q(\boldsymbol{\gamma}_\ell, \boldsymbol{\beta}_\ell)}{\Pr(\boldsymbol{\gamma}_\ell, \boldsymbol{\beta}_\ell \mid \mathbf{C}_\ell, \boldsymbol{\pi})} \right] \\
&= \mathbb{E}_Q \left[ \log \frac{Q(\boldsymbol{\beta}_\ell \mid \boldsymbol{\gamma}_\ell) Q(\boldsymbol{\gamma}_\ell)}{\Pr(\boldsymbol{\beta}_\ell \mid 0, C) \Pr(\boldsymbol{\gamma}_\ell \mid 1, \pi)} \right] \\
&= \sum_{j=1}^{p} Q(\boldsymbol{\gamma}_{\ell,j} = 1) D_{KL} \left[ Q(\beta_{\ell,j} \mid \boldsymbol{\gamma}_{\ell,j}) || \Pr(\beta_{\ell,j} \mid 0, \mathbf{C}_\ell) \right] + D_{KL} \left[ Q(\boldsymbol{\gamma}_\ell) || Pr(\boldsymbol{\gamma}_\ell) \right]
\end{aligned}
$$

#### 2.3 Updating Parameters

##### 2.3.1 Updating prior for residual variance

First, we take the derivative of ELBO with respect to $\mathbf{\Sigma}$:

$$
\begin{aligned}
\frac{\partial ELBO}{\partial \mathbf{\Sigma}} &= \frac{\partial}{\partial \mathbf{\Sigma}} \mathbb{E}_Q \left[ \log \mathcal{MN}_{n,k}(\mathbf{Y} \mid \mathbf{XB}, \mathbf{I}_n, \mathbf{\Sigma}) \right] \\
&= \frac{\partial}{\partial \mathbf{\Sigma}} \left( -\frac{n}{2}\log|\mathbf{\Sigma}| - \frac{1}{2} \left[ \text{tr}(\mathbf{\Sigma}^{-1}\mathbf{Y}^\intercal\mathbf{Y}) - 2\text{tr}(\mathbf{\Sigma}^{-1}\mathbf{Y}^\intercal\mathbf{X}\mathbb{E}_Q[\mathbf{B}]) + \text{tr}(\mathbf{\Sigma}^{-1}\mathbb{E}_Q[\mathbf{B}^\intercal\mathbf{X}^\intercal\mathbf{XB}]) \right] \right)
\end{aligned}
$$

Setting the equation to zero, we can get the estimation of $\mathbf{\Sigma}$:

$$
\begin{aligned}
\mathbf{\Sigma} &= \frac{1}{n} \left[ \text{tr}(\mathbf{Y}^\intercal\mathbf{Y}) - 2\text{tr}(\mathbf{Y}^\intercal\mathbf{X}\mathbb{E}_Q[\mathbf{B}]) + \text{tr}(\mathbb{E}_Q[\mathbf{B}^\intercal\mathbf{X}^\intercal\mathbf{XB}]) \right] \\
&= \frac{1}{n} \left[ \mathbf{Y}^\intercal\mathbf{Y} - 2\mathbf{Y}^\intercal\mathbf{X}\mathbb{E}_Q[\mathbf{B}] + m\mathbb{E}_Q[\mathbf{B}^\intercal\mathbf{X}^\intercal\mathbf{XB}] \right]
\end{aligned}
$$

##### 2.3.2 Updating prior for effect size covariance matrix

$$
\begin{aligned}
\frac{\partial ELBO}{\partial \mathbf{C}_\ell} &= \frac{\partial}{\partial \mathbf{C}_\ell} \mathbb{E}_Q \left[ \log \frac{Q(\boldsymbol{\gamma}_\ell, \boldsymbol{\beta}_\ell)}{\Pr(\boldsymbol{\gamma}_\ell, \boldsymbol{\beta}_\ell \mid \mathbf{C}_\ell, \boldsymbol{\pi})} \right] \\
&= \frac{\partial ELBO}{\partial \mathbf{C}_\ell} \sum_{j=1}^{p} Q(\boldsymbol{\gamma}_{\ell,j} = 1) D_{KL} \left[ Q(\beta_{\ell,j} \mid \boldsymbol{\gamma}_{\ell,j}) || \Pr(\beta_{\ell,j} \mid 0, \mathbf{C}_\ell) \right] + D_{KL} \left[ Q(\boldsymbol{\gamma}_\ell) || Pr(\boldsymbol{\gamma}_\ell) \right] \\
&= \frac{\partial}{\partial \mathbf{C}_\ell} \sum_{j=1}^{p} Q(\boldsymbol{\gamma}_{\ell,j} = 1) D_{KL} \left[ Q(\beta_{\ell,j} \mid \boldsymbol{\gamma}_{\ell,j} || \Pr(\beta_{\ell,j} \mid 0, \mathbf{C}_{\ell,j}) \right] + O(1) \\
&= \frac{\partial}{\partial \mathbf{C}_\ell} \sum_{j=1}^{p} \boldsymbol{\alpha}_{\ell,j} D_{KL} \left[ \mathcal{MN}(\beta_{\ell,j} \mid \boldsymbol{\gamma}_{\ell,j}) || \mathcal{MN}(\beta_{\ell,j} \mid 0, \mathbf{C}_{\ell,j}) \right] \\
&= \frac{1}{2} \frac{\partial}{\partial \mathbf{C}_\ell} \sum_{j=1}^{p} \boldsymbol{\alpha}_{\ell,j} \left( \operatorname{tr}(\mathbf{C}_\ell^{-1} \widetilde{\mathbf{C}}_\ell) - k + (0 - \widetilde{\boldsymbol{\mu}}_{\ell,j})^T \mathbf{C}_\ell^{-1} (0 - \widetilde{\boldsymbol{\mu}}_{\ell,j}) + \ln(\frac{\det(\mathbf{C}_\ell)}{\det(\widetilde{\mathbf{C}}_{\ell,j})}) \right) \\
&= \frac{1}{2} \sum_{j=1}^{p} \boldsymbol{\alpha}_{\ell,j} \left( \mathbf{C}_\ell^{-1} - \mathbf{C}_\ell^{-1} \widetilde{\mathbf{C}}_\ell \mathbf{C}_\ell^{-1} - \mathbf{C}_\ell^{-1} \widetilde{\boldsymbol{\mu}}_\ell \widetilde{\boldsymbol{\mu}}_\ell^T \mathbf{C}_\ell^{-1} \right)
\end{aligned}
$$

Taking the equation to zero, we get: $\mathbf{C}_\ell = \sum_{j=1}^{p} \boldsymbol{\alpha}_{\ell,j} (\widetilde{\mathbf{C}}_{\ell,j} + \widetilde{\boldsymbol{\mu}}_{\ell,j} \widetilde{\boldsymbol{\mu}}_{\ell,j}^T)$

#### 2.4 The CAVI algorithm

**Algorithm 1** Coordinate ascent variational inference (CAVI)

**Input**: A model $\Pr(\textbf{data, variational parameters})$, a genotype matrix $\mathbf{X}$ and a transformed pseudo-bulk gene expression matrix $\mathbf{Y}$
**Require**: Number of single effects L
**Require**: Initialize variational parameters $\boldsymbol{\beta}_\ell, \boldsymbol{\gamma}_\ell$
**Require:** Initialize fixed parameters $\boldsymbol{\Sigma}$
**Require:** Initial setting of $\widetilde{\boldsymbol{\mu}}_\ell$, an estimate of posterior mean of $\boldsymbol{\beta}_\ell$, for $\ell = 1, ...., L$
**Output**: A variational density $Q(\mathbf{B}) = \prod_{\ell=1}^{L} Q(\boldsymbol{\gamma}_\ell, \boldsymbol{\beta}_\ell)$
**Initialize**: Variational factors $Q(\boldsymbol{\gamma}_\ell, \boldsymbol{\beta}_\ell)$
**while** the ELBO has not converged **do**
- $\bar{R} \leftarrow y - \mathbf{X} \sum_{l=1}^{L} \bar{\mathbf{B}_\ell}$
- **for** $\ell \in \{1, \ldots, L\}$ **do**
  - $\bar{R_\ell} \leftarrow \bar{R} + \mathbf{X} \bar{\mathbf{B}_\ell}$
  - **for** $j \in \{1, \ldots, p\}$ **do**
    - Set $\widetilde{\mathbf{C}}_{\ell,j} \leftarrow \boldsymbol{\Sigma}^{-1} \mathbf{X}_j^T \mathbf{X}_j + \mathbf{C}_\ell^{-1}$
    - Set $\widetilde{\boldsymbol{\mu}}_{\ell,j} \leftarrow \widetilde{\mathbf{C}}_{\ell,j} \boldsymbol{\Sigma}^{-1} \bar{R_\ell}^T \mathbf{X}_j$
    - Set $\boldsymbol{\alpha}_{\ell,j} \leftarrow \operatorname{softmax}(\log \boldsymbol{\pi}_j - \log \mathcal{N}(\widetilde{\boldsymbol{\mu}}_{\ell,j} \mid \mathbf{0}, \widetilde{\mathbf{C}}_{\ell,j}))$
  - **end for**
  - $\widetilde{\boldsymbol{\mu}}_\ell = [\widetilde{\boldsymbol{\mu}}_{\ell,1}, \ldots, \widetilde{\boldsymbol{\mu}}_{\ell,p}]$
  - $\mathbf{C}_\ell = \sum_{j=1}^{p} \boldsymbol{\alpha}_{\ell,j} (\widetilde{\mathbf{C}}_{\ell,j} + \widetilde{\boldsymbol{\mu}}_{\ell,j} \widetilde{\boldsymbol{\mu}}_{\ell,j}^T)$
  - $\bar{R} \leftarrow \bar{R_\ell} - \mathbf{X} \bar{\mathbf{B}_\ell}$
- **end for**
- $\boldsymbol{\Sigma} = \frac{1}{n} \left[ \operatorname{tr}(\mathbf{Y}^\intercal \mathbf{Y}) - 2 \operatorname{tr}(\mathbf{Y}^\intercal \mathbf{X} \mathbb{E}_Q[\mathbf{B}]) + \operatorname{tr}(\mathbb{E}_Q[\mathbf{B}^\intercal \mathbf{X}^\intercal \mathbf{X} \mathbf{B}]) \right]$
- Compute ELBO

**end while**
**return** $Q(\mathbf{B})$
